# Cost-Effectiveness of Ibogaine-Assisted Therapy Compared With Methadone and Buprenorphine for Opioid Use Disorder: A US Medicaid Perspective

**DOI:** 10.64898/2026.12.05.26369517

**Authors:** Elliot Marseille, Stefano M. Bertozzi, James G. Kahn

## Abstract

**Objectives:** To estimate the cost-effectiveness of ibogaine-assisted therapy (IAT) compared with methadone and buprenorphine for opioid use disorder from a US Medicaid perspective, and the value of further research.

**Methods:** Three-arm, six-state Markov cohort model of adults starting treatment at age 40. Abstinence after IAT follows a relapse curve set so that 29.5% of all who start IAT remain abstinent at 12 months, pooled from the two observational series with 12-month follow-up; a durability input governs abstinence beyond 12 months. The ibogaine price was assumed to be $5,000 per course. Outcomes were net monetary benefit (NMB) at $100,000 per quality-adjusted life-year (QALY) at 12 months, 5 and 20 years, and the expected value of perfect and sample information.

**Results:** At 12 months IAT cost $12,302 more than methadone for 0.0217 fewer QALYs and was not cost-effective at any price, including zero. At 5 years methadone remained preferred, by $6,108. If abstinence continues to decline along the fitted curve, IAT overtakes methadone at 7.1 years and exceeds its NMB by $32,815 at 20 years; if abstinence ended at 12 months, methadone would be preferred at every horizon. IAT and methadone tie at 5 years if 33.4% of all who start IAT remain abstinent at 12 months, and at 20 years if 20.7% do. Per-person EVPI was $3,959 (5 years) and $5,245 (20 years), of which abstinence at 12 months accounted for 45% and 31%, respectively. Extending follow-up of a 200-person study from 12 to 24 months raised its value from $1,139 to $1,597 per future patient for a 20-year decision.

**Conclusions:** IAT is not cost-effective for Medicaid at 12 months or 5 years and becomes so at longer horizons only if abstinence persists well beyond 12 months. Trials should measure continuous abstinence among all who start treatment and follow participants beyond the endpoint that licensure requires.

**Highlights:** No analysis has compared ibogaine-assisted therapy (IAT) head to head with methadone or buprenorphine, and evidence on abstinence after IAT extends only to 12 months, from small observational series.

At 12 months and 5 years IAT costs more than methadone for similar QALYs and is not cost-effective at any price, including zero. It overtakes methadone only after about 7 years, and only if abstinence continues beyond the 12 months observed.

Medicaid cannot yet justify covering IAT on cost-effectiveness grounds. The most valuable evidence is sustained abstinence among all who start treatment, so trials should keep following participants beyond the endpoint that licensure requires.

## Introduction

Opioid use disorder (OUD) remains among the most consequential problems in US health policy. Opioid-involved overdose caused 54,045 deaths in 2024, down from 79,358 in 2023,^1^ and an estimated 4.8 million people met criteria for OUD in 2024, of whom 17.0% received any medication for it.^2^ Opioid substitution therapy (OST) with methadone or buprenorphine is the standard of care and reduces mortality.^3,4^ It is, however, a maintenance therapy whose benefit depends on continued engagement. In a cohort of 15,724 people starting OST in Ontario, median time to discontinuation was 263 days for methadone and 114 days for buprenorphine, and after 3 years only 23% and 19% remained in their first episode.^5^ A payer that covers maintenance therapy thus faces a recurring cost that delivers benefit only while it continues to be paid.

Ibogaine, an alkaloid from *Tabernanthe iboga*, offers a different profile: a single administration whose benefit, if durable, accrues without a recurring cost.^6^ Observational series from unregulated clinics report resolution of acute withdrawal in roughly 80% of patients,^7–9^ but ibogaine can cause QT prolongation and fatal arrhythmia, so cardiac monitoring is a major cost in any regulated program.^10,11^ Coverage is now a practical question. Texas has committed $50 million to FDA-directed ibogaine trials, which the state now plans to run itself,^12–14^ a federal executive order directs at least $50 million to state programs advancing psychedelic drugs, including ibogaine,^15^ and the National Institute on Drug Abuse has funded a trial.^16^ Medicaid is the primary coverage for nearly 40% of people aged 12 to 64 years with OUD,^17^ so state Medicaid agencies will make many of the coverage decisions.

One economic evaluation of ibogaine for OUD has been published, a Tennessee model in which adding a limited-access ibogaine pathway to existing care was dominant over 10 years.^18^ No published analysis compares ibogaine-assisted therapy (IAT) head to head with OST, there are no randomized trials, no estimate exists of what a monitored US treatment episode would cost,^19^ and the parameter that matters most, how long abstinence lasts after a single administration, is the least well observed. Licensure and coverage require different information. A registration trial must show safety and efficacy at its primary endpoint, usually within 12 months; a payer weighing a treatment whose cost falls at the outset and whose benefit accrues over years must know how long that benefit lasts. This analysis addresses the second question. Under such uncertainty the useful questions are not only “What is the incremental cost-effectiveness ratio?” but also “How good would this have to be?”, “What is it worth finding out?” and “What should the study measure?” To inform Medicaid coverage decisions, we estimated the cost-effectiveness of IAT compared with methadone and buprenorphine, examined how the result depends on the analytic horizon and on the durability of abstinence, and estimated the value of further research.

## Methods

### Overview

We developed a three-arm, six-state Markov cohort model in Microsoft Excel, reported following CHEERS 2022 and ISPOR-SMDM guidance.^20–22^ We estimated costs, quality-adjusted life-years (QALYs), net monetary benefit (NMB) and clinical outcomes, examined uncertainty and estimated the value of further information. An analysis plan (version 5, 8 July 2026) was written before the model was built but was not registered; it is available from the authors on request, and deviations from it are listed in Appendix A.3. Every departure whose effect could be quantified moved the results toward the OST arms or had mixed effects.

### Perspective, Population and Comparators

The base case takes a US Medicaid perspective and counts direct medical costs. A closed cohort enters at age 40, out of treatment and using illicit opioids; 40 is the midpoint of the age band in which Medicaid beneficiaries most often use medication for OUD.^17^ IAT comprises screening, a single supervised administration under continuous cardiac monitoring (2.5 monitored days on average) and post-discharge counseling for completers. The probability of a treatment-related death during the monitored episode is 0.0005 (range, 0-0.003), between no deaths in 191 patients at one clinic^7^ and 6 deaths within 72 hours in 10,382 treatments at 11 clinics,^23^ with an upper bound informed by the fatality series of Alper et al^10^ (19 deaths, no denominator); OST induction carries 0.0008.^3^ A care-requiring adverse event, in 2% of IAT episodes, is one needing treatment beyond routine monitoring; QT prolongation without clinical consequence is part of the monitored stay and is not counted as an event. The 2.5 monitored days cover the period of greatest QT prolongation, which follows the slow elimination of noribogaine over the first days;^11^ later events are not modeled. Methadone is delivered through opioid treatment programs and buprenorphine in office-based care; induction is the initial dose-finding and stabilization phase of either. We excluded extended-release naltrexone, which requires complete withdrawal before induction^24^ and is the least used of the three medications in Medicaid.^17^ The cohort is homogeneous. We did not characterize heterogeneity, because no source reports outcomes after IAT by subgroup and entry age is a structural setting rather than a varied parameter, and we did not assess distributional effects across groups.

### Model Structure

The six states are S1, a transient acute state; S2, opioid-free and off treatment; S3, on OST without illicit opioid use; S4, on OST while using illicit opioids; S5, out of treatment and using; and S6, dead (Figure 1). Cycles are weekly through week 8 and monthly to age 85 after a 4.7-day realignment cycle (547 cycles). Costs, QALYs and person-years that accrue continuously were calculated using the trapezoidal rule, that is, from the average of state occupancy at the start and end of each cycle, a form of half-cycle correction suited to cycles of unequal length.^25^ Costs of discrete events are counted in full in the cycle in which they occur.

**Figure 1.**
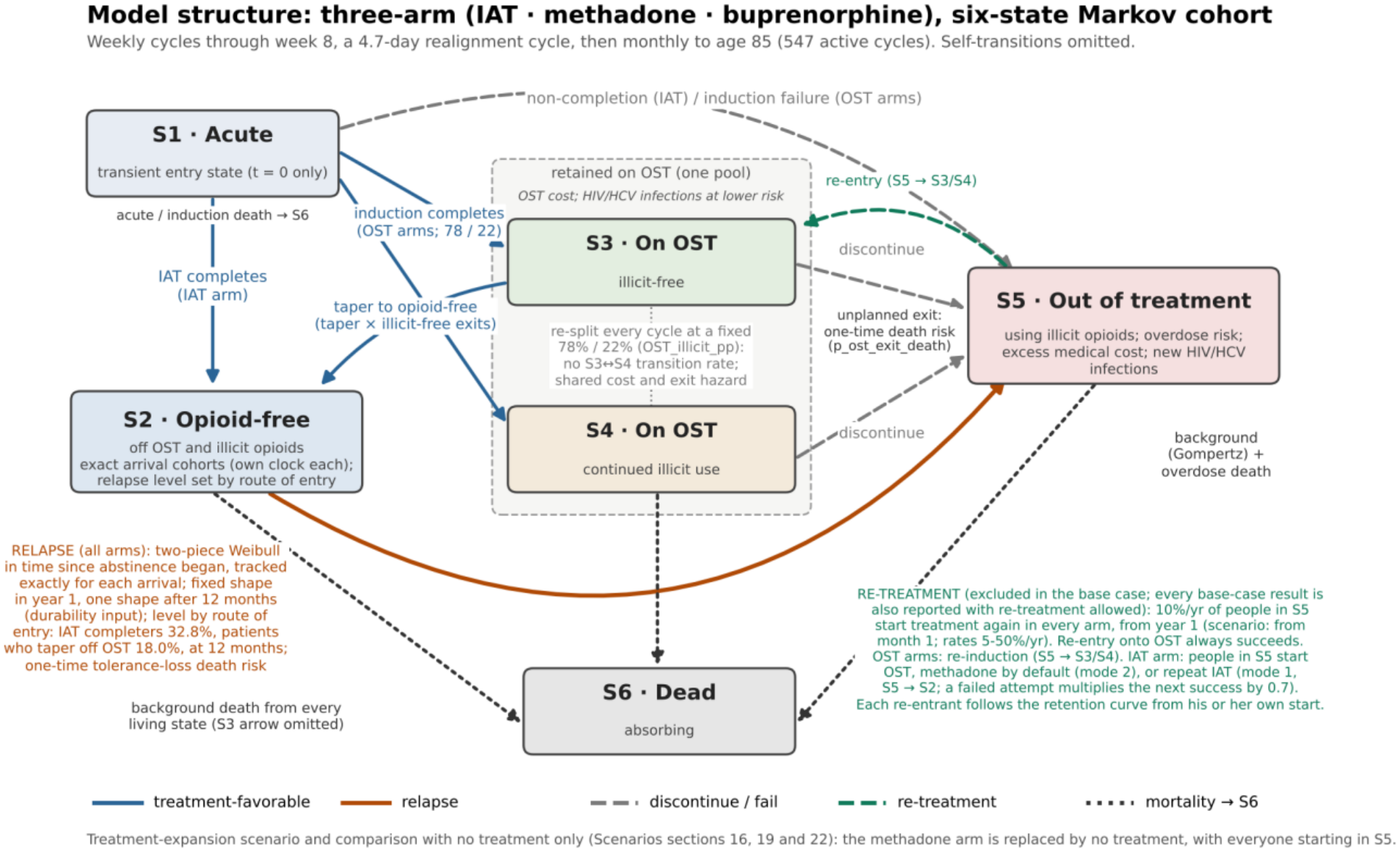
Model structure. S3 and S4 form one retained pool that is divided every cycle in a fixed 78:22 ratio; there is no S3-to-S4 transition rate, and the two states share treatment cost and exit risk. Relapse from S2 follows a two-piece Weibull curve evaluated by time since abstinence began, tracked exactly for each group of entrants, with a fixed shape within the first year, one shape after 12 months in every arm (set by the durability input) and a level set by the route of entry (32.8% of IAT completers and 18.0% of patients who taper off OST abstinent at 12 months). One-time excess risks of death apply to unplanned exits from OST and to relapse from abstinence. Re-treatment (dashed green) is excluded in the base case; when it is allowed, IAT patients who relapse may start methadone. IAT indicates ibogaine-assisted therapy.

Three features of the model structure are especially important. First, retention on OST and relapse after abstinence follow Weibull curves. The retention curve is set by its 12-month value and a shape parameter (k = 0.565) fitted to one cohort.^5^ The relapse curve is set by its 12-month value and by durability after 12 months, the share of patients abstinent at 12 months who are still abstinent at 3 years (0.75 in the base case); the shape of the curve after 12 months is derived from these two values, and the shape within the first year (k = 0.2613) is held fixed, so that durability changes nothing before 12 months (Appendix D.3). A constant relapse hazard within the first year (k = 1), which spreads first-year relapses more evenly, is reported as a sensitivity analysis (Appendix D.4). Second, relapse depends on time since abstinence began, and each group of entrants to S2 is tracked on its own clock (Appendix B.3). Patients reach the opioid-free state by two routes: completing IAT, or tapering off methadone or buprenorphine. Both groups relapse according to a curve of the same shape, but at different rates. In the base case, 32.8% of IAT completers and 18.0% of patients who taper off OST remain abstinent at 12 months; these values come from different evidence, but the two groups share the same curve shape after 12 months. Third, the retained pool is divided each cycle between S3 and S4 in a fixed 78:22 ratio from first-year urine tests of patients on methadone,^26^ so the two states differ only in utility. This probably favors IAT slightly, because positivity falls during the first year among patients who stay on methadone, and those who use are more likely to leave. Using the week-52 share (0.19) throughout lowers IAT’s margin by $601 at 5 years and $936 at 20 years (Appendix B.4).

A fraction of illicit-free exits from OST, 0.1479, taper to the opioid-free state. A one-time excess probability of death of 0.004 applies to every unplanned exit from OST^27^ and to every relapse from S2, because both routes out of care involve loss of tolerance;^28,29^ whether the two risks differ, and in which direction, is not established, so they share one value, and scenarios halve and double the value applied to relapse (Appendix B.5). Out-of-treatment overdose and background mortality come from different strata of one meta-analysis^3^ (Appendix B.5). In the base case the model excludes re-treatment: people who relapse after IAT or leave OST do not start treatment again. Every base-case result is also reported with re-treatment allowed, all other inputs unchanged. When re-treatment is allowed, people who leave methadone or buprenorphine may start their own medication again, at 10% a year after the first year, and people who relapse after IAT may start methadone at the same rate, because they have no OST medication to return to; each re-entrant follows the retention curve from his or her own start (Appendix B.6).

Scenarios vary the rate from 5% to 50% a year and start re-entry in the first month rather than after 12 months. Excluding re-treatment estimates the effect of the initial choice of treatment; allowing it values treatment strategies (IAT followed by methadone as needed, against methadone or buprenorphine with restarts). Table 1 lists the key inputs.

**Table 1.** Key model inputs (Medicaid perspective unless stated, 2026 US$)

| **Parameter** | **Base** | **Range** | **Distribution** | **Source or note** |
|---|---|---|---|---|
| **Transition probabilities and survival** |  |  |  |  |
| IAT completion: share of starters who leave the inpatient episode opioid-free | 0.90 | 0.75-0.98 | Beta | Assumption; 11 of 14 needed no morphine at 24 hours<sup>30</sup> |
| Methadone / buprenorphine induction completion | 0.90 / 0.85 | 0.85-0.95 / 0.75-0.92 | Beta | Assumption; at least the 30-day retention of 75.4% / 67.8%;<sup>5</sup> 94% began buprenorphine in a trial<sup>24</sup> |
| Abstinent at 12 months, all who start IAT (completers: 32.8%, derived) | 29.5% | 16.0%-43.0% | Beta | Pooled 13 of 44 from the two series with 12-month follow-up: 23%<sup>8</sup> and 43%<sup>31</sup> (point prevalence) |
| Still abstinent 12 months after tapering off OST | 18.0% | 9.6%-34% | Not sampled | Pooled taper studies;<sup>32</sup> range<sup>32-34</sup> |
| Durability after 12 months: share of patients abstinent at 12 months still abstinent at 3 years (all entrants to S2) | 0.75 | 0.50-0.92 | PERT | Assumption; no published source. Judgment informed by general-population remission studies<sup>35,36</sup> |
| Shape of the relapse curve within the first year (Weibull k) | 0.2613 | 0.171-1.0 | Not sampled | Calibrated; moves relapse timing within year 1 only (1 = constant hazard) |
| Methadone / buprenorphine still in treatment at 12 months (among patients completing induction) | 48.7% / 41.7% | 32.8%-57.4% / 32.8%-50.9% | Beta | Joint fit to one cohort<sup>5</sup> |
| Shape of the retention curve (Weibull k) | 0.565 | 0.366-0.792 | PERT | Joint fit to both arms<sup>5</sup> |
| Taper fraction: illicit-free exits reaching S2 | 0.1479 | 0.05-0.35 | PERT | 11.5% of methadone discontinuers on 10 mg or less at last dispensing<sup>5</sup> divided by 0.78 |
| Illicit use on OST (S4 share of retained pool) | 0.22 | 0.11-0.34 | Beta | First-year fentanyl and heroin positivity, methadone patients<sup>26</sup> |
| Fatal overdose out of treatment, S5 (monthly) | 0.00106 | 0.00038-0.003 | Beta | 12.7 per 1,000 person-years out of methadone treatment<sup>3</sup> |
| Treatment-related death: IAT monitored episode / OST induction (first 4 weeks) | 0.0005 / 0.0008 | 0-0.003 / 0-0.0025 | Beta | 0 of 191<sup>7</sup> and 6 of 10,382 treatments;<sup>23</sup> upper bound a judgment informed by the fatality series<sup>10</sup> / <sup>3</sup> |
| Excess death per unplanned exit from OST / per relapse from S2 | 0.004 / 0.004 | 0.001-0.01 | Beta | <sup>27</sup>; relapse value set equal<sup>28,29</sup> |
| Re-treatment from S5 when allowed (annual; from 12 months, scenario from 1 month) | 0.10 | 0.05-0.50 | Not sampled | Assumption |
| **Utilities (standard gamble, expanded descriptors<sup>37</sup>)** |  |  |  |  |
| S2 / S3 / S4 / S5 | 0.807 / 0.760 / 0.635 / 0.512 | 0.78-0.834 / 0.73-0.80 / 0.55-0.72 / 0.475-0.549 | Beta | S4 interpolated between stabilized treatment and active injection |
| Acute withdrawal disutility, 1 week: methadone / buprenorphine / IAT | 0.05 / 0.10 / 0.15 | 0.02-0.10 / 0.05-0.15 / 0.05-0.25 | PERT | Assumption informed by utility per point of withdrawal severity<sup>38</sup> and the clinical course of each induction; IAT includes the 12- to 36-hour session;<sup>6</sup> no direct measurement |
| **Costs (2026 US\$)** |  |  |  |  |
| Completed IAT episode (core \$13,020 + counseling \$2,100) | 15,120 | Appendix F | PERT (components) | Ibogaine \$5,000 (next row); workup \$520; 2.5 monitored days at \$2,564; physician \$850; adverse event care 2% at \$12,010 |
| Ibogaine drug price per treatment course | 5,000 | 1,000-18,000 | Not sampled | Assumption; scenarios at \$1,000, \$10,000 and \$18,000, tie prices in Results<sup>39,40</sup> |
| Methadone (program bundle \$152/week) / buprenorphine, per year retained | 7,904 / 4,100 | \$135-\$277/week / 2,900-6,000 | PERT | State fee schedule;<sup>41</sup> CMS bundle (high);<sup>42</sup> acquisition cost<sup>43</sup> plus Medicaid services (Appendix F.3) |
| Excess medical cost out of treatment and using (S5), per person-year | 10,000 | 3,000-20,000 | PERT | Medicaid burden studies<sup>44,45</sup> net of care counted separately; cross-check<sup>46</sup> |
| Background medical cost, all living states, per person-year | 7,500 | 4,000-12,000 | PERT | Medicaid per-enrollee spending); future unrelated costs per the Second Panel<sup>47</sup> |
| New HIV and hepatitis C infections, per person-year out of treatment / on OST | 627 / 308 | Appendix F.5 | Seven inputs sampled | Injection share,<sup>48</sup> incidence,<sup>49-52</sup> lifetime cost,<sup>53</sup> risk ratios on OST<sup>54,55</sup> |
| Relapse episode / nonfatal overdose / fatal overdose / IAT treatment-related death | 1,514 / 5,080 / 6,650 / 12,000 | Appendix F.6 | PERT | <sup>56</sup>; derived from<sup>57</sup>; <sup>58,59</sup>; assumption |
| **Modified societal perspective (not sampled)** |  |  |  |  |
| Crime, out of treatment and using, per day | 177 | 119-216 | Not sampled | Criminal legal costs and victims' tangible losses<sup>60</sup> |
| Employment probability: S2-S3 / S4 / S5 | 0.44 / 0.35 / 0.32 | 0.40-0.48 / 0.25-0.40 / 0.26-0.36 | Not sampled | Medicaid enrollees with OUD<sup>61</sup> |
| Annual earnings | 30,000 | 22,000-41,000 | Not sampled | <sup>61</sup> |
| **Conventions** |  |  |  |  |
| Willingness to pay (\$/QALY); discount rate (from model entry; 12-month results undiscounted) | 100,000; 3% | 50,000-150,000; 0%-5% | Fixed | Health opportunity cost and ICER benchmarks;<sup>62,63</sup> Second Panel<sup>47,64</sup> |
| Start age; background mortality at 40; Gompertz slope | 40; 0.004/y; 0.085 | 30-50; 0.003-0.024; 0.06-0.11 | Fixed; not sampled; not sampled | <sup>17</sup>; nonoverdose buprenorphine stratum, by subtraction;<sup>3</sup> US life tables<sup>65</sup> |

Beta and PERT parameters are sampled in the probabilistic analysis and varied in the one-way analysis. Not sampled: held at the base value in the probabilistic analysis but varied in one-way, threshold and scenario analyses. The 12-month values of the relapse and retention curves are set through weekly values compounded over 52 weeks; the weekly values are in Appendix C. The shape of the relapse curve after 12 months is derived in every draw from the 12-month level and the durability input, and the shape within the first year is held fixed. Induction completion is linked to the retention curves in every draw. Abstinence among IAT completers is abstinence among all who start divided by completion, in every draw. CMS indicates Centers for Medicare & Medicaid Services; IAT, ibogaine-assisted therapy; QALY, quality-adjusted life-year.

### Retention, Tapering and Abstinence After IAT

Because contrasts drawn from different studies can reflect the sources rather than the treatments (Appendix D.1), we took all utilities from one elicitation method and fitted both OST arms to one Ontario cohort.^5^ After removing the early dropouts that the model counts as induction failures (assumed 10% and 15%), one Weibull shape and two 12-month values were fitted jointly: 48.7% (methadone) and 41.7% (buprenorphine) of patients completing induction remain in treatment at 12 months (Appendix D.2).

Published estimates of the fraction who taper to abstinence differ about fivefold because they count different things as a successful taper (5.1% to 26.8%).^66,67^ We used the 11.5% of methadone discontinuers in the retention cohort who were on 10 mg or less at last dispensing,^5^ which equals 0.1479 of illicit-free exits. This is an upper estimate because a low final dose does not establish sustained abstinence. Patients who taper off OST then relapse along a curve of the same shape as IAT completers, set so that 18.0% remain abstinent at 12 months.^32^ This pooled outcome of buprenorphine taper studies was measured 4 weeks to 6 months after the taper and includes naltrexone-supported abstinence, so using it at 12 months is unfavorable to IAT (range, 9.6%-34%).^32–34^

The efficacy input is continuous abstinence 12 months after starting IAT among all patients who start it. The base-case value is the pooled value of the two observational series reporting 12-month outcomes among all who started, with those not reached counted as using, 29.5% (13 of 44; 23%^8^ and 43%;^31^ 95% CI, 18.2%-44.2%). Both series measure point prevalence at 12 months, which exceeds the continuous abstinence the model represents, so even the pooled value probably overstates the comparable quantity, in IAT’s favor. The analysis plan’s value, 36.5% (Appendix A.3), is reported as a scenario. We entered abstinence among all who start rather than its two factors, completion and abstinence among completers, because the series report only the product. No study reports how many patients complete IAT; the 80% often cited measures recalled relief of withdrawal.^9^ We assumed that 90% leave the inpatient episode opioid-free (range, 75%-98%), close to the 11 of 14 methadone-maintained patients who needed no morphine in the first 24 hours in one prospective study.^30^

Abstinence among completers, 32.8% (0.295 ÷ 0.90), follows. Because abstinence among all who start is held fixed, assuming higher completion lowers abstinence among completers, and with it abstinence after the first year, and makes more patients pay for the full episode (Appendix D.5).

Beyond 12 months there is no ibogaine evidence. Durability after 12 months, the share of patients abstinent at 12 months who are still abstinent at 3 years, is 0.75 in the base case (range, 0.50-0.92): about a quarter of patients abstinent at 12 months relapse over the following two years. This target is a judgment informed by general-population studies of remission from alcohol and drug use disorders,^35,36^ which report recurrence over three years ranging from under 10% among abstinent remitters to about half among those still using at low levels; no study measures this quantity among people with OUD who have stopped opioids without OST. The relapse curve after 12 months is set so that it passes through this value whatever the 12-month level, so in the probabilistic analysis the uncertainty propagated is uncertainty in this clinical quantity rather than in a curve parameter. Sampling the shape of the whole curve would take its upper bound from a methadone-maintained cohort^68,69^ and imply faster relapse than any value we consider plausible (Appendix D.4).

### Outcomes and Horizons

The clinical outcome is the proportion of the cohort free of illicit opioids at 12 months (S2 + S3); opioid-free person-years are reported at every horizon. QALYs use standard gamble utilities, elicited from a US population sample,^37^ with acute withdrawal and adverse event disutilities (Table 1). We report NMB at a willingness to pay of $100,000 per QALY, close to the US health opportunity cost estimated by Vanness et al ($104,000)^62^ and the lower of the Institute for Clinical and Economic Review’s two benchmarks ($100,000 and $150,000),^63^ and also at $50,000 and $150,000. The Medicaid perspective sets which costs are counted; no Medicaid-specific value of health has been estimated, so we used the national one. We also report the efficient frontier and undiscounted clinical outcomes per 1,000 people starting each treatment.

We report results at 12 months, undiscounted, and at 5 and 20 years, discounted at 3% a year from model entry.^64^ We also report the horizon at which IAT overtakes each comparator, and designate no horizon as primary, because the result depends on it. We report results to 20 years; lifetime results are in Appendix G.9. We do not emphasize them because evidence on abstinence after IAT extends only to 12 months and on OST retention to about 3 years. We also de-emphasize the 20-year and especially the lifetime results, because the model holds today’s treatments fixed for the cohort’s remaining life. Over many years, new treatments are likely to be developed and offered to people who relapse, and would likely narrow the differences between arms. The Institute for Clinical and Economic Review used a 5-year horizon for OUD medications for similar reasons.^70^ We present the 20-year results as showing where the trend leads rather than as an estimate. To bound the extrapolation from the other side, a scenario ends abstinence after IAT at 12 months: everyone still abstinent then relapses in the following month.

### Costs

Costs are in 2026 US dollars, adjusted to the personal consumption expenditures price index for health^71,72^ (Appendix F). A completed IAT episode, micro-costed for a regulated US program (Appendix F.2), costs $15,120, including $2,100 for 21 counseling sessions and $5,000 for the ibogaine itself. We assumed that noncompleters incur half of the $13,020 core cost. Methadone costs $7,904 per year retained (a program bundle of $152 a week)^41,42^ and buprenorphine $4,100 (acquisition cost^43^ plus Medicaid services). Hospital costs of monitored days, adverse events and acute care at relapse are mean hospital costs from the 2023 National Inpatient Sample and Nationwide Emergency Department Sample.^56^

No ibogaine product is approved in the United States, so the drug price is an assumption. We used $5,000 per treatment course. This figure lies between a price near manufacturing cost, which a public or nonprofit sponsor might charge (about $1,000), and the prices expected for branded psychedelic medicines: Compass Pathways has told investors that it expects to price psilocybin (COMP360) at $50,000 to $65,000 a year for an average of about three administrations, or roughly $17,000 to $22,000 per administration.^39^ We placed it toward the lower end because Medicaid pays for brand-name drugs net of statutory rebates of at least 23.1% of the average manufacturer price.^40^ The price is held fixed in the probabilistic analysis, because it is a payer’s decision rather than an uncertainty that research can resolve. Because it is uncertain, we report the price of ibogaine at which IAT and methadone have equal NMB at each horizon, and we present results at $1,000, $10,000 and $18,000.

Two standing medical costs are charged for each person-year spent in a state rather than for events. The first, $10,000 per person-year out of treatment and using (S5), is the excess Medicaid spending of enrollees with OUD over similar enrollees without it ($10,100-$17,700 a year),^44,45^ net of the care the model counts separately (range, $3,000-$20,000; Appendix F.4). The second, a background medical cost of $7,500 per person-year, covers routine medical care not related to OUD. It applies to every living person in every arm, so that a treatment that keeps people alive longer is also charged for the ordinary care they use during the added years (the Second Panel’s recommendation on future unrelated medical costs).^47^ Time on OST carries no standing excess cost in the base case, as for abstinence, because no US data measure spending in medication-free remission. A scenario charges it $7,000 per person-year, about 70% of the out-of-treatment excess (a published model charges 80%^46^).

New OUD-related HIV and hepatitis C infections are charged their lifetime medical cost at infection: $627 per person-year out of treatment and $308 per person-year on OST^48–55^ (Appendix F.5). Infections are assigned no QALY loss, which is slightly unfavorable to IAT.

### Modified Societal Perspective

A secondary, modified societal perspective adds crime costs out of treatment ($177 a day, including victims’ tangible losses)^60^ and productivity (employment probabilities of 0.44, 0.35 and 0.32 in S2-S3, S4 and S5; earnings of $30,000)^61^. Medical costs borne by other payers or by patients were set to zero, because Medicaid covers nearly all care for enrollees and no estimate exists. Excluding victims’ intangible costs probably understates the societal benefits of treatment. These inputs are tested across their plausible range rather than sampled in probabilistic sensitivity analyses (Appendix J).

### Uncertainty and Value of Information

We varied 58 parameters one at a time and sampled 47 in a probabilistic sensitivity analysis (PSA) of 5,000 draws, each a full recalculation of the workbook in LibreOffice Calc (Appendix G.1). The ranges in Table 1 are the limits from which the sampling distributions are built (Beta distributions with the mean at the base value and a standard deviation of one-quarter of the range; PERT distributions with the mode at the base value), not confidence intervals. All sampled parameters are drawn independently, including the four state utilities, which come from one elicitation, and the two OST retention anchors, which share one fitted shape; Appendix H.9 reports the share of draws in which the utility of abstinence falls below that of OST without illicit use and compares the implied retention curves with the source cohort. We estimated the expected value of perfect information (EVPI) and of partial perfect information (EVPPI) for abstinence at 12 months among all who start IAT (the level of the relapse curve), for durability after 12 months and for both together. EVPPI was estimated from the PSA draws without further model runs, by the sort-and-bin^73^ and regression^74^ estimators of Strong and colleagues; applied to a random variable with no effect on the model, the single-parameter estimator returned at most $27, a measure of its upward bias (Appendix H). Because every value-of-information figure depends on the priors, we repeated the PSA with the prior for the 12-month level centered at 36.5% (the analysis plan’s value) and at 31.5%, and with the level and durability priors at half and at double their width (Appendix H). Each threshold was found by repeatedly halving an interval within which the result changes sign (bisection), recalculating the full model at each step.

Because the inputs are uncertain, the arm with the highest expected net benefit on current evidence may not be the best one. EVPI is the expected cost of that risk: the chance of choosing the wrong arm, weighted by how much net benefit would be lost in that case. It is therefore the most that research could be worth for each patient the decision affects. EVPPI is the part of EVPI that would be removed by knowing particular inputs exactly, with the other inputs still uncertain, and so shows what a study should measure. Neither values an actual study.

Perfect information has no duration, so EVPI cannot indicate how long a study should follow its participants. We therefore estimated the expected value of sample information (EVSI), the value of an actual study of a given size and length,^75^ for a study enrolling 200 people to IAT, following all of them for 1 to 5 years (10% a year lost to follow-up) and recording completion of the inpatient episode and abstinence at each follow-up. The EVSI concerns the parameters such a study measures (the 12-month level, durability after 12 months and completion); a comparative trial, which would also inform utilities and OST retention, is not valued here. A study is worth something only because some of its possible results would lead to a different choice of treatment. Averaged over all the results it could produce, a study does not change the expected net benefit of the arm preferred today, so its value comes from the results that would make another arm preferred, not from the narrowing of uncertainty in itself. In our main reading, the relapse curve beyond 12 months is learned only from relapses after month 12; in the alternative, first-year relapses also inform it (Appendix H.5).

In a treatment-expansion scenario, some IAT recipients are people who would otherwise have remained untreated; for them the comparator is no treatment, in which they may start methadone on their own at the re-treatment rate. We report a blended value per IAT recipient (Appendix G.10). Appendix G.11 reports each arm’s costs, QALYs and incremental cost-effectiveness ratio relative to no treatment.

### Validation

Sixty-six verification checks run on every recalculation (Appendix I). We compared the methadone and buprenorphine arms with two published models.^46,76^ Because those models report gains relative to no treatment, we added a no-treatment arm in which the cohort remains out of treatment. We list the design differences between our model and the published ones and the direction in which each should move our estimates, and judged agreement against a tolerance of plus or minus 20% for QALYs gained.

## Results

### Base Case and the Analytic Horizon

At 12 months, IAT cost $12,302 more than methadone and yielded 0.0217 fewer QALYs, so its NMB was $14,470 lower; it was not cost-effective at any conventional threshold, and remained behind even with the ibogaine free (−$9,719). Methadone dominated IAT on the point estimate, but the QALY difference is small (0.0217 of a year) and uncertain: IAT had fewer 12-month QALYs than methadone in 81.6% of probabilistic draws (Table 2). Methadone cost $89,799 per QALY gained relative to buprenorphine, the least costly arm, so methadone had the highest NMB at $100,000 per QALY (by $188) and buprenorphine at $50,000. The proportion free of illicit opioids at 12 months was 0.294 with IAT, 0.353 with methadone and 0.289 with buprenorphine.

**Table 2.** Costs, outcomes and net monetary benefit by analytic horizon (Medicaid perspective unless stated; re-treatment excluded unless stated)

| **A. Arm (by cost)** | **Total cost** | **Total QALYs** | **NMB at \$100,000/QALY** | **Opioid-free person-years** | **Frontier (ICER, \$/QALY)** |
|---|---|---|---|---|---|
| 12 months (undiscounted). Highest NMB: methadone at \$100,000 and \$150,000/QALY; buprenorphine at \$50,000/QALY |  |  |  |  |  |
| Buprenorphine | \$15,648 | 0.6202 | \$46,374 | 0.401 | Reference |
| Methadone | \$17,302 | 0.6386 | \$46,562 | 0.462 | \$89,799 vs buprenorphine |
| IAT | \$29,605 | 0.6170 | \$32,092 | 0.380 | Dominated by methadone and buprenorphine |
| 5 years. Highest NMB: methadone at every willingness to pay |  |  |  |  |  |
| Buprenorphine | \$76,221 | 2.5712 | \$180,900 | 0.966 | Reference |
| Methadone | \$79,916 | 2.6497 | \$185,053 | 1.220 | \$47,086 vs buprenorphine |
| IAT | \$85,793 | 2.6474 | \$178,945 | 1.200 | Dominated by methadone |
| 20 years. Highest NMB: IAT at every willingness to pay |  |  |  |  |  |
| IAT | \$228,470 | 7.3847 | \$510,002 | 2.573 | Reference; dominates both |
| Buprenorphine | \$229,780 | 6.9527 | \$465,495 | 1.286 | Dominated by IAT |
| Methadone | \$235,123 | 7.1231 | \$477,187 | 1.751 | Dominated by IAT |
| **B. Incremental NMB of IAT at \$100,000/QALY (\$)** | **12 months** | **5 years** | **20 years** |  |  |
| Medicaid, vs methadone | −14,470 | −6,108 | +32,815 |  |  |
| Medicaid, vs buprenorphine | −14,282 | −1,956 | +44,507 |  |  |
| Medicaid, abstinence after IAT ends at 12 months (bound), vs methadone | −14,470 | −40,232 | −64,219 |  |  |
| Medicaid, ibogaine price \$1,000 / \$18,000 per course, vs methadone | −10,669 / −26,820 | −2,308 / −18,458 | +36,615 / +20,464 |  |  |
| Medicaid, re-treatment allowed, vs methadone | −14,470 | −5,644 | +30,776 |  |  |
| Medicaid, re-treatment allowed, vs buprenorphine | −14,282 | −2,154 | +43,619 |  |  |
| Medicaid, re-treatment allowed from the first month, vs methadone | −14,367 | −4,960 | +31,874 |  |  |
| Modified societal, vs methadone | −28,246 | −27,903 | +58,704 |  |  |
| Modified societal, vs buprenorphine | −22,813 | −2,397 | +105,588 |  |  |
| Modified societal, re-treatment allowed, vs methadone | −28,246 | −26,112 | +51,084 |  |  |

Each horizon is a full recalculation at its own setting; 12 months undiscounted, longer horizons discounted at 3% a year from model entry. Costs include the background medical cost common to all arms and, for IAT, the ibogaine price of \$5,000 per course. Opioid-free person-years: discounted time in S2 + S3 over the horizon. Sequential ICERs are against the next non-dominated arm. Lifetime results are in Appendix G.9. ICER indicates incremental cost-effectiveness ratio; IAT, ibogaine-assisted therapy; NMB, net monetary benefit; QALY, quality-adjusted life-year.

Longer horizons reversed the ranking, provided abstinence continued to decline along the fitted curve. At 5 years, IAT was $6,108 behind methadone, which cost less and yielded slightly more QALYs, so IAT was dominated; methadone cost $47,086 per QALY gained relative to buprenorphine. At 20 years IAT was the least costly arm and dominated both comparators, with margins of $32,815 over methadone and $44,507 over buprenorphine. At $150,000 per QALY the preferred arm at each horizon was the same as at $100,000 (methadone at 12 months and 5 years, IAT at 20 years); at $50,000 it was buprenorphine at 12 months, methadone at 5 years and IAT at 20 years. Allowing re-treatment changed the 5-year margin over methadone to −$5,644 and reduced the 20-year margin by 6%. In terms of NMB, IAT overtook buprenorphine at 5.5 years and methadone at 7.1 years (Figure 2), and became cost saving relative to methadone at 10.0 years. If abstinence after IAT ended at 12 months, methadone remained preferred at every horizon (−$40,232 at 5 years; −$64,219 at 20 years; Figure 2). The modified societal incremental NMB of IAT over methadone was −$28,246, −$27,903 and $58,704 at 12 months, 5 and 20 years at $100,000 per QALY gained. Crime and lost productivity accrue mainly out of treatment, where IAT patients spend more time early and less later, so the societal perspective deepens IAT’s 12-month and 5-year deficits and widens its 20-year margin (Appendix J).

**Figure 2.**
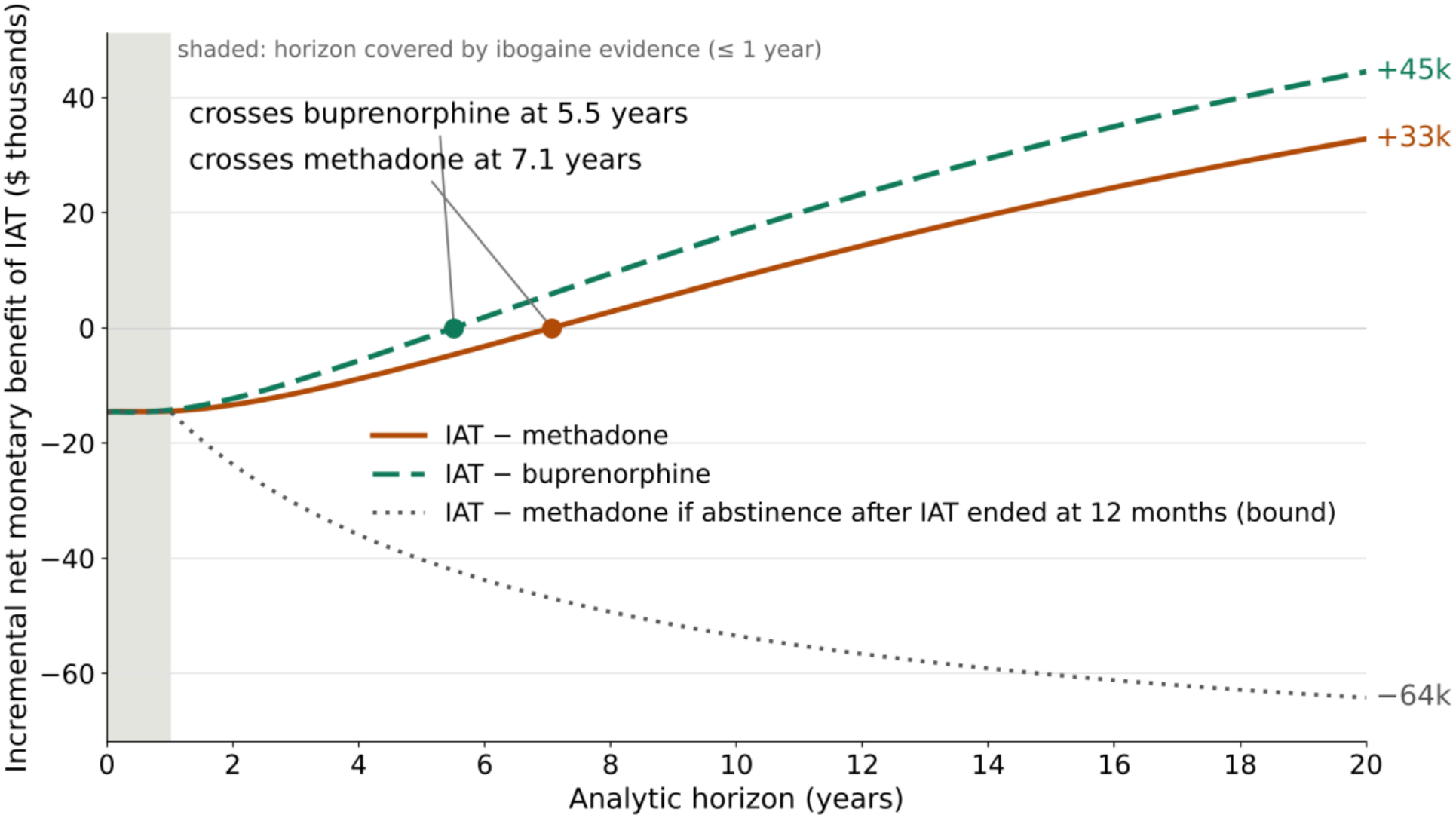
Incremental net monetary benefit of IAT relative to each comparator as a continuous function of the analytic horizon (willingness to pay $100,000 per quality-adjusted life-year, re-treatment excluded). The curve follows the convention of Table 2: undiscounted to 12 months and discounted at 3% a year from model entry beyond, so its points at 12 months, 5 years and 20 years equal the results in Table 2. The shaded band marks the horizon covered by ibogaine evidence. Crossover horizons are read from the curve by linear interpolation. IAT overtakes buprenorphine at 5.5 years and methadone at 7.1 years. The dotted line is the bound in which abstinence after IAT ends at 12 months (everyone still abstinent then relapses), against methadone; it does not cross zero. The curve to age 85 is in Appendix G.9. IAT indicates ibogaine-assisted therapy.

The conclusion at 12 months and 5 years does not depend on the ibogaine price: IAT has lower NMB than methadone at any price, including zero (−$9,719 and −$1,358 with the drug free). At longer horizons it does. IAT and methadone tie at a drug price of $39,541 at 20 years and $61,978 over a lifetime (Appendix G.9). At $1,000 the 20-year margin is $36,615; at $10,000 it is $28,064 and at $18,000, a price in the range expected for branded psychedelic medicines, $20,464. The horizon at which IAT overtakes methadone moves from 5.8 years at $1,000 to 11.3 years at $18,000.

### Clinical Outcomes

Per 1,000 people starting treatment, 294 were free of illicit opioids at 12 months after IAT, 353 after methadone and 289 after buprenorphine (Table 3). IAT had more overdose deaths in the first year (10.1 vs 6.8 with methadone): noncompleters and early relapsers leave care in the first months, so more people were out of treatment and using at 12 months (692 vs 539).

**Table 3.** Clinical outcomes per 1,000 people starting each treatment (re-treatment excluded; undiscounted)

| **Outcome** | **IAT** | **Methadone** | **Buprenorphine** | **IAT minus methadone** |
|---|---|---|---|---|
| **12 months** |  |  |  |  |
| Free of illicit opioids at the end of the period (S2 + S3) | 294 | 353 | 289 | −60 |
| Out of treatment and using (S5) | 692 | 539 | 620 | +153 |
| Deaths, cumulative | 14.7 | 11.7 | 12.9 | +3.0 |
| Overdose deaths, cumulative | 10.1 | 6.8 | 7.9 | +3.3 |
| Medically attended nonfatal overdoses, cumulative | 54 | 35 | 42 | +19 |
| New hepatitis C infections | 14.9 | 16.9 | 17.8 | −2.0 |
| Person-years free of illicit opioids | 380 | 462 | 401 | −82 |
| **5 years** |  |  |  |  |
| Free of illicit opioids at the end of the period (S2 + S3) | 184 | 124 | 83 | +60 |
| Out of treatment and using (S5) | 744 | 775 | 824 | −32 |
| Deaths, cumulative | 72.3 | 68.3 | 72.6 | +4.0 |
| Overdose deaths, cumulative | 47.7 | 43.4 | 47.7 | +4.3 |
| Medically attended nonfatal overdoses, cumulative | 314 | 283 | 313 | +31 |
| New hepatitis C infections | 86.5 | 97.4 | 101.4 | −10.9 |
| Person-years free of illicit opioids | 1,277 | 1,289 | 1,016 | −12 |
| **20 years** |  |  |  |  |
| Free of illicit opioids at the end of the period (S2 + S3) | 90 | 15 | 8 | +75 |
| Out of treatment and using (S5) | 565 | 629 | 631 | −64 |
| Deaths, cumulative | 344.4 | 352.8 | 359.2 | −8.4 |
| Overdose deaths, cumulative | 176.2 | 184.8 | 192.5 | −8.7 |
| Medically attended nonfatal overdoses, cumulative | 1,212 | 1,270 | 1,325 | −58 |
| New hepatitis C infections | 332.2 | 377.4 | 383.6 | −45.1 |
| Person-years free of illicit opioids | 3,199 | 1,996 | 1,440 | +1,203 |

Each column is a separate cohort of 1,000 people, so the three arms are not added together. Overdose deaths include deaths in the 4 weeks after leaving OST or relapsing. Nonfatal overdoses and new infections are those implied by the event rates the model costs. New HIV infections and outcomes at every horizon, including lifetime, are in Appendix G.8. IAT indicates ibogaine-assisted therapy. Differences are calculated from unrounded values, so they may differ by one in the last digit from the difference between the rounded values shown.

Cumulative deaths at 5 years were 72.3 with IAT and 68.3 with methadone. By 20 years IAT averted 8.7 overdose deaths, 45 hepatitis C infections and 0.7 HIV infection per 1,000 relative to methadone, because the IAT cohort accumulated 3.2 opioid-free years per person rather than 2.0.

### Key Drivers of the Results

The longer-horizon results depend most on durability after 12 months. If only half of those abstinent at 12 months are still abstinent at 3 years (0.50, the low end of the range), IAT is behind methadone at every horizon (−$15,562 at 5 years; −$18,256 at 20 years); at 0.92 it is ahead from 5 years ($417; $78,564). IAT and methadone tie at a durability of 0.909 at 5 years and 0.605 at 20 years. The one published Weibull fit for a related outcome, k = 0.797 (Nosyk et al^68^ fitted to the Amsterdam cohort of Termorshuizen et al^69^), implies a durability of about 0.21, below the range we considered, and would leave IAT behind at every horizon; but it does not estimate what the model needs, because Termorshuizen’s curve measures resumed frequent heroin use, mostly among people taking methadone. No published study reports how the risk of relapse changes over time among people with OUD who have stopped opioids without methadone or buprenorphine. Moreover, a relapse risk that falls over time in a cohort need not mean that each person’s risk falls the longer they remain abstinent; the same pattern arises if people at highest risk relapse early, leaving a lower-risk group (Appendix D.4). Relapse timing within the first year, which the 12-month level does not fix, affects the size of the 12-month deficit but not its sign: with a constant relapse hazard within year 1 (k = 1) fewer people relapse in the first weeks, the 12-month deficit narrows from −$14,470 to −$8,252, and the 5-year deficit nearly disappears (−$9), but no first-year shape up to 1 makes IAT preferred at 5 years.

With patient-reported utilities^38^ the 20-year margin fell to $31,554 and the 5-year result changed sign ($2,756); no utility set, and no value of the excess medical cost out of treatment, changed the sign of the 20-year result. The HIV and hepatitis C term added $251 and $869 to the 5-year and 20-year margins. Raising the utility of abstinence from 0.807 to 0.87, the HUI2 population norm at ages 35 to 44 (the EQ-5D norm is 0.89),^77^ changed the margins to $1,112 and $48,270 and moved the crossover with methadone to 4.7 years; no utility of abstinence below 1 makes IAT tie methadone at 12 months.

### Probabilistic Results and the Value of Information

IAT had the highest NMB in 0.0% of draws at 12 months (methadone 45.0%; buprenorphine 55.0%). IAT was preferred in 24.7% of draws at 5 years (mean incremental NMB against methadone −$7,106; 95% uncertainty interval, −$34,321 to $20,868; IAT ahead of methadone in 30.7% of draws) and in 74.9% at 20 years (mean $27,511; −$43,305 to $106,582; ahead in 77.2%). With re-treatment allowed, IAT was preferred in 24.0% of draws at 5 years and 72.7% at 20 years (Appendix G.1).

Per-person EVPI was $636 at 12 months, where the decision is barely in doubt, $3,959 at 5 years and $5,245 at 20 years (Table 4). Abstinence at 12 months among all who start IAT (the level of the relapse curve) accounted for $1,762 (45%) and $1,648 (31%) of EVPI at 5 and 20 years, durability after 12 months for $13 and $615, and the two together for $1,970 (50%) and $2,645 (50%); at 12 months the EVPPI values are of the same order as the estimator’s upward bias (at most $27) and should be read as approximately zero. These are ceilings, since no study yields perfect information. Scaled to 10,000 future patients facing the choice, perfect information on every input is worth $40 million in NMB for the 5-year decision and $52 million for the 20-year decision, and on the 12-month level alone $18 million and $16 million. A 200-person study was worth $1,457 per future patient with 12 months of follow-up and $1,539 with 24 months for a 5-year decision (78% of the value of perfect information on the parameters such a study measures, $1,964), and $1,139 and $1,597 for a 20-year decision (59% of $2,687). Each additional year of follow-up beyond 12 months adds less than the one before: for the 20-year decision the second year adds $458 per future patient, the third $100 and the fourth and fifth together $112. These figures depend on the priors (Appendix H.9): centering the prior for the 12-month level on the analysis plan’s value of 36.5% raised the probability that IAT is preferred at 5 years to 54.8% and EVPI at 5 years to $5,554, while lowering EVPI at 20 years to $2,551; halving the width of the level prior lowered its EVPPI to $398 at 5 years and $6 at 20 years, and doubling the range of the durability prior raised durability’s EVPPI to $4,662 at 20 years. In every run but one the two parameters together were worth more than any other sampled parameter, so the conclusion that a study should measure both held; the exception is the halved level prior, under which methadone retention was worth more.

**Table 4.** Thresholds, principal scenarios and value of information (Medicaid perspective, $100,000/QALY; re-treatment excluded unless stated)

| **Quantity** | **12 months** | **5 years** | **20 years** |
|---|---|---|---|
| **Thresholds: value at which IAT and methadone tie (base case in parentheses)** |  |  |  |
| Abstinence at 12 months among all who start IAT (29.5%); in parentheses, among completers (32.8%) | 68.2% (75.8%), above the observed range | 33.4% (37.1%) | 20.7% (23.0%) |
| Durability after 12 months: share still abstinent at 3 years (0.75) | n/a (12-month results do not depend on durability) | 0.909 | 0.605 |
| Shape of the relapse curve within the first year, k (0.2613) | No value in 0.171-1.0 reverses the result | No value in 0.171-1.0 reverses the result | No value in 0.171-1.0 reverses the result |
| Ibogaine price per course (\$5,000) | None: IAT is behind even with the drug free | None: IAT is behind even with the drug free | \$39,541 |
| IAT completion (0.90), abstinence among all who start held fixed | No value in 0.37-1.00 reverses the result | No value in 0.37-1.00 reverses the result | No value in 0.37-1.00 reverses the result |
| Acute IAT mortality (0.0005) | n/a (IAT behind at every value) | n/a (IAT behind at every value) | 6.2% |
| Taper fraction (0.1479) / abstinence 12 months after tapering (18.0%) | No value reverses the result | No value reverses the result | No taper fraction reverses the result; abstinence after tapering only above 78.6%, far beyond any source |
| Illicit use on OST, S4 share (0.22) | No value in 0.02-0.70 reverses the result | 0.518 | No value in 0.02-0.70 reverses the result |
| Excess medical cost out of treatment (\$10,000) | No value in \$0-\$50,000 reverses the result | No value in \$0-\$50,000 reverses the result | No value in \$0-\$50,000 reverses the result |
| Standing medical cost on OST (\$0) | No value in \$0-\$20,000 reverses the result | \$4,084 | n/a (IAT ahead) |
| **Scenarios: incremental NMB of IAT relative to methadone (\$)** |  |  |  |
| Base case | −14,470 | −6,108 | +32,815 |
| Re-treatment allowed in all arms (10% a year from out of treatment, after 12 months) | −14,470 | −5,644 | +30,776 |
| Re-treatment allowed, but IAT patients who relapse are never re-treated | −14,470 | −11,189 | −14,601 |
| Re-treatment allowed from the first month (10% a year, all arms) | −14,367 | −4,960 | +31,874 |
| Re-treatment allowed from the first month at 50% a year, all arms | −13,868 | −1,563 | +28,827 |
| Abstinence after IAT ends at 12 months (bound) | −14,470 | −40,232 | −64,219 |
| Utility of abstinence (S2) 0.87, the HUI2 population norm | −12,155 | +1,112 | +48,270 |
| Completion 0.75 / 0.98, abstinence among all who start held fixed | −13,611 / −14,955 | −5,145 / −6,641 | +33,251 / +32,434 |
| Utilities: patient-reported set<sup>38</sup> / Wittenberg physical-emotional set | −9,756 / −12,320 | +2,756 / −969 | +31,554 / +38,535 |
| Relapse timing within the first year: k = 0.4943 / 0.797 / 1.0 (constant hazard) | −12,069 / −9,584 / −8,252 | −3,738 / −1,305 / −9 | +35,353 / +37,955 / +39,338 |
| Retention curve shape (k = 0.565) used for the whole relapse curve | −11,428 | −16,857 | −29,511 |
| Durability after 12 months 0.50 / 0.92 (range of the input) | −14,470 / −14,470 | −15,562 / +417 | −18,256 / +78,564 |
| Abstinence among all who start IAT at 36.5% (analysis plan; completers 40.5%) | −11,691 | +4,861 | +57,797 |
| Abstinence among all who start IAT at 23%<sup>8</sup> / 43%<sup>31</sup> | −17,037 / −9,222 | −15,937 / +14,853 | +9,881 / +79,684 |
| Taper fraction 0.066 (5.1% of episodes<sup>66</sup>) / 0.344 (26.8% of exits<sup>67</sup>) | −14,173 / −15,174 | −4,843 / −9,112 | +35,802 / +25,720 |
| Abstinence 12 months after tapering 9.6% / 34% | −14,319 / −14,713 | −5,157 / −7,991 | +35,580 / +26,164 |
| Abstinence 12 months after tapering 50%, naltrexone-supported<sup>78</sup> | −14,931 | −9,975 | +17,949 |
| Illicit use on OST 0.11 / 0.34 (range of the source) | −15,260 / −13,607 | −8,365 / −3,646 | +29,320 / +36,627 |
| Excess medical cost out of treatment \$3,000 / \$20,000 per person-year | −13,020 / −16,540 | −3,780 / −9,434 | +30,285 / +36,428 |
| Standing medical cost on OST \$7,000 per person-year | −10,435 | +4,361 | +47,446 |
| HIV and hepatitis C infection costs excluded | −14,517 | −6,359 | +31,945 |
| Monitoring: 24-hour observation / intensive care for 3 days | −10,816 / −21,205 | −2,454 / −12,844 | +36,468 / +26,079 |
| Ibogaine price \$1,000 / \$10,000 / \$18,000 per course | −10,669 / −19,220 / −26,820 | −2,308 / −10,858 / −18,458 | +36,615 / +28,064 / +20,464 |
| Acute IAT mortality 0 / 0.003 (sourced range) | −14,441 / −14,612 | −6,006 / −6,618 | +33,082 / +31,476 |
| Discount rate 0% / 5% (12 months undiscounted) | −14,470 | −5,231 / −6,629 | +50,592 / +24,413 |
| Treatment expansion: value per IAT recipient if 10% are new entrants (re-treatment allowed) | −13,040 | −1,865 | +36,445 |
| **Value of information per patient at \$100,000/QALY** |  |  |  |
| Expected value of perfect information, all parameters | \$636 | \$3,959 | \$5,245 |
| EVPPI: abstinence at 12 months among all who start (level) / durability after 12 months / both together | \$14 / \$13 / \$3 | \$1,762 / \$13 / \$1,970 | \$1,648 / \$615 / \$2,645 |
| EVSI, 200-person study: 12 months of follow-up | n/a | \$1,457 | \$1,139 |
| EVSI: 2 years (increment from the added year) | n/a | \$1,539 (+82) | \$1,597 (+458) |
| EVSI: 3 years | n/a | \$1,574 (+35) | \$1,697 (+100) |
| EVSI: 4 years | n/a | \$1,577 (+3) | \$1,766 (+70) |
| EVSI: 5 years (increment from year 4) | n/a | \$1,577 (+0) | \$1,809 (+43) |
| Perfect information on the level, durability after 12 months and completion together | n/a | \$1,964 | \$2,687 |

Every threshold and scenario is a full recalculation. Value of information is estimated from the 5,000 probabilistic draws; at 12 months the EVPPI values are of the same order as the estimator's upward bias (at most \$27) and should be read as approximately zero; EVSI is for a study enrolling 200 people to IAT with 10% annual loss to follow-up, with the relapse curve beyond 12 months learned only from follow-up beyond 12 months. Lifetime values, the prior-sensitivity analysis and the full scenario, one-way and EVSI tables are in Appendixes G and H. EVPPI indicates expected value of partial perfect information; EVSI, expected value of sample information; IAT, ibogaine-assisted therapy; n/a, not applicable; NMB, net monetary benefit; QALY, quality-adjusted life-year.

### Scenario and Threshold Analyses

IAT ties with methadone at 5 years if abstinence at 12 months among all who start IAT rises from 29.5% to 33.4% (completers, 37.1%), and at 20 years it stays ahead unless the value falls to 20.7% (23.0%). At 36.5%, the analysis plan’s value, IAT gains at 5 years ($4,861) and at 20 years ($57,797); at the two observed values, 23% and 43%, it loses at 5 years and gains at 20 (−$15,937 and $9,881) or gains at both ($14,853 and $79,684); at the lower 95% limit of the pooled estimate (18.2%) it loses at both (−$24,225 and −$9,709). Completion between 75% and 98%, with abstinence among all who start held fixed, gave 5-year margins of −$5,145 to −$6,641; completion reverses no horizon. Acute IAT mortality within its sourced range (0 to 0.003) moves the margin by a few hundred dollars; IAT and methadone would tie at 20 years at an acute mortality of 6.2%, more than a hundred times the observed clinic rate.

Like the definition of abstinence, the taper fraction depends mainly on what is counted. No value between 0.05 and 0.35 changes the sign of the 20-year result; under the broadest definition (Krebs et al,^67^ 0.344) the 20-year margin falls to $25,720. Abstinence after tapering reverses the 20-year result only above 79%, far beyond any source (9.6%-34%), and no value reverses the 12-month result. In the one-way sensitivity analyses, the parameters whose ranges reverse the 20-year result are abstinence at 12 months among all who start IAT and durability after 12 months; at 5 years, where IAT is behind, the parameters whose favorable values make it the preferred arm are abstinence at 12 months among all who start IAT, methadone retention, durability after 12 months and the methadone program cost (Appendix G.4). Re-treatment changed no conclusion about IAT. Allowing re-entry from the first month rather than after 12 months, at 10% a year in every arm, narrowed IAT’s 12-month deficit from −$14,470 to −$14,367 and its 5-year deficit to −$4,960. Across rates of 5% to 50% a year with either start, the margin ranged from −$14,470 to −$13,868 at 12 months, −$5,871 to −$1,563 at 5 years and $25,274 to $32,340 at 20 years (Appendix G.7), and IAT’s rank never changed (at 35% a year or more from the first month, buprenorphine overtook methadone at 12 months by at most $188). If IAT patients who relapse are never re-treated while people who leave OST return, IAT falls behind methadone at every horizon (−$11,189 at 5 years and −$14,601 at 20 years). In the treatment-expansion scenario, IAT does not break even with methadone at 12 months at any share of recipients who are new entrants, people who would otherwise receive no treatment, because at 12 months it is also slightly behind no treatment (−$170 per new entrant). It breaks even at 5 years if 14.9% of recipients are new entrants; with about four untreated people for every treated person,^79^ if 1% of untreated people and 5% of people on OST chose IAT, 45% of IAT recipients would be new entrants (Appendix G.10).

### Validation

All 66 checks pass at every horizon. Relative to no treatment (lifetime), methadone gains 0.704 QALYs when the model excludes re-treatment, against 1.02 and 1.11 in the published models, and buprenorphine 0.506 against 1.07 to 1.21, both outside the tolerance; with re-treatment allowed, the gains are 1.514 and 1.185 (Appendix I.2). The shortfall reflects first-episode retention with no return, which understates time on OST and favors IAT.

## Discussion

We found that whether IAT is cost-effective from a Medicaid perspective depends on how long abstinence lasts after treatment. Over the 12 months for which ibogaine evidence exists, IAT costs more than methadone and yields similar or slightly fewer QALYs, and at 5 years it is still behind. If abstinence continues to decline along the fitted curve, the ranking reverses at 7.1 years and by 20 years IAT dominates both comparators; if abstinence ended at 12 months, methadone would remain preferred. The economic case for IAT therefore depends on horizons for which there are no ibogaine data. All else equal, a single-administration treatment incurs most of its cost at the outset, while its benefits accrue over time. Maintenance therapies have the opposite profile. Thus any horizon short enough to be supported by evidence will disfavor the former, and any horizon long enough to favor it will rely on extrapolation. The ibogaine price, which no US program yet sets, sharpens the same point: at any price IAT is behind methadone at 12 months and 5 years, and at 20 years it is superior up to a price of $39,541 per course. Nothing in these results supports the use of ibogaine outside medically monitored settings; the monitored episode we costed exists to manage a cardiac risk that is otherwise unmanaged.

What should a study measure? The value-of-information results answer this for the coverage decision. Removing all uncertainty is worth at most $3,959 per patient for a 5-year decision and $5,245 for a 20-year decision, and about half of that value lies in abstinence at 12 months among all who start IAT and durability after 12 months taken together (50% and 50% of EVPI; the 12-month level alone, 45% and 31%). The thresholds show how a study’s result would be used: methadone remains preferred at 5 years unless more than 33.4% of all who start IAT are continuously abstinent at 12 months, and at 20 years unless fewer than 20.7% are. Above these values IAT is preferred if at least 60% of those abstinent at 12 months remain so at 3 years, which only longer follow-up can show. The EVSI values one study design, extended follow-up of people who receive IAT: for a 5-year decision a 200-person study is worth $1,457 per future patient with 12 months of follow-up and $1,539 with 24 months, and for a 20-year decision $1,139 and $1,597. Each additional year of follow-up adds less than the one before: for the 20-year decision the second year adds $458 per future patient, the third $100, and the fourth and fifth together $112. Scaled to 10,000 future patients, 24 months of follow-up is worth about $15 million for the 5-year decision and $16 million for the 20-year decision; following 200 people for a further year costs a small fraction of that (the median pivotal trial supporting a US drug approval in 2015-2016 cost $19 million in total^80^). This pattern reflects the model’s assumption that one shape governs relapse after 12 months; if late relapse follows a different pattern, longer follow-up would be worth more than these estimates suggest. Beyond the EVSI, two recommendations for a comparative trial follow from the model’s structure rather than from a valued study: the informative endpoint is time to first relapse among all patients who start treatment, since a 12-month point-prevalence endpoint would not distinguish sustained abstinence from relapse followed by recovery; and relapse should be verified biologically.

These are the requirements of a coverage decision, not of licensure. A registration trial must show safety and efficacy at its primary endpoint, and nothing in our results argues for delaying approval until durability is known; on the evidence available to 12 months IAT is not cost-effective for Medicaid, which is a finding about coverage. What the value of information shows is that continuing to follow the participants of trials already planned, beyond the endpoint that licensure requires, is worth far more than it would cost: a second year of follow-up in a 200-person study adds $458 per future patient for the 20-year decision, about $4.6 million for a program treating 10,000 people, and $82 per future patient ($0.8 million) for the 5-year decision, for the cost of following an existing cohort for one more year. The recommendation is therefore to keep following trial participants, and the first patients of regulated programs, not to lengthen the trial before approval.

Several modeling choices favor one arm (Appendix A.2). Favoring IAT, the two series behind the base-case efficacy report point-prevalence rather than continuous abstinence, OST retention follows a first episode with no return, the fixed share of illicit use probably overstates use among long-retained patients, and excluding re-treatment adds 7% to the 20-year margin. Favoring the OST arms, the taper fraction and abstinence after tapering are upper estimates, OST incurs no standing medical cost, and averted infections yield no QALY gain.

### Comparison With Other Studies

Wagner et al modeled 106,000 Tennessee adults with OUD over 10 years and found that adding a limited-access, medically monitored ibogaine pathway to existing care was dominant, reducing direct medical costs by $965 million and gaining 97,227 QALYs.^18^ Both arms received the state’s mix of care, in which 48% of people were untreated or not engaged, and most entries into the ibogaine pathway came from untreated active use. The result therefore depends on the assumed rate at which untreated people enter ibogaine treatment, for which no data exist. In their one-way analysis this input had the largest effect on QALYs. That design values moving untreated people into treatment, a gain any effective treatment would show, whereas ours isolates what IAT adds among people starting treatment.

The same authors have since analyzed our decision problem: adults presenting for treatment, given either IAT with protocolized methadone or buprenorphine after non-response or relapse, or immediate methadone or buprenorphine, over 10 years.^81^ Because no published histories link early response to subsequent first return to opioid use, they constructed durability curves from grouped follow-up of one 30-person cohort with 15 documented one-month responders. At the upper edge of their principal constructed curves, 27% of responders (13% of those treated) had not returned to opioid use 48 weeks after the one-month assessment. Per person, and before the cost of the drug, incremental NMB at $100,000 per QALY ranged from −$1,792 to −$6,055, and in each principal probabilistic analysis none of 1,000 draws was cost-effective at that threshold. These probabilistic analyses exclude structural uncertainty, and alternative assumptions about mortality and durability can change the conclusion. For example, assigning background rather than OUD mortality to people off medication and not using opioids lowered the ICERs to $86,535 per QALY versus buprenorphine and $75,705 per QALY versus methadone.

Their principal findings are consistent with our results at 12 months and 5 years, horizons at which our model prefers methadone. At 10 years, however, our model favors IAT over both comparators (its margin over methadone turns positive at about 7 years). The models differ in two assumptions that affect this result. Our base case sets the share of IAT patients abstinent at 12 months from point-prevalence data, which include some people who lapsed and then stopped again, whereas their curves track time to first return to any opioid use. In addition, our model gives people who are abstinent off medication the same non-overdose mortality as people on OST, with no overdose excess, which lies closer to their alternative scenario than to their principal analysis. Both analyses thus show that the value of IAT depends on whether abstinence persists beyond 12 months, which has not yet been reliably established.

### Limitations

Our analysis has limitations. First, IAT efficacy comes from observational series in unregulated settings with heterogeneous protocols, incomplete follow-up and probable selection of patients able to pay and travel; the bias likely runs toward overstatement. No study reports outcomes after ibogaine specifically among people for whom methadone or buprenorphine has failed. Both series report point-prevalence abstinence at 12 months, which overstates the continuous abstinence the model represents, so even the pooled value probably favors IAT. Both 12-month series were treatment-experienced (53% had previously received OST in one and 71% were taking methadone at entry in the other),^8,31^ and in one, methadone exposure predicted a less favorable outcome, a result confounded with the number of prior treatments.^8^ In addition, the head-to-head result is the difference for an average person starting treatment, as if randomly assigned. Reading it as the gain per person who would choose IAT assumes that choosing IAT does not predict outcomes, which current data cannot test. Second, costs for a regulated US program are micro-costed projections; no such program operates. Third, 31 inputs are not confirmed by a published source, among them the ibogaine price, completion of the IAT episode, induction completion, durability after 12 months, the shape of the relapse curve within the first year, the taper fraction, abstinence after tapering, the two standing medical costs and the re-treatment parameters. The base-case abstinence among all who start IAT is the pooled observed estimate (29.5%), which rests on 13 of 44 people; it lies below the 5-year tie value (33.4%) and above the 20-year tie value (20.7%), so the input that matters most is the least well measured.

Durability after 12 months is a judgment, and the curve shape after 12 months is shared by IAT completers and patients who taper off OST, so the durability EVPPI slightly overstates what an IAT study alone could deliver. Every value-of-information estimate is conditional on these priors; Appendix H shows how the estimates move when the priors are re-centered or widened. The drug price is an assumption; payers can read the tie prices in Results against whatever price is eventually set. Generic utility measures may also understate the burden of OST, such as daily dosing, clinic attendance and limits on take-home doses; a larger gap between abstinence and OST would favor IAT at 5 and 20 years. Fourth, our value-of-information estimates concern uncertainty in average outcomes and assume a single coverage decision for all patients.

Outcomes may differ predictably by patient characteristics; the falling relapse risk to which the model is calibrated could itself reflect a mix of people at high and low risk rather than a risk that falls over time for everyone (Appendix D.4). If a subgroup with abstinence above the thresholds in Table 4 could be identified, coverage for that group would be justified even where the average is not, and the value of that information could exceed what we report. Current data cannot estimate such effects. Because the question is which treated patients do well, it does not require a controlled trial and could be answered by following patients as regulated programs begin, rather than by enlarging the registration trial. Fifth, retention comes from one Canadian cohort treated early in the fentanyl era and is extrapolated beyond 3 years. Abstinence after tapering comes from buprenorphine studies, and illicit use on OST from methadone patients; a lower share for buprenorphine^82^ changes that comparison by at most $2,135 to 20 years. When allowed, treatment re-entry follows a constant annual rate from a fixed time after model entry rather than from each person’s relapse; starting it in the first month rather than after 12 months changed IAT’s margin by at most $1,204. Halving or doubling the excess risk of death applied to relapse from abstinence moved IAT’s margin by at most $1,077 and reversed nothing. People who are abstinent off medication carry the same non-overdose mortality as people on OST and no overdose excess; former opioid users who remain abstinent still have elevated mortality, so this choice favors IAT, and a competing model found that this assumption decides whether ibogaine adds or averts deaths.^81^ Sixth, one excess medical cost out of treatment represents two gaps, about $10,000 a year relative to abstinence and about $3,000 relative to OST; using the first for both probably overstates the second (Appendix F.4). Seventh, the cohort is homogeneous; selection of patients on cardiac risk, which largely determines safety, is not modeled. Finally, the 20-year results extrapolate durability far beyond any observation, and new treatments would likely narrow the differences between arms, so the 20-year margins are best read as upper bounds; the 12-month results, by contrast, do not depend on the durability input at all, and the 5-year results depend on it much less (they reverse only above a durability of 0.909).

## Conclusions

From a Medicaid perspective, IAT cannot yet be justified as a covered benefit: at the only horizon supported by evidence it costs more than methadone for similar or slightly fewer QALYs, it remains behind at 5 years, and every horizon favoring IAT depends on how long abstinence lasts beyond the 12 months observed. The 5-year result reverses only if abstinence at 12 months among all who start rises from the observed 29.5% to 33.4%, and the 20-year result holds unless it falls to 20.7% or fewer than 60% of those abstinent at 12 months remain so at 3 years. Better evidence on the durability of abstinence would be very valuable. The Texas program and the federally funded trial could provide it by measuring time to first relapse among all patients who start treatment, with biological verification, and by following participants for at least 24 months, beyond whatever endpoint licensure requires.

## Supporting information

CHEERS 2022 checklist

Technical appendix

## Author contributions

EM: Conception, design, analysis, interpretation, drafting and critical revision. SB: Conception, interpretation, and critical revision. JGK: Conception, interpretation, and critical revision.

## Funding/support

Dr Kahn’s contribution to this work was supported by the National Institute on Drug Abuse (R37-DA15612). The other authors received no specific funding for this work.

## Role of the funder/sponsor

The funder had no role in the design and conduct of the study; collection, management, analysis and interpretation of the data; preparation, review or approval of the manuscript; or the decision to submit it.

## Conflict of interest

Dr Marseille is named as the health economics lead on proposals submitted by two ibogaine developers to the Advanced Research Projects Agency for Health (ARPA-H) ASCENT-IBO program; he has received no payment from either company, and neither company had any role in this study. Drs. Bertozzi and Kahn have no conflicts.

## Patient and public involvement

Patients and members of the public were not involved in the design, conduct or reporting of this study.

## Use of artificial intelligence

The authors made extensive use of Claude (Anthropic) throughout this work: to develop and stress-test the model, to search the literature, to draft the analysis plan, the manuscript and the technical appendix, and to generate the figures. The authors specified the analysis, reviewed every assumption, result and reference against its source, and take full responsibility for the content.

## Data availability

The technical appendix gives the complete model specification and every input with its value, range, distribution and source. The model workbook is available from the corresponding author on reasonable request for noncommercial research use, under an agreement covering attribution and redistribution.

