## Supplementary material for "Cost-Effectiveness of Ibogaine-Assisted Therapy Compared With Methadone and Buprenorphine for Opioid Use Disorder: A US Medicaid Perspective": CHEERS 2022 checklist

Mapped to manuscript version 33 and technical appendix version 10.5, 5 December 2026. Section names are the manuscript's headings. Letters and numbers beginning with a capital letter and a period (A.3, G.1) refer to sections of the technical appendix.

| # | CHEERS 2022 item | Where reported | Notes |
| --- | --- | --- | --- |
| **Title** | | | |
| 1 | Title: identify the study as an economic evaluation and name the interventions | Title page | Reported. |
| **Abstract** | | | |
| 2 | Abstract: structured summary of context, key methods, results and alternative analyses | Abstract | Reported. |
| **Introduction** | | | |
| 3 | Background and objectives: context, question and its practical relevance | Introduction | Reported. |
| **Methods** | | | |
| 4 | Health economic analysis plan: whether one was developed and where it is available | Methods, Overview; Appendix A.3 and Table A2; available from the authors on request | Reported. The plan (version 5, 8 July 2026) was written before the model was built and was not registered; it is available from the authors on request, and Table A2 lists each departure, the reason for it and, where quantified, its effect on the results. |
| 5 | Study population: characteristics, including subgroups | Methods, Perspective, Population and Comparators; Table 1 | Reported. Closed cohort entering at age 40, out of treatment and using; no subgroups (see item 18). |
| 6 | Setting and location relevant to the decision | Introduction; Methods, Perspective, Population and Comparators | Reported. US Medicaid. |
| 7 | Comparators and why chosen | Methods, Perspective, Population and Comparators | Reported. Methadone and buprenorphine; extended-release naltrexone excluded with a stated reason. |
| 8 | Perspective(s) and why chosen | Methods, Perspective, Population and Comparators; Methods, Modified Societal Perspective; Appendix J | Reported. |

| # | CHEERS 2022 item | Where reported | Notes |
| --- | --- | --- | --- |
| 9 | Time horizon and why appropriate | Methods, Outcomes and Horizons; Results, Base Case and the Analytic Horizon; Discussion | Reported. No horizon is designated primary; the reason is stated. |
| 10 | Discount rate(s) and reason | Methods, Outcomes and Horizons; Table 1; Appendix Table G2 (0% to 5%) | Reported. |
| 11 | Selection of outcomes and their relevance | Methods, Outcomes and Horizons | Reported. |
| 12 | Measurement of outcomes: sources and methods | Methods, Retention, Tapering and Abstinence After IAT; Table 1; Appendix D | Reported. |
| 13 | Valuation of outcomes: population and methods used to value them | Methods, Outcomes and Horizons; Table 1; Appendix C.2 | Reported. The standard gamble values were elicited from a US population sample; Appendix C.2 compares the two elicitation sets. |
| 14 | Measurement and valuation of resources and costs | Methods, Costs; Table 1; Appendix F | Reported. Every cost input names its source; hospital costs (monitored days, adverse event care and acute care at relapse) are 2023 HCUPnet means (Appendices F.2 and F.6); the buprenorphine service components are representative Medi-Cal rates, which Appendix F.3 states. |
| 15 | Currency, price date and conversion methods | Methods, Costs; Appendix F.1 | Reported. 2026 US dollars; price index for personal consumption expenditures on health. |
| 16 | Rationale for and description of the model; whether it is publicly available and where | Methods, Model Structure; Figure 1; Appendices A and B | Reported. Availability is set by the data availability statement: the specification and every input are published; the workbook is available from the corresponding author. |
| 17 | Analytics and assumptions: methods for data analysis, extrapolation and structural choices | Methods, Model Structure through Uncertainty and Value of Information; Appendices A.2, A.3, B, D to H | Reported. Appendix A.2 (Table A1) lists each declared asymmetry and the arm it favors. |
| 18 | Characterizing heterogeneity: methods for estimating how results vary across subgroups | Methods, Perspective, Population and Comparators | Reported. The manuscript states that the cohort is homogeneous, that no source reports outcomes after IAT by subgroup, and that entry age is a structural setting. |
| 19 | Characterizing distributional effects: how impacts are distributed across groups | Methods, Perspective, Population and Comparators | Reported. The manuscript states that distributional effects were not assessed. |

| # | CHEERS 2022 item | Where reported | Notes |
| --- | --- | --- | --- |
| 20 | Characterizing uncertainty: methods | Methods, Uncertainty and Value of Information; Appendices G and H | Reported. |
| 21 | Approach to engagement with patients and others affected by the study | Title page, patient and public involvement statement | Reported. Patients and members of the public were not involved. |
| **Results** | | | |
| 22 | Study parameters: values, ranges, references and distributions | Table 1; Appendix Table C1 | Reported. Appendix C.3 records the confirmation status of every input. |
| 23 | Summary of main results: mean costs and outcomes, summary measures | Results, Base Case and the Analytic Horizon; Results, Clinical Outcomes; Tables 2 and 3 | Reported. |
| 24 | Effect of uncertainty on findings | Results, Key Drivers of the Results; Probabilistic Results and the Value of Information; Scenario and Threshold Analyses; Table 4; Figure 2; Appendices G and H | Reported. |
| 25 | Effect of engagement with patients and others | Not applicable | Not applicable: no engagement took place (item 21). |
| **Discussion** | | | |
| 26 | Study findings, limitations, generalizability and current knowledge | Discussion; Comparison With Other Studies; Limitations; Conclusions | Reported. |
| **Other relevant information** | | | |
| 27 | Source of funding and role of funders | Title page, funding and role of the funder statements | Reported. |
| 28 | Conflicts of interest | Title page, conflict of interest statement | Reported. |


Reference: Husereau D, Drummond M, Augustovski F, et al. Consolidated Health Economic Evaluation Reporting Standards 2022 (CHEERS 2022) statement: updated reporting guidance for health economic evaluations. Value Health. 2022;25(1):3-9.
