## Supplementary material for "Cost-Effectiveness of Ibogaine-Assisted Therapy Compared With Methadone and Buprenorphine for Opioid Use Disorder: A US Medicaid Perspective": Technical appendix


This appendix accompanies the manuscript. Every number comes from the model workbook (CEA_Ibogaine_vs_OST_model_v49_4.xlsm): deterministic, scenario, threshold and one-way results are full recalculations of the workbook, and probabilistic results come from 5,000 recalculations. The comparators are opioid substitution therapy (OST) with methadone or buprenorphine. Unless stated otherwise, results are for the Medicaid perspective, with re-treatment excluded, at a willingness to pay of $100,000 per quality-adjusted life-year (QALY); the 12-month horizon is undiscounted and longer horizons are discounted at 3% a year from model entry. Sections are lettered A to J and cited from the main text as "Appendix X.n". References are numbered in order of citation in this appendix and listed at its end, separately from the manuscript's list.

**Abbreviations.** EVPI, expected value of perfect information; EVPPI, expected value of partial perfect information; EVSI, expected value of sample information; IAT, ibogaine-assisted therapy; ICER, incremental cost-effectiveness ratio; NMB, net monetary benefit; OST, opioid substitution therapy with methadone or buprenorphine; OUD, opioid use disorder; QALY, quality-adjusted life-year. Model states: S1, acute; S2, opioid-free, off treatment; S3, on OST without illicit opioid use; S4, on OST and using illicit opioids; S5, out of treatment and using; S6, dead.

### Contents



- **A. Provenance and Declared Asymmetries ... 4**
  - A.1 Software and reproduction ... 4
  - A.2 Declared asymmetries ... 4
  - A.3 Deviations from the analysis plan ... 5
- **B. Model Structure ... 8**
  - B.1 Cycle grid ... 8
  - B.2 Half-cycle correction and discounting ... 9
  - B.3 Exact tracking of abstinence and re-entry by arrival cohort ... 9
  - B.4 The retained pool and the division between S3 and S4 ... 10
  - B.5 Mortality ... 11
  - B.6 Re-treatment ... 12
  - B.7 No-treatment comparator ... 12
- **C. Parameters ... 12**
  - C.1 Full parameter table ... 12
  - C.2 Utilities and the elicitation method ... 19
  - C.3 Confirmation status ... 19
- **D. Retention and Relapse Curves ... 20**
  - D.1 Contrasts drawn from different sources ... 20
  - D.2 Retention fitted to one population cohort ... 20
  - D.3 Weibull curves and the survival they imply ... 22
  - D.4 The shape of the relapse curve ... 23
  - D.5 Abstinence after IAT: all who start, completers, completion and the observed series ... 24
- **E. Tapering Off OST ... 26**
  - E.1 Definitions and what the taper fraction does ... 26
  - E.2 The published sources ... 26
  - E.3 Abstinence after tapering off OST ... 27
  - E.4 Alternatives considered ... 27
  - E.5 Thresholds and one-way results for tapering ... 28
- **F. Unit Costs ... 28**
  - F.1 Price year and index ... 28
  - F.2 IAT episode costs ... 29
  - F.3 Maintenance costs ... 29
  - F.4 Standing medical costs ... 30
  - F.5 HIV and hepatitis C infections ... 33

- F.6 Event costs ... 34
- F.7 Threshold arithmetic for the ibogaine price ... 34

**G. Uncertainty, Scenarios and Further Results ... 35**

- G.1 Probabilistic sensitivity analysis ... 35
- G.2 Scenario analyses ... 37
- G.3 Thresholds ... 40
- G.4 One-way sensitivity analysis ... 41
- G.5 Cardiac monitoring tiers ... 42
- G.6 Preferred arm at other willingness-to-pay values, and horizon milestones ... 43
- G.7 Re-treatment and re-entry ... 44
- G.8 Clinical outcomes per 1,000 people starting each treatment ... 46
- G.9 Lifetime results ... 48
- G.10 Treatment expansion ... 49
- G.11 Each arm relative to no treatment ... 51

**H. Value of Information: A Step-by-Step Guide ... 52**

- H.1 The idea ... 53
- H.2 EVPI and EVPPI, computed from the probabilistic draws ... 53
- H.3 Population values ... 56
- H.4 EVPI and EVPPI results ... 56
- H.5 EVSI: method ... 57
- H.6 EVSI: results ... 58
- H.7 Implications for study design ... 59
- H.8 Questions a reviewer may ask ... 60
- H.9 Sensitivity of the probabilistic and value-of-information results to the priors, and sampling diagnostics ... 61

**I. Validation ... 63**

- I.1 Internal verification ... 63
- I.2 Cross-validation of the OST arms ... 64

**J. Modified Societal Perspective ... 65**

- J.1 Inputs ... 65
- J.2 Results ... 65
- J.3 Stress test of the societal inputs ... 66

**References ... 68**

### A. Provenance and Declared Asymmetries

#### *A.1 Software and reproduction*

The model is a Microsoft Excel workbook (CEA_Ibogaine_vs_OST_model_v49_4.xlsm). Every result reported in the manuscript and in this appendix was produced by recalculating the workbook itself. Deterministic, scenario, threshold and one-way results are full recalculations at the stated settings. For the probabilistic analysis, we overwrote the input cells for each of 5,000 draws and recalculated the whole workbook once per draw in LibreOffice Calc. Because the trace does not depend on the horizon setting (Appendix B.3), the fixed 5-year and 20-year blocks of a 12-month recalculation equal separate runs at those settings, so one recalculation per draw yields all three horizons. No separate replica of the model was used to produce any result.

The workbook contains 66 verification checks (Appendix I.1). All pass at 12 months, 5 years, 20 years and over a lifetime, whether re-treatment is excluded or allowed. We also opened the workbook in Microsoft Excel and recalculated it in full: all checks passed and the base-case results matched those reported here. Visual Basic modules supplied with the workbook repeat the probabilistic analysis in Excel, sampling the same 47 parameters.

#### *A.2 Declared asymmetries*

Table A1 lists the modeling choices that favor one arm and are declared rather than corrected. "Direction" is the arm that the choice favors in the base case.

**Table A1.** Structural and parametric choices that favor one arm

| Choice | Direction | Where quantified (Appendix) |
| --- | --- | --- |
| Abstinence among all who start IAT is the pooled observed value (29.5%; 23% and 43% in two series), but both series report point prevalence, which exceeds the continuous abstinence the model represents | IAT | D.5; G.2; G.3 |
| OST arms set by treatment retention, the IAT arm by persistence of abstinence (different quantities) | IAT | D.2; D.5 |
| OST retention follows a first treatment episode (14-day gap), with no return to treatment when re-treatment is excluded | IAT | I.2; G.7 |
| Re-treatment excluded in the base case (IAT's 20-year margin over methadone is +32,815 rather than +30,776 with re-treatment allowed) | IAT beyond 5 years; none at 12 months | B.6; G.7 |
| When re-treatment is allowed, re-entry starts 12 months after model entry (from the first month, IAT's margin is −14,367 at 12 months and −4,960 at 5 years, against −14,470 and −5,644) | OST arms (slightly) | B.6; G.7 |
| IAT acute completion 0.90 with abstinence among all who start held at 29.5% (at 0.75, IAT's 5-year margin over methadone would be −5,145 rather than −6,108) | OST arms | C.1; D.5 |
| Fixed first-year share of illicit use on OST (0.22); positivity falls during the first year among retained patients (the week-52 share lowers IAT's margin by $601 at 5 years and $953 at 20 years) | IAT (slightly) | B.4 |
| OST induction mortality (0.0008) above IAT treatment-related mortality (0.0005); effect trivial | IAT | Table C1 |

| Choice | Direction | Where quantified (Appendix) |
|---|---|---|
| The ibogaine price ($5,000) is an assumption placed toward the low end of the plausible range because Medicaid pays net of statutory rebates; tie prices are reported so that any price can be applied | IAT, if the eventual price is higher; OST arms, if lower | F.2; F.7; G.3 |
| People who are abstinent off medication (S2) carry the same non-overdose mortality as people on OST and no overdose excess; former opioid users who remain abstinent still have elevated mortality | IAT | B.5 |
| Durability after 12 months (0.75) is a judgment with no OUD-specific source; the curve shape after 12 months is shared by IAT completers and patients who taper off OST, so the durability EVPPI slightly overstates what an IAT study alone could deliver | Not established (the prior-sensitivity runs in H.9 bound its effect) | D.3; D.4; H.9 |
| Taper fraction counts low-dose discontinuation as a successful taper (an upper estimate) | OST arms | E.2 |
| Abstinence measured 1 to 6 months after tapering treated as 12-month abstinence (18.0%) | OST arms | E.3 |
| No standing medical cost on OST (a $7,000 scenario raises IAT's 5-year margin over methadone to +4,361) | OST arms | F.4 |
| Infections averted are assigned no QALY gain | OST arms | F.5 |
| One excess medical cost out of treatment stands for two gaps (about $10,000 relative to abstinence, about $3,000 relative to OST) | Against IAT at 12 months and 5 years; between the two readings at 20 years | F.4 |
| Out-of-treatment overdose and background mortality from different strata of one meta-analysis | Toward IAT at 20 years; negligible earlier | B.5 |
| One illicit-use share for both OST medications | Methadone over buprenorphine, if buprenorphine patients use less | B.4; G.2 |

Two further limitations declared in the manuscript have no clear direction and are not quantified. First, costs for a regulated US IAT program are micro-costed projections (Appendix F.2); no such program operates, so there is no observed cost structure against which to check them. Second, the cohort is homogeneous. Severity, comorbidity and cardiac risk plausibly modify both benefit and harm, and the model does not represent patient selection, which in practice would largely determine safety. The adverse event and mortality inputs (Table C1) are averages for the screened populations of the observational series.

##### *A.3 Deviations from the analysis plan*

An analysis plan (version 5, dated 8 July 2026) was written before the model was built and was not registered. It is available from the authors on request. Table A2 compares it with the reported analysis: each departure, the reason for it and, where known, its effect on IAT's margin over methadone at $100,000 per QALY.

**Table A2.** Deviations from the analysis plan

| Element | Plan (version 5, 8 July 2026) | Reported analysis | Reason | Effect on IAT's margin over methadone |
| --- | --- | --- | --- | --- |
| Utilities | Patient-reported set as base (attributed to "Carter 2024"); Wittenberg et al vignette valuations as an alternative scenario | All four states from Wittenberg et al: standard gamble, expanded descriptors, valued by a US population sample; patient-reported set (Patton et al) as a scenario | The plan mixed patient-reported values for S2 to S4 with a vignette value for S5; one elicitation method throughout, and remission was valued only in the expanded set (C.2). The plan's "Carter 2024" values are from Patton et al | Mixed. Relative to the patient-reported scenario: −4,714 at 12 months, −8,864 at 5 years, +1,261 at 20 years (C.2; G.2) |
| 12-month level of the relapse curve after IAT | Weekly relapse probability 0.015, described as calibrated to Brown and Alper (about 23% to 30% abstinent at 12 months) | The input is abstinence among all who start, with a base value equal to the pooled observed value, 29.5% (23% and 43% in the two series); with completion 0.90, 32.8% of completers are abstinent | The plan's description did not match the value, and 30% is not a 12-month figure (D.5). The series report abstinence among all who start, so that is the quantity entered | Toward the OST arms relative to the plan's value. At the plan's value (36.5% of all who start), IAT's margin would be higher by 2,779, 10,969 and 24,982 at 12 months, 5 and 20 years (Table A1; D.5) |
| Primary outcome | Point prevalence free of illicit opioids at 12 months, also at 3 and 6 months; continuous abstinence as a sensitivity analysis | Proportion in S2 or S3 at 12 months; abstinence after IAT or tapering is modeled as time to first relapse (continuous abstinence); 3- and 6-month values not reported | A cohort survival structure represents continuous abstinence; relapse followed by renewed abstinence within the year is not modeled | Not quantified. The inputs compared with it are point prevalence (Table A1, first row) |
| OST retention | About 50% (methadone) and 30% (buprenorphine) retained at 12 months, from a constant weekly dropout probability (attributed to Bahji 2022, Morgan 2024 and Chambers 2023) | Weibull curves with one shared shape fitted to one Ontario cohort (Elnagdi et al): 48.7% and 41.7% of patients completing induction retained at 12 months | Both arms from one population (D.1, D.2). Bahji 2022 could not be verified and no Morgan 2024 publication exists | Against IAT relative to buprenorphine (higher buprenorphine retention than planned). Not separately quantified |
| Illicit use on OST | Transition from S3 to S4 of 0.35 (Walley et al, about 38%) | Retained pool divided in a fixed 78:22 ratio from first-year urine tests of methadone patients in US programs (Saloner et al) | Replaced after a reference review with recent US data, 77% Medicaid-paid (B.4) | Toward the OST arms. At 0.34, close to the plan's value, IAT's margin is higher by 863, 2,462 and 3,812 at 12 months, 5 and 20 years (G.2) |
| Mortality out of treatment | Monthly probability of fatal overdose of 0.004, highest in the first month after leaving treatment | Monthly 0.00106 (12.7 per 1,000 person-years, Sordo et al), plus a one-time excess probability of death of 0.004 at each unplanned exit from OST and each relapse from S2 | Rate from the out-of-treatment stratum of one meta-analysis; the early peak represented by the one-time excess (B.5) | Not quantified |
| Acute withdrawal disutility | 0.15 for 5 to 10 days in every arm | 1 week at 0.05 (methadone), 0.10 (buprenorphine) and 0.15 (IAT) | Induction burden differs by treatment (C.2) | Toward the OST arms by about 192 at every horizon (0.15 in all arms; G.2) |

| Element | Plan (version 5, 8 July 2026) | Reported analysis | Reason | Effect on IAT's margin over methadone |
| --- | --- | --- | --- | --- |
| Costs not tied to treatment | Event costs only: relapse care, nonfatal overdose at $14,500 per event | Adds an excess medical cost out of treatment ($10,000 per person-year), a background medical cost for all living states ($7,500) and the lifetime cost of new HIV and hepatitis C infections; nonfatal overdose $5,080 per medically attended event | To count Medicaid spending tied to active use and to added years of life (Second Panel); nonfatal overdose re-sourced as a cost per medically attended event (F.4 to F.6) | Mixed. The excess cost out of treatment lowers IAT's margin at 12 months and 5 years and raises it at 20 years; infection costs add 251 and 869 at 5 and 20 years (F.4; F.5) |
| Buprenorphine cost | $4,750 a year retained (2025 dollars) | $4,100 a year retained (2026 dollars), rebuilt from acquisition cost and Medi-Cal service rates | Re-costed (F.3) | None against methadone; favors buprenorphine |
| Horizons | 12 months (base), a 5-year bridge and lifetime (secondary) | 12 months (primary), 5 and 20 years (secondary); lifetime results in the appendix only (G.9) | Evidence ends at 12 months; the model holds today's treatments fixed for life; the Institute for Clinical and Economic Review used 5 years | Presentation only. The lifetime margin (+54,131) exceeds the 20-year margin (+32,815); at 5 years IAT is behind methadone (−6,108) |
| Fentanyl subgroup | Fentanyl and heroin subgroups; IAT given the buprenorphine retention penalty (about 16%; 0% to 30%) | Not done | No IAT data from the fentanyl era to stratify; OST retention comes from a cohort treated early in the fentanyl era | Toward IAT, since the planned penalty applied to IAT only. Not quantified |
| Population and other scenarios | Adults aged 18 to 65, treatment-seeking or re-entering; IAT eligibility ceiling of 75% falling to 50%; hospital vs specialty-clinic setting | Closed cohort entering at age 40, out of treatment and using; eligibility not modeled; setting represented by monitoring tiers from 24-hour observation to 3 days of intensive care (G.5) | Eligibility changes the number treated, not results per person | None on per-person results |
| Probabilistic analysis | 10,000 iterations in Excel (Visual Basic); correlated parameters through a Cholesky factor; regression-based ranking of inputs as an internal check | 5,000 draws, each a full recalculation of the workbook in LibreOffice Calc; parameters sampled independently, except that induction completion is linked to retention, abstinence among completers is derived from abstinence among all who start, and the shape of the relapse curve after 12 months is derived from durability; the ibogaine price is held fixed; no ranking reported (A.1; G.1) | Run time of a full recalculation per draw; the workbook was also recalculated in Excel for confirmation (A.1) | None expected |
| Thresholds and value of information | Thresholds by Goal Seek; EVPI and EVPPI for one subset (IAT durability) | Thresholds by bisection on full recalculations; EVPPI for the 12-month level and durability after 12 months, separately and together; EVSI for follow-up duration added (H); prior-sensitivity runs (H.9) | Separate the two parts of durability (how many are abstinent at 12 months, and how many of those remain so), and value study length | None (additional analyses) |

| Element | Plan (version 5, 8 July 2026) | Reported analysis | Reason | Effect on IAT's margin over methadone |
|---|---|---|---|---|
| Additional analyses | Not planned | Treatment-expansion scenario (G.10); each arm against no treatment (G.11); a bound in which abstinence after IAT ends at 12 months (G.2); timing of re-entry (G.7); cross-validation against two published models (I.2); a separate relapse curve for patients who taper off OST (E.3) | Added during the analysis | Reported in the sections cited |
| Modified societal perspective | Employment about 15% out of treatment, 42% on OST and 55% abstinent (attributed to Florence 2021); wages about $42,000 to $48,000; crime $126 a day lower on OST (Krebs et al) | Employment 0.32 (S5), 0.35 (S4) and 0.44 (S2 and S3, with no premium for abstinence) from Rhode Island Medicaid payroll data (Burke et al); earnings $30,000; crime $177 a day (same source, restated); victims' intangible costs excluded (J.1) | Florence 2021 does not report employment probabilities, so the planned values were withdrawn | Against IAT relative to the plan (no abstinence premium). Not quantified |
| Review of parameter sources | PRISMA-reported review of parameter sources | No systematic review; sources from targeted searches, with the confirmation status of every input recorded (C.3) | Scope | None |

Margins are differences in incremental net monetary benefit ($) at $100,000 per QALY, re-treatment excluded; a positive value means the reported analysis gives IAT a larger margin than the alternative named. Letters and numbers in parentheses refer to sections of this appendix. EVPI indicates expected value of perfect information; EVPPI, expected value of partial perfect information; EVSI, expected value of sample information; IAT, ibogaine-assisted therapy; QALY, quality-adjusted life-year.

### B. Model Structure

#### *B.1 Cycle grid*

The model advances the cohort through 547 cycles of unequal length. Cycle length follows the rate at which the transition probabilities change. Fine resolution is used only during the acute and induction window, where acute completion, induction failure and early relapse change fastest, and coarse resolution thereafter. Weeks 0 to 8 are eight weekly cycles (cycles 1 to 8). A single realignment cycle (cycle 9) of about 4.7 days then places the grid on month boundaries, and all subsequent cycles (10 to 547) are monthly, running to age 85. Under the model's convention of a 52-week year, a month is 52/12 = 4.333 weeks, so two months equal 8.667 weeks, and the realignment cycle is the 0.667-week remainder after the eight weekly cycles. Every reporting horizon therefore falls on a cycle boundary (Table B1), so no outcome is interpolated between cycles.

**Table B1.** Reporting horizons and cycle indices

| Reporting point | Cycle | Elapsed time |
|---|---|---|
| End of the acute and induction window | 8 | 8 weeks |
| Grid realignment | 9 | About 2 months |

| Reporting point | Cycle | Elapsed time |
| --- | --- | --- |
| 12 months (primary outcome, read here at every horizon setting) | 19 | 1 year |
| 5 years | 67 | 5 years |
| 20 years | 247 | 20 years |
| End of horizon (age 85) | 547 | 45 years from age 40 |

##### *B.2 Half-cycle correction and discounting*

The model distinguishes two kinds of accrual. Treatment costs, standing medical costs, utility and person-years accrue continuously at a rate that generally differs between the start and the end of a cycle. These flows are calculated with the trapezoidal rule: the contribution of cycle $i$ is the average of the flow rate at its start and at its end, multiplied by the cycle length, $C_i = ½(r_{i-1} + r_i) \times \Delta t_i$. Because cycle lengths differ, the cycle-specific $\Delta t_i$ is kept explicit, so the correction remains exact across the change from weekly to monthly cycles.[1] Costs, QALYs, the person-years to which the societal costs apply and the opioid-free person-years all use this rule.

Discrete events (an overdose, a relapse episode, a re-induction, a new infection and the one-time excess deaths after exit and relapse) are not flows. Their costs are counted in full in the cycle in which they occur and discounted at the cycle midpoint, like every other cost. The 12-month horizon is undiscounted; longer horizons are discounted at 3% a year from model entry.[2] New HIV and hepatitis C infections are charged their lifetime cost at the time of infection (Appendix F.5).

##### *B.3 Exact tracking of abstinence and re-entry by arrival cohort*

S2 (opioid-free, off all treatment) is one of two pools whose exit risk depends on time since entry rather than on model time. Every entrant to S2 follows a Weibull relapse curve $S(u) = \exp(-(\lambda u)^k)$ in time since abstinence began, $u$, with a shared two-piece shape ($k_1 = 0.2613$ within the first year; the shape after 12 months set by the durability input) and a level set by the route of entry (Appendix D.3). IAT completers enter at time zero with 32.8% still abstinent at 12 months (29.5% of all who start; Appendix D.5). Patients who taper off methadone or buprenorphine enter throughout the horizon with 18.0% still abstinent at 12 months. When re-treatment is allowed, IAT patients who relapse, start methadone and later taper off it also enter S2 after time zero, at the same 18.0%.

The workbook tracks every arrival cohort exactly, each with its own clock. Because background mortality depends only on age, and therefore on calendar time, it can be factored out of the sum over cohorts. The abstinent population at time $t$ contributed by all entrants after time zero is $S2(t) = B(t) \times \Sigma_i [\text{inflow}_i / B(t_i)] \times S(t - t_i)$, where B is the background survivor function, $\text{inflow}_i$ the arrivals in cycle $i$ at time $t_i$, and S the relapse curve for that route of entry. Relapses out of S2 then follow by population balance: the previous population less background deaths, plus entrants, less the current population. IAT completers who begin abstinence at time zero form a single cohort whose curve is evaluated directly.

The same method applies to people who re-enter OST when re-treatment is allowed. Each group of re-entrants follows the retention curve from its own start (trace columns BG to BN). If re-entrants instead rejoined the original cohort and were given the discontinuation risk for time since model entry, a person restarting in year 5 would be treated as almost never leaving, because that risk falls steeply over time ($k = 0.565$); this would favor the OST arms whenever re-treatment is allowed (Appendix G.7).

*Validation.* The S2 populations and relapse flows reproduced an independent arrival-cohort calculation in Python to within $10^{-17}$ in every arm, and the re-entrant pools to within $6 \times 10^{-17}$, with re-treatment excluded and allowed. Five checks guard the method (Appendix I.1): check 35 compares the first-cycle relapse probability of each route of entry with its closed form; check 37 requires the relapses obtained by population balance to equal a direct arrival-cohort sum at cycles 100 and 300 in all three arms; check 38 requires that, with re-treatment excluded, the IAT arm has no later entrants and its S2 trace equals the closed form; check 48 bounds the S2 population from later entrants by their surviving arrivals; and check 63 bounds the re-entrant pools. Because no step refers to the horizon setting, the trace is the same at every horizon, which is why the continuous horizon curve (manuscript Figure 2) and separate runs at each horizon give identical results.

##### ***B.4 The retained pool and the division between S3 and S4***

S3 (on OST, no illicit use) and S4 (on OST, using) are not linked by a transition rate. Each cycle the retained pool is divided in a fixed 78:22 ratio, so the two states share treatment cost, exit risk and infection risk and differ in utility (0.760 and 0.635). Only exits from S3 can taper to S2. The division therefore acts as a utility discount on retained time ($0.78 \times 0.760 + 0.22 \times 0.635 = 0.733$ per retained year) and as a reduction in the taper flow.

Saloner et al analyzed 194,333 urine specimens from 16,386 methadone patients in opioid treatment programs in 10 US states, 2017 to 2021 (77% Medicaid-paid).[3] A specimen exists only while a patient attends, so positivity measures illicit use among retained patients, the quantity S4 represents. Adjusted positivity fell from 21.8% to 17.1% for fentanyl and from 8.4% to 4.3% for heroin between week 1 and week 52, so over the first year about 19% of specimens were fentanyl-positive and about 6% heroin-positive, and any illicit opioid lies between about 19% (complete overlap) and 25% (no overlap); 0.22 assumes that half of heroin-positive specimens were also fentanyl-positive. The value is thus derived from the published week-1 and week-52 figures and an assumed overlap. Ontario data are consistent: 20.1% of 152,246 tests in OST patients in 2020 were fentanyl-positive,[4] and 13% were fentanyl-positive plus 7.6% positive for other opioids in a 2014 to 2021 clinic cohort.[5] Positivity also rose with calendar year (fentanyl in first specimens: 13% in 2017, 53% in 2021), so a value for the current fentanyl era could be higher; a higher share favors IAT.

Holding the share fixed probably favors IAT slightly. Among patients who stay on methadone, adjusted positivity falls during the first year (fentanyl from 21.8% to 17.1% of specimens, heroin from 8.4% to 4.3%), and patients who use while in treatment are more likely to leave it, so a first-year average overstates illicit use among long-retained patients. Evidence beyond the first year is sparse. Using the week-52 share (0.19) throughout lowers IAT's margin over methadone by $528 at 5 years and $747 at 20 years when the taper fraction is restated so that the share of exits reaching S2 is unchanged, or by $615 and $953 when only the share is changed. Over its sampled range (0.11 to 0.34) the share moves the 5-year margin from −8,365 to −3,646; at 5 years IAT ties methadone at a share of 0.52, more than twice the base, and no value between 0.02 and 0.70 reverses the 20-year or lifetime result (Appendix G.3).

The source covers methadone only. A scenario sets the buprenorphine share at 0.6 times the methadone value, after an Ontario cohort in which persistent use was less common on buprenorphine;[6] it changes only the comparison with buprenorphine, lowering IAT's 5-year margin over buprenorphine from −1,956 to −3,406. Wittenberg et al valued stabilized methadone slightly below stabilized buprenorphine (0.758 and 0.774), whereas the model uses one S3 utility (0.760) for both.[7]

##### ***B.5 Mortality***

Background mortality rises with age as a Gompertz hazard, $h(a) = h_0 \times \exp(b(a - 40))$, with $h_0 = 0.004$ per year at age 40 and $b = 0.085$ per year of age (fitted to US life tables, ages 50 to 85).[8] It applies to every living state. Out of treatment (S5), overdose mortality of 0.00106 per month (12.7 per 1,000 person-years, pooled across 11 cohorts out of methadone treatment) is added to it,[9] and OST induction mortality (0.0008) applies during the first 4 weeks of OST. Sordo et al report no nonoverdose rate, so the background value is derived by subtraction: pooled all-cause mortality minus overdose mortality in the buprenorphine stratum, $4.3 - 1.4 = 2.9$ per 1,000 person-years in treatment and $9.5 - 4.6 = 4.9$ out of treatment. An illustrative person-time weighting (35% in treatment, 40% out, 25% abstinent at 0.003) gives 0.0037, and the base value is this buprenorphine anchor rounded to 0.004; the methadone stratum (8.7 and 23.4) would give 0.013. It therefore has no confidence interval. No excess beyond this background applies to people who are abstinent off medication (S2), so they carry the same non-overdose mortality as people on OST and no overdose risk except at relapse. Former opioid users who remain stably abstinent still die at well above general-population rates,[10] so this choice favors IAT (Table A1); a competing model found that assigning out-of-treatment OUD mortality to this state decides whether ibogaine adds or averts deaths.[11]

Because the two inputs come from different strata, the model's ratio of out-of-treatment to in-treatment mortality at age 40 is $(4.0 + 12.7)/4.0 = 4.2$, against the source's all-cause ratios of 3.2 for methadone and 2.2 for buprenorphine. We kept the overdose figure because out-of-treatment overdose risk in the US fentanyl era is unlikely to be lower than this pre-fentanyl methadone figure. Setting the S5 overdose excess so that the ratio equals 3.2 (0.000733 per month) or 2.2

(0.000400 per month) changes IAT's margin over methadone by at most $1,369 through 20 years ($3,896 over a lifetime) and over buprenorphine by at most $3,020 through 20 years (Table G2).

Two one-time excess probabilities of death, each 0.004, apply at the moment of exit. The first applies to every unplanned exit from OST (S3 or S4 to S5) and represents the 4-week mortality spike after treatment ends (pooled relative risk 6.01 relative to time in OAT; the ratio to later time out of OAT is 1.81). The value is derived as the in-OST all-cause rate, 11.3 per 1,000 person-years, times 6.01 over 4/52 of a year, a cumulative 4-week risk of 0.0052, less the 0.0013 that the model already applies in S5 over 4 weeks, giving 0.0039, rounded to 0.004.[12] The second applies to every relapse from S2 to S5 in every arm and represents loss of tolerance after a period of abstinence.[13,14] The first falls only on the OST arms; the second falls most heavily on IAT, whose failures accumulate through relapse from S2. Whether the two risks differ, and in which direction, is not established (people who leave OST also lose tolerance; people who relapse from longer abstinence may have lost more), so they share one value. Halving or doubling the relapse term (0.002 or 0.008) moves IAT's margin over methadone by at most $356 through 5 years and $1,077 at 20 years and reverses nothing (Scenarios section 24d of the workbook); setting it to 0 or 0.01 moves the margin by at most $485 at 5 years and $1,530 at 20 years. Background mortality is not sampled; over its one-way range (0.003 to 0.024) the 20-year margin ranges from +18,621 to +33,754 without changing sign.

##### ***B.6 Re-treatment***

In the base case the model excludes re-treatment: people who relapse after IAT or leave OST do not start treatment again. Every base-case result is also reported with re-treatment allowed, all other inputs unchanged. When it is allowed, people out of treatment (S5) start OST at 10% a year in every arm, from 12 months after model entry (Parameters row 243; from the first month as a scenario). The rate is a constant annual probability on model time, applied to everyone in S5 once the start time has passed, rather than a rate that depends on the time since each person failed treatment. Scenarios vary the rate from 5% to 50% a year with either start (Appendix G.7). Re-entrants in the methadone and buprenorphine arms restart their own medication (each arm's retention curve, annual cost and illicit-use share). People who relapse after IAT, who have no OST medication to return to, start methadone, the comparator on the efficient frontier; buprenorphine and a repeat ibogaine episode are scenarios (Table G6). A re-entrant pays a re-induction episode ($3,800), faces the OST induction death risk, follows the retention curve from his or her own start (Appendix B.3), is divided 78:22 between S3 and S4, pays the annual OST cost and, on leaving, either tapers to S2 or returns to S5 with the post-exit death risk, exactly as in the OST arms.

Every re-entry attempt onto OST succeeds (Parameters row 49 = 1). Re-entrants therefore skip the induction-failure step that first-time starters face. This simplification applies equally in every arm and is noted as an open item. Because no re-entry attempt fails, the reduction in success after a failed attempt (a factor of 0.7) never applies in the main re-treatment results; it acts only in the scenario in which IAT is repeated.

##### *B.7 No-treatment comparator*

A switch (Parameters row 173) turns the methadone arm into a no-treatment arm: everyone starts out of treatment and using (S5), with no induction death, cost or disutility. No treatment is never a comparator in a reported head-to-head result. It is used for three purposes only: the cross-validation against published models, which report gains relative to no treatment (Appendix I.2); the treatment-expansion scenario, in which some IAT recipients would otherwise have remained untreated (Appendix G.10); and the comparison of each arm with no treatment (Appendix G.11). When re-treatment is allowed, people in the no-treatment arm may start methadone on their own at the re-treatment rate (10% a year from 12 months, or from the first month in the corresponding scenario).

#### C. Parameters

##### *C.1 Full parameter table*

Table C1 lists every input with its base value, range, sampling distribution, source and whether a published source confirms it. Beta distributions (method of moments, mean equal to the base value, standard deviation equal to one-quarter of the range) apply to probabilities and utilities, and PERT distributions (mode equal to the base value) to costs, the two Weibull shapes and the taper fraction. These 47 parameters are sampled in the probabilistic analysis and varied in the one-way analysis (the three acute-window disutilities and durability after 12 months are sampled; the first-year relapse shape and the ibogaine price are not). "Not sampled" parameters are held at the base value in the probabilistic analysis but varied in the one-way, threshold and scenario analyses. "Structural" settings and scenario settings are varied only by scenario. "Derived" values are computed from other inputs and are not entered. The one-way analysis has 58 rows (Appendix G.4).

The relapse curve after IAT is set by its 12-month value among all who start IAT; dividing by completion gives the 12-month value among completers, and the weekly value shown for completers is derived from it. The retention curves and the curve after tapering are set through weekly values that, compounded over 52 weeks, give each curve's 12-month value; the manuscript reports the 12-month values. The weekly values are not constant weekly risks, because the Weibull curves change over time (Appendix D.3). Two constants recorded in the workbook are not inputs: the induction completion assumed when the retention curves were fitted (0.90 and 0.85), which the link between induction completion and retention uses (Appendix D.2). The societal inputs are listed at the end of the table and described in Appendix J.

**Table C1.** Model inputs (Parameters sheet of the workbook): base value, range, distribution, source and confirmation status

| Parameter | Base | Low | High | Distribution | Source or note | Confirmed |
| --- | ---: | ---: | ---: | --- | --- | --- |
| **Transition probabilities, survival and mortality** | | | | | | |
| IAT acute completion (leaves the inpatient episode opioid-free) | 0.9 | 0.75 | 0.98 | Beta | No study reports it; 11 of 14 needed no morphine within 24 hours;[15] assumption (Appendix D.5) | N |
| IAT treatment-related mortality (regulated setting) | 0.0005 | 0 | 0.003 | Beta | No deaths in 191 treated in one series;[16] 6 deaths within 72 hours in 10,382 OUD treatments at 11 clinics (0.058%; clinic-reported, not independently adjudicated);[17] upper bound a judgment informed by the fatality series (19 deaths, no denominator)[18] | Y |
| IAT serious nonfatal adverse event | 0.02 | 0.01 | 0.05 | Beta | Assumption: escalation beyond protocol monitoring (arrhythmia needing intervention). Bounded by no serious adverse event in 20 volunteers, with QTcF to 501 ms resolving without intervention;[19] no torsades in 14 patients with 7 QTc >500 ms;[15] | Y |
| Methadone induction completion | 0.9 | 0.85 | 0.95 | Beta | Assumption; at least the 30-day retention of 75.4%;[20] linked to the retention curve (Appendix D.2) | N |
| Buprenorphine induction completion | 0.85 | 0.75 | 0.92 | Beta | Assumption; at least the 30-day retention of 67.8%;[20] 94% of inpatients randomized to buprenorphine-naloxone began it;[21] linked to the retention curve | N |
| 12-month continuous abstinence among all who start IAT (efficacy input) | 0.295 | 0.16 | 0.43 | Beta | Pooled observed value, 13 of 44 (23%, 7 of 30; 43%, 6 of 14), both point prevalence; range gives the Beta the binomial standard deviation of 13 of 44 (0.0675). A value of 0.3646 is a scenario | Y |
| Relapse from S2, IAT completers (weekly value; derived) | 0.02122 | 0.0141 | 0.0327 | Derived | 1 − (abstinence among all who start / completion)^(1/52); S(1) = 0.328 at the base values | Derived |
| Relapse from S2, patients who taper off OST (weekly value) | 0.03239 | 0.02053 | 0.04407 | Not sampled | 18.0% abstinent at 12 months: pooled 183 of 1,014 opioid-negative 4 weeks to 6 months after a buprenorphine taper;[22] range 9.6%[23] to 34%[24] (Appendix E.3) | N |
| Methadone discontinuation (weekly value) | 0.01375 | 0.0106 | 0.0212 | Beta | Fitted conditional on induction:[20] 48.7% of inducted patients (43.8% of all starters) in treatment at 12 months (Appendix D.2) | Y |
| Buprenorphine discontinuation (weekly value) | 0.01668 | 0.0129 | 0.0212 | Beta | Same cohort:[20] 41.7% of inducted patients (35.4% of all starters) in treatment at 12 months | Y |
| Illicit use on OST (S4 share of the retained pool) | 0.22 | 0.11 | 0.34 | Beta | First-year fentanyl and heroin positivity, methadone patients in US programs,[3] with an assumed overlap; consistent with Ontario data[4,5] (Appendix B.4) | Y |
| Fatal overdose out of treatment, S5 (monthly) | 0.00106 | 0.00038 | 0.003 | Beta | 12.7 per 1,000 person-years out of methadone treatment, 11 cohorts;[9] low value from the single buprenorphine cohort; high value for the fentanyl era (Appendix B.5) | Y |

| Parameter | Base | Low | High | Distribution | Source or note | Confirmed |
|---|---:|---:|---:|---|---|---|
| OST induction mortality (first 4 weeks) | 0.0008 | 0 | 0.0025 | Beta | First-4-week hazard (0.00088);[9] range includes 0 | Y |
| Excess death per unplanned exit from OST | 0.004 | 0.001 | 0.01 | Beta | 11.3 per 1,000 person-years in OST × relative risk 6.01 in the 4 weeks after cessation × 4/52, less the 4-week S5 baseline (0.0013);[12] OST arms | Y |
| Excess death per relapse from S2 (all arms) | 0.004 | 0.001 | 0.01 | Beta | Set equal to the exit value; loss of tolerance[13,14] | N |
| Weibull shape, relapse from S2, within the first year (all entrants) | 0.2613 | 0.171 | 1.0 | Not sampled | Held fixed; governs relapse timing within year 1 only (1 = constant hazard) and is swept as a timing sensitivity (Appendix D.4) | N |
| Durability after 12 months: share of patients abstinent at 12 months still abstinent at 3 years, S(3)/S(1) (all entrants to S2) | 0.75 | 0.50 | 0.92 | PERT | Judgment informed by general-population remission studies (Dawson 2007;[25] McCabe 2016[26]); no OUD-specific source. The shape after 12 months is derived from it and the 12-month level in every draw (Appendix D.3) | N |
| Weibull shape, OST retention | 0.565 | 0.366 | 0.792 | PERT | Joint fit to both OST arms, conditional on induction[20] (Appendix D.2) | Y |
| Taper fraction: illicit-free exits reaching S2 | 0.1479 | 0.05 | 0.35 | PERT | 663 of 5,746 methadone discontinuers (11.5%) on 10 mg or less at last dispensing,[20] divided by the 0.78 illicit-free share; an upper estimate (Appendix E) | N |
| Background (nonoverdose) mortality at age 40, per year | 0.004 | 0.003 | 0.024 | Not sampled | Buprenorphine stratum, by subtraction (2.9 in and 4.9 out of treatment per 1,000 person-years, person-time weighted), no confidence interval;[9] range spans the methadone stratum (8.7 to 23.4) and the pooled all-cause rate among people using extramedical opioids;[27] Gompertz rise with age (Appendix B.5) | N |
| Gompertz slope, per year of age | 0.085 | 0.06 | 0.11 | Not sampled | Fitted to US life tables, ages 50 to 85[8] | Y |
| **Utilities (standard gamble, expanded descriptors)** | | | | | | |
| S2, opioid-free | 0.807 | 0.78 | 0.834 | Beta | Remission[7] | Y |
| S3, on OST, no illicit use | 0.76 | 0.73 | 0.8 | Beta | Stabilized methadone 0.758, buprenorphine 0.774[7] | Y |
| S4, on OST, using | 0.635 | 0.55 | 0.72 | Beta | Midpoint of stabilized treatment (0.758) and active injection (0.512); judgment | Y |
| S5, out of treatment and using | 0.512 | 0.475 | 0.549 | Beta | Active injection[7] | Y |
| Acute withdrawal disutility, 1 week, IAT | 0.15 | 0.05 | 0.25 | PERT | Withdrawal before dosing plus a 12- to 36-hour session[28] | Y |
| Acute withdrawal disutility, 1 week, methadone | 0.05 | 0.02 | 0.1 | PERT | Residual withdrawal during dose titration; judgment | N |
| Acute withdrawal disutility, 1 week, buprenorphine | 0.1 | 0.05 | 0.15 | PERT | Moderate withdrawal required before induction; risk of precipitated withdrawal; judgment | N |
| Disutility per serious nonfatal adverse event, IAT | 0.3 | 0.15 | 0.5 | Not sampled | Intensive or step-down stay for arrhythmia; judgment | N |
| Duration of adverse event disutility (days) | 3 | 1 | 7 | Not sampled | Judgment | N |

| Parameter | Base | Low | High | Distribution | Source or note | Confirmed |
| --- | ---: | ---: | ---: | --- | --- | --- |
| **Costs (2026 US$)** | | | | | | |
| Ibogaine, per course | 5,000 | 1,000 | 18,000 | Not sampled | Assumption (no US product is approved): between a near-manufacturing-cost public-sponsor price (about $1,000) and branded-psychedelic pricing (about $17,000-$22,000 per administration, from the $50,000-$65,000 a year Compass Pathways indicated to investors for COMP360 over about three doses[29]), placed low because Medicaid pays net of statutory rebates of at least 23.1% of the average manufacturer price.[30] Not sampled: a payer decision variable, not an uncertainty research can resolve; scenarios at $1,000, $10,000 and $18,000 and tie prices by horizon (Appendix F.7) | N |
| Pretreatment workup | 520 | 400 | 700 | PERT | Medicare physician fee schedule[31] | Y |
| Cardiac-monitored inpatient day | 2,564 | 1,969 | 3,962 | PERT | HCUPnet[32] (MS-DRG 310, not admitted through the emergency department, 2023; Appendix F.2) | Y |
| Monitored days per IAT episode | 2.5 | 2 | 3 | PERT | Two to three nights of telemetry, averaged | Y |
| Physician supervision per IAT episode | 850 | 600 | 1,400 | PERT | CPT 99291-99292 and 90792 | Y |
| Post-discharge counseling, 21 sessions (completers only) | 2,100 | 1,500 | 3,000 | PERT | CPT 90834, Medicaid fee-for-service | Y |
| Drug testing, year 1 (S2, IAT arm) | 380 | 250 | 550 | PERT | CPT 80305-80307 | Y |
| Serious adverse event care, per event | 12,010 | 7,527 | 19,111 | PERT | HCUPnet[32] (MS-DRGs 308-310, Medicaid, 2023; Appendix F.2) | Y |
| Methadone program bundle, per week | 152 | 135 | 277.29 | PERT | California Drug Medi-Cal rates;[33] high value CMS Medicare G2067, 2026[34] | Y |
| Buprenorphine, per year retained | 4,100 | 2,900 | 6,000 | PERT | Acquisition cost[35] plus representative Medicaid services (Appendix F.3) | Y |
| Excess medical cost out of treatment and using (S5), per person-year | 10,000 | 3,000 | 20,000 | PERT | Medicaid burden studies[36,37] net of care counted separately; cross-checks[38,39] (Appendix F.4) | N |
| Background medical cost, all living states, per person-year | 7,500 | 4,000 | 12,000 | PERT | Medicaid per-enrollee spending; future unrelated costs[40] (Appendix F.4) | N |
| Acute care per relapse episode | 1,514 | 668 | 7,704 | PERT | HCUPnet[32] (opioid-related emergency visits, 12% admitted, Medicaid, 2023; Appendix F.6) | Y |
| Nonfatal overdose, per medically attended event | 5,080 | 2,000 | 26,000 | PERT | Derived from emergency and inpatient costs,[41] one-third admitted (Appendix F.6) | Y |
| Medically attended nonfatal overdoses per fatal overdose | 7 | 4 | 15 | PERT | Massachusetts linked data[42] | Y |
| Fatal overdose, medical cost | 6,650 | 2,000 | 12,000 | PERT | $5,462 in 2017[43,44], restated | Y |
| Re-induction episode (re-treatment) | 3,800 | 2,000 | 8,000 | PERT | Weighted average | Y |

| Parameter | Base | Low | High | Distribution | Source or note | Confirmed |
|---|---:|---:|---:|---|---|---|
| Resuscitation cost per IAT treatment-related death | 12,000 | 3,000 | 30,000 | PERT | Convention bounded by advanced cardiac life support and intensive care costs | N |
| **HIV and hepatitis C (Appendix F.5)** | | | | | | |
| Share of people with OUD out of treatment who inject | 0.4 | 0.25 | 0.55 | Beta | Judgment informed by national estimates[38,45,46] | N |
| New HIV infections per 100 person-years of injecting | 0.1 | 0.04 | 0.9 | PERT | Surveillance over the injecting population;[47,48] high value from cohorts[49] | N |
| Lifetime HIV medical cost per infection | 384,900 | 272,400 | 495,600 | PERT | Least favorable scenario of Bingham et al;[50] low value[51] | Y |
| New hepatitis C infections per 100 person-years of injecting | 6.1 | 0.8 | 14 | PERT | National estimates[48,52,53] | Y |
| Hepatitis C medical cost per new infection | 19,400 | 3,800 | 33,600 | PERT | Derived (Appendix F.5)[54,55] | N |
| Risk ratio for HIV on OST (S3 and S4) | 0.46 | 0.32 | 0.67 | PERT | Meta-analysis[56] | Y |
| Risk ratio for hepatitis C on OST | 0.5 | 0.4 | 0.63 | PERT | Meta-analysis[57] | Y |
| **Re-treatment, conventions and scenario settings** | | | | | | |
| Annual re-treatment from S5 after year 1, IAT arm (when allowed) | 0.1 | 0 | 0.5 | Not sampled | Assumption; from 12 months (row 243); IAT patients who relapse start methadone (Appendix B.6) | N |
| Annual re-treatment from S5 after year 1, OST arms (when allowed) | 0.1 | 0 | 0.5 | Not sampled | Assumption; from 12 months (row 243); scenarios 5% to 50% a year (Appendix G.7) | N |
| Share of re-entry attempts that succeed | 1 | 0.7 | 1 | Not sampled | Assumption; re-entrants skip the induction-failure step (Appendix B.6) | N |
| Earliest time at which people out of treatment can start treatment again (years) | 1 | 0.083 | 1 | Structural | Base from 12 months, scenario from the first month (Appendix B.6; G.7) | Setting |
| Share of the IAT core cost borne by noncompleters | 0.5 | 0.25 | 1 | Not sampled | Assumption | N |
| Weeks of OST consumed before an induction failure | 4 | 1 | 8 | Structural | Modeling convention | N |
| Reduction in success after a failed re-treatment attempt (multiplier) | 0.7 | | | Structural | Placeholder; inert in the main results (Appendix B.6) | Placeholder |
| Buprenorphine S4 share, multiplier on the methadone value | 1 | 0.6 | 1 | Structural | Scenario setting:[6] base 1 | Setting |
| Standing medical cost on OST, per person-year | 0 | 0 | 7,000 | Structural | Scenario setting: base $0; $7,000 scenario (Appendix F.4) | Setting |
| Abstinence after IAT ends at 12 months (bounding scenario) | 0 | 0 | 1 | Structural | Scenario setting: every completer still abstinent at 12 months relapses in the next month (Appendix G.2) | Setting |

| Parameter | Base | Low | High | Distribution | Source or note | Confirmed |
| --- | ---: | ---: | ---: | --- | --- | --- |
| Willingness to pay ($/QALY) | 100,000 | 50,000 | 150,000 | Structural | Benchmarks of the Institute for Clinical and Economic Review;[58] a US health opportunity cost estimate of $104,000 (95% uncertainty interval, $51,000-$209,000)[59] | Y |
| Annual discount rate (from model entry; the 12-month horizon is undiscounted) | 0.03 | 0 | 0.05 | Structural | Second Panel;[2] scenarios at 0%, 1.5% and 5% | Y |
| Cohort start age (years) | 40 | 30 | 50 | Structural | Midpoint of the age band in which Medicaid beneficiaries most often use medication for OUD[60] | Y |
| Age at end of horizon (years) | 85 | | | Structural | Cycle 547 (Appendix B.1) | |
| **Modified societal perspective (not sampled; Appendix J)** | | | | | | |
| Crime, out of treatment and using, per day | 177 | 119 | 216 | Not sampled | Criminal legal costs and victims' tangible losses;[61] restated with the CPI-U[62] | Y |
| Employment probability, S2 and S3 | 0.44 | 0.4 | 0.48 | Not sampled | Medicaid enrollees with OUD[63] | N |
| Employment probability, S4 | 0.35 | 0.25 | 0.4 | Not sampled | Same source[63] | N |
| Employment probability, S5 | 0.32 | 0.26 | 0.36 | Not sampled | Same source;[63] national survey[64] | N |
| Annual earnings | 30,000 | 22,000 | 41,000 | Not sampled | Median earnings[63], restated | N |
| Non-Medicaid medical cost, S4, per year | 0 | 0 | 330 | Not sampled | No estimate exists; bounds from survey data | N |
| Non-Medicaid medical cost, S5, per year | 0 | 0 | 1,100 | Not sampled | No estimate exists | N |

Confirmed: Y, value taken from a published source that reports it; N, assumption, judgment, derivation or placeholder; Setting, a scenario switch; Derived, computed from other inputs. CPI-U indicates Consumer Price Index for All Urban Consumers; CPT, Current Procedural Terminology; IAT, ibogaine-assisted therapy; OUD, opioid use disorder; QALY, quality-adjusted life-year.

##### ***C.2 Utilities and the elicitation method***

Taking the S2 to S4 utilities from patient-reported measures and S5 from a general-population vignette study would make the contrast between S2 and S5 mix two scales that differ by 0.22 to 0.29 on the same health state. All four state utilities therefore come from one elicitation method and one set of descriptors: Table 3 of Wittenberg et al, the panel of individuals who valued the expanded-descriptor vignettes by standard gamble.[7] The remission state was valued only in that set; the range in the abstract (0.574 to 0.766) is the physical and emotional panel of the same table. The values are 0.807 (S2, remission), 0.760 (S3, stabilized treatment), 0.635 (S4, between stabilized treatment and active injection) and 0.512 (S5, active injection). The S4 value is a judgment, because the source's treatment-initiation vignettes describe early treatment burden and occasional nonopioid use, not continued opioid use.

Vignette valuations and patient-reported utilities differ systematically, and the choice moves the 20-year incremental QALYs more than most sampled parameters, so the elicitation method is a declared modeling choice. The Second Panel's preference for community valuation favors the vignette route;[2] comparability with the economic evaluation literature, most of which uses the EQ-5D, favors patient report. Three alternative sets are reported as scenarios (Table G2). The physical and emotional descriptor set gives IAT a margin over methadone of −12,320, −969 and +38,535 at 12 months, 5 years and 20 years. A patient-reported set (SF-12 and EQ-5D-3L on one scale)[65] gives −9,756, +2,756 and +31,554, and a mixed set (patient-reported S2 to S4, vignette S5) gives −14,370, −6,411 and +30,434. Only the patient-reported set turns the 5-year result positive; none changes the sign of the 12-month or 20-year result, although under either alternative set buprenorphine rather than methadone has the highest NMB at 12 months. Raising the S2 utility from 0.807 to 0.87 raises the margin to −12,155, +1,112 and +48,270 and moves the crossover with methadone to 4.7 years; IAT would tie methadone at 12 months only at an S3 utility of 0.438, and at no S2 utility up to the searched ceiling of 0.999.

A 1-week acute withdrawal disutility applies at an arm-specific level: 0.05 for methadone, with residual withdrawal only during dose titration; 0.10 for buprenorphine, whose induction requires moderate withdrawal and risks precipitated withdrawal in the fentanyl era; and 0.15 for IAT, with withdrawal before dosing followed by a 12- to 36-hour session with nausea, ataxia and residual withdrawal.[28] A further disutility of 0.30 for 3 days applies to the 2% of IAT episodes with a serious nonfatal adverse event. Applying the IAT level (0.15) to all arms moves IAT's margin over methadone by +192 at every horizon. The three acute-window disutilities are sampled (PERT; ranges in Table C1); they are an assumption informed by the patient-reported literature,[65] with no direct measurement, and the ranges are judgment bounds. Hepatitis C, overdose and infection episodes have no separate disutility; their consequences are captured on the cost side only.

##### *C.3 Confirmation status*

Thirty-one workbook inputs are flagged Confirmed = N. Twenty-five are in the Medicaid layer: IAT acute completion (no study reports it); methadone and buprenorphine induction completion; the ibogaine price; durability after 12 months and the shape of the relapse curve within the first year; abstinence after tapering; the taper fraction; the excess medical cost out of treatment and the background medical cost; the resuscitation cost per IAT death; background mortality; the four acute-window disutility inputs (methadone and buprenorphine withdrawal, and the level and duration of the adverse event disutility); the excess death per relapse; the three re-treatment inputs; the share of the IAT core cost borne by noncompleters; the weeks of OST consumed before an induction failure; and three HIV and hepatitis C inputs (the share who inject, HIV incidence and the hepatitis C cost per infection). The other six are societal inputs (Appendix J). In addition, the reduction in success after a failed re-treatment attempt is a placeholder magnitude, inert in the main results, abstinence among IAT completers is derived, and four inputs are scenario settings.

#### D. Retention and Relapse Curves

##### *D.1 Contrasts drawn from different sources*

Where two arms or two states are compared, taking each side from a different study makes the contrast between them partly a product of the sources rather than a measured quantity. The problem arises in three places, and we avoid it in each. First, utilities: all four state utilities come from one elicitation method (Appendix C.2). Second, OST retention: taking methadone and buprenorphine from different studies would make the difference in retention between them wider than either arm's single-cohort data show, so both arms and their shared shape are fitted to one cohort (Appendix D.2). Third, tapering: the number of patients who taper off OST and the relapse curve they follow are defined together, and the number comes from the cohort used for retention (Appendix E).

##### *D.2 Retention fitted to one population cohort*

Elnagdi et al followed 15,724 people who started methadone ($n = 8,515$) or buprenorphine-naloxone ($n = 7,209$) in southern Ontario between October 2016 and December 2018, defining discontinuation as 14 consecutive days without the initial OST medication, with death and switching censored.[20] For each arm they report the share discontinuing within 30 days, the quartiles of time to discontinuation and the share still in treatment at 3 years. Their curves begin at first dispensing and so include the early dropouts that the model counts separately as induction failures. We therefore divided each reported point by the model's induction completion (0.90 for methadone, 0.85 for buprenorphine) before fitting. We then fitted one Weibull shape and two 12-month values jointly by least squares on the log-cumulative-hazard scale: $k = 0.565$, with 48.7% (methadone) and 41.7% (buprenorphine) of inducted patients still in treatment at 12 months, or 43.8% and 35.4% of all starters.

**Table D1.** Retention among all starters: points reported by Elnagdi et al and values implied by the fitted curves

| Arm and reported point | Days since first dispensing | Reported | Model | Residual |
| --- | ---: | ---: | ---: | ---: |
| Methadone: 30-day discontinuation 24.6% | 30 | 0.754 | 0.755 | +0.001 |
| Methadone: 25th percentile of time to discontinuation | 32 | 0.750 | 0.750 | +0.000 |
| Methadone: median time to discontinuation | 263 | 0.500 | 0.495 | −0.005 |
| Methadone: 75th percentile of time to discontinuation | 1,015 | 0.250 | 0.250 | −0.000 |
| Methadone: still on treatment at 3 years | 1,096 | 0.234 | 0.236 | +0.002 |
| Buprenorphine/naloxone: 25th percentile of time to discontinuation | 15 | 0.750 | 0.736 | −0.014 |
| Buprenorphine/naloxone: 30-day discontinuation 32.2% | 30 | 0.678 | 0.687 | +0.009 |
| Buprenorphine/naloxone: median time to discontinuation | 114 | 0.500 | 0.540 | +0.040 |
| Buprenorphine/naloxone: 75th percentile of time to discontinuation | 665 | 0.250 | 0.249 | −0.001 |
| Buprenorphine/naloxone: still on treatment at 3 years | 1,096 | 0.188 | 0.167 | −0.021 |

Model values are retention among all starters (induction completion times retention among inducted patients). Check 62 fails if any residual exceeds 0.05.

The fitted curves reproduce every methadone point within 0.005 and every buprenorphine point within 0.040 (Table D1). The shared shape overstates buprenorphine retention between about 3 and 8 months and understates it at 3 years by 0.02. Beyond 3 years the curves are extrapolated. Check 29 tests the implied probability that a methadone patient retained at 12 months is still retained at 3 years against a band around the Elnagdi value (0.534; band 0.45 to 0.65); the model gives 0.538.

Induction completion is an assumption: sources sometimes cited for it report 24-week retention or maintenance outcomes, not completion. It is bounded below by the cohort's 30-day retention (75.4% for methadone, 67.8% for buprenorphine), since everyone retained at 30 days completed induction, and above by trial evidence (94% of inpatients randomized to buprenorphine-naloxone began it).[21] It is linked to the retention curves: retention among inducted patients is multiplied by the fitted completion (0.90 or 0.85) divided by the current value. Retention among all starters therefore stays on the fitted curve whatever completion is set or drawn, and the parameter only divides early exits between induction failure and early discontinuation.

The cohort is large, so its sampling error is negligible, and the retention ranges are proportional widths around the fitted values (weekly values 0.0106 to 0.0212; shape 0.366 to 0.792). The uncertainty that matters is transportability. Ontario dispenses methadone through community pharmacies with witnessed dosing and take-home doses, whereas US methadone is dispensed by opioid treatment programs. The cohort entered treatment early in the fentanyl era, and follow-up was censored at 31 December 2019, so the 3-year points come from early entrants only. People eligible for Ontario's public drug benefit, the closest analogue of Medicaid coverage, discontinued faster than others (adjusted hazard ratio 1.22 for methadone and 1.28 for buprenorphine). A US Medicaid population may therefore remain in treatment for less time than the cohort average, which would favor IAT, while the US program model may retain more, which would not. We made no adjustment.

##### *D.3 Weibull curves and the survival they imply*

Long-run survival in each state follows a Weibull curve, $S(t) = \exp(-(\lambda t)^k)$, passed exactly through a 12-month value. The weekly values in Table C1 do not enter the model as constant transition rates; they define the 12-month value. Compounding each weekly value over 52 weeks gives the 12-month survival $S(1)$: for IAT completers' abstinence, $(1 - 0.02122)^{52} = 0.328$, which is abstinence among all who start (0.295) divided by completion (0.90); for abstinence after tapering, $(1 - 0.0324)^{52} = 0.180$; for methadone retention, $(1 - 0.01375)^{52} = 0.487$; and for buprenorphine retention, $(1 - 0.01668)^{52} = 0.417$. For the retention curves the shape k (0.565) alone governs the curve after 12 months. The relapse curve is two-piece: within the first year $S(u) = \exp(-c\, u^{k_1})$ with $k_1 = 0.2613$ held fixed and $c = -\ln S(1)$, so the first-year shape governs only when within the year people relapse; after 12 months $S(u) = S(1) \exp(-c\,(u^{k_{tail}} - 1))$, with $k_{tail}$ derived so that $S(3)/S(1)$ equals the durability input, 0.75 in the base case ($k_{tail} = 0.209$ at the base values). The same $k_{tail}$ applies to patients who taper off OST, whose $S(1)$ is 0.180, so their implied 3-year conditional survival differs (0.64). Keeping the 12-month value, the first-year shape and durability separate keeps the 12-month point tied to data, makes the extrapolation an explicit clinical quantity that is varied on its own, and ensures that the durability input changes nothing before 12 months.

**Table D2.** Survival implied by the Weibull curves at selected times (years)

| Curve | 0.25 | 0.5 | 1 | 2 | 3 | 5 | 10 | 20 |
| --- | --- | --- | --- | --- | --- | --- | --- | --- |
| IAT completers, abstinence (weekly 0.02122; $S(1)$ 0.328; $k_1$ 0.2613; durability 0.75, $k_{tail}$ 0.209) | 0.460 | 0.394 | 0.328 | 0.275 | 0.246 | 0.210 | 0.165 | 0.124 |
| Patients who taper, abstinence (weekly 0.03239; $S(1)$ 0.180; $k_1$ 0.2613; $k_{tail}$ 0.209) | 0.303 | 0.239 | 0.180 | 0.138 | 0.116 | 0.091 | 0.062 | 0.041 |
| Methadone, retention (weekly 0.01375; $S(1)$ 0.487; k 0.565) | 0.720 | 0.615 | 0.487 | 0.345 | 0.262 | 0.167 | 0.071 | 0.020 |
| Buprenorphine, retention (weekly 0.01668; $S(1)$ 0.417; k 0.565) | 0.671 | 0.554 | 0.417 | 0.274 | 0.196 | 0.114 | 0.040 | 0.009 |

Retention curves are conditional on induction completion.

Three features matter for interpretation (Table D2). First, the curve for patients who taper loses about 70% of its entrants within 3 months, which is why the exact treatment of arrival cohorts (Appendix B.3) matters. Second, the completer curve keeps 75% of its 12-month survivors at 3 years by construction (0.246/0.328), that is, a quarter relapse over 2 years; this is the durability input, not a consequence of a fitted shape. Applying the first-year shape ($k = 0.2613$) to the whole curve would instead imply 31% relapse by year 3 at the base completer value (32.8%); this is kept as a scenario (durability 0.69). The durability target itself has no published source

(Appendix D.4). Third, the methadone curve implies that 54% of patients retained at 12 months remain at 3 years (0.262/0.487), close to the 0.534 implied by the reported points.

##### ***D.4 The shape of the relapse curve***

Durability after 12 months, the share of patients abstinent at 12 months who are still abstinent at 3 years, is set by judgment at 0.75 (range 0.50 to 0.92): about a quarter of patients abstinent at 12 months relapse over the following two years. The target is informed by general-population studies of remission from alcohol and drug use disorders (Dawson et al 2007;[25] McCabe et al 2016[26]), which report recurrence over three years ranging from under 10% among abstinent remitters to about half among those still using at low levels; the range 0.50 to 0.92 spans those figures. No published study reports how the risk of relapse changes over time among people with OUD who have stopped opioids without methadone or buprenorphine, so the parameter that matters most for the long-run result has never been estimated in a relevant population. The one published Weibull fit for a related outcome is that of Nosyk et al ($k = 0.797$)[66] to the Amsterdam Cohort Study curve of Termorshuizen et al.[67] That curve measures time to resumed frequent heroin use (twice a week or more) among drug users recruited through low-threshold harm-reduction programs, most of whom were taking methadone during the "abstinent" episode (only 16.7% were off methadone at the index visit). It is left-truncated at about 4 months and pools 1,577 episodes from 732 people as independent. Refitting to its reported endpoints gives 0.808, so the fit is sound, but the outcome is close to our S3 and S4, not to S2. As a tail shape it would imply a durability of about 0.21, below the range we consider; it is used as a first-year timing scenario and as a bounding case for the whole curve (Table G2).

A further caution applies to all of these curves. A relapse risk that falls over time in a cohort ($k < 1$) need not mean that each person's risk falls the longer they remain abstinent; the same pattern arises if people at highest risk relapse early, leaving a lower-risk group. In Termorshuizen's data, later episodes lasted longer than earlier ones ($P = .0032$). A cohort model legitimately represents the population average, but the mechanism the shape suggests, that abstinence becomes easier to sustain over time, is plausible rather than demonstrated. This is also why the sample information analysis treats the reading in which the curve after 12 months is learned only from relapses observed after month 12 as the main one (Appendix H.5).

At the low end of the durability range (0.50), IAT is behind methadone at every horizon (−15,562, −18,256 and −19,296 at 5 years, 20 years and over a lifetime); at the high end (0.92) it is ahead from 5 years (+417, +78,564 and +129,659). The thresholds for durability, the values at which IAT and methadone tie, are 0.909 at 5 years, 0.605 at 20 years and 0.587 over a lifetime (Table G3). Borrowing the OST retention shape for both pieces of the relapse curve ($k = 0.565$) reverses the 20-year and lifetime results (−29,511 and −32,786). The shape within the first year moves only the timing of first-year relapse: a constant hazard within year 1 ($k_1 = 1$) narrows the

12-month deficit from −14,470 to −8,252 and nearly closes the 5-year gap (−9), because fewer people relapse in the first weeks and less time is spent out of treatment in year 1; the Nosyk value (0.797) gives −9,584 and −1,305, and a shape of 0.4943 gives −12,069 and −3,738. No first-year shape between 0.1 and 1.0 makes IAT ahead at 5 years. In the one-way analysis the 12-month level and durability after 12 months are the parameters that reverse the 20-year result; at 5 years, where IAT is behind, the parameters whose favorable values make it ahead are listed in Appendix G.4.

##### *D.5 Abstinence after IAT: all who start, completers, completion and the observed series*

The efficacy input is 12-month continuous abstinence among all who start IAT; its base value is the pooled value of the two observational series reporting 12-month outcomes among all who started, with those not reached counted as using, 29.5% (13 of 44). Abstinence among completers is derived from it: with 90% completing acute treatment, 0.295/0.90 = 32.8% of completers remain abstinent at 12 months. The two series report 23% (7 of 30; only 14 were followed at 12 months)[68] and 43% (6 of 14, recalculated: 6 urine-negative among the 14 analyzed, with missing results counted as not abstinent; 15 were enrolled and one died during treatment).[69] Pooled, the figure is 13 of 44, or 29.5% (Wilson 95% CI, 18.2%-44.2%); the PSA prior is a Beta with this mean and the binomial standard deviation of 13 of 44 (0.0675; range 16.0% to 43.0%). A further report from one program is retrospective and self-reported and adds no independent 12-month figure among all who started.[70] A figure of 30% sometimes quoted for IAT is not a 12-month figure. Because both series report abstinence among all who start, that is the quantity entered; completion and abstinence among completers cannot be estimated separately from them. A higher value, 36.5% (0.80 × 45.6%), lies above the only direct evidence; it is kept as a scenario.

Both observed figures are point prevalence (no opioid use at the 12-month assessment), whereas the model represents continuous abstinence (survival to first relapse). Point prevalence also counts people who relapsed and stopped again, so the comparable continuous figure is lower, and even the pooled value probably favors IAT. The 5-year threshold among all who start (33.4%) lies above the pooled estimate, and the 20-year (20.7%) and lifetime (17.9%) thresholds lie below it (Table D3). At the pooled value and the $5,000 price IAT loses to methadone at 5 years (−6,108) and gains at 20 years (+32,815); at 23% it loses at 5 years (−15,937) and gains at 20 years and over a lifetime (+9,881 and +25,946); at the lower 95% limit of the pooled estimate, 18.2%, it loses at 5 and 20 years and gains slightly over a lifetime (−24,225, −9,709 and +1,550); at 43% it gains at every horizon beyond 12 months; at 36.5%, it gains at 5 years (+4,861) and 20 years (+57,797). How the two series handled loss to follow-up, and how point prevalence relates to continuous abstinence, therefore matter for the conclusion, not only for the point estimate. If abstinence after IAT ended at 12 months, so that every completer still abstinent then relapsed in the next month, methadone would remain preferred at every horizon (−14,470, −40,232, −64,219 and −69,943).

*Completion. No study reports the share of patients who complete the acute episode, so it is an assumption (0.90; range 0.75 to 0.98). Because abstinence among all who start is the input, completion only divides the people who start IAT between those who leave the episode still using (S5) and those who complete it and relapse within the year. A higher completion lowers abstinence among completers and, because durability after 12 months is a conditional quantity, leaves the curve after 12 months in the same proportion; it also charges the full episode to more patients. Over its range IAT's 5-year margin over methadone runs from −5,145 at 0.75 to −6,641 at 0.98, and its 20-year margin from +33,251 to +32,434; no value from 0.37 to 1.00 reverses the result at any horizon.*

**Table D3.** Abstinence after IAT: thresholds, scenarios at the observed values, and the effect of the OST retention fit (re-treatment excluded)

| Quantity | 12 months | 5 years | 20 years | Lifetime |
| --- | ---: | ---: | ---: | ---: |
| Thresholds: values at which IAT and methadone tie (base: all who start 29.5%; completers 32.8%; weekly value 0.02122) | | | | |
| All who start IAT, abstinent at 12 months | 68.2% | 33.4% | 20.7% | 17.9% |
| Completers abstinent at 12 months (completion 0.90) | 72.2% | 37.1% | 23.0% | 19.9% |
| Weekly relapse value among completers (change from 0.02122) | 0.00624 (-70.6%) | 0.01890 (-9.3%) | 0.02784 (+32.2%) | 0.03060 (+45.2%) |
| **Scenarios at the observed abstinence among all who start (IAT minus methadone, $)** | | | | |
| 23.3%, 7 of 30[68] (completers 25.9%) | −17,037 | −15,937 | 9,881 | +467 |
| 29.5%, pooled 13 of 44 (completers 32.8%) (BASE CASE) | −14,470 | −6,108 | +32,815 | +54,131 |
| 18.2%, lower 95% limit of the pooled estimate (completers 20.2%) | −19,275 | −24,225 | −9,709 | 1,550 |
| 44.2%, upper 95% limit (completers 49.1%) | −8,713 | +16,941 | +84,115 | +114,705 |
| 42.9%, 6 of 14[69] (completers 47.6%) | −9,222 | +14,853 | +79,684 | +109,677 |
| 36.5% (completers 40.5%) | −11,691 | +4,861 | +57,797 | +84,184 |
| **Fitting OST retention to one cohort (IAT minus methadone, $)** | | | | |
| Base case: joint fit, k 0.565, weekly values 0.01375 and 0.01668 | −14,470 | −6,108 | +32,815 | +54,131 |
| Retention from separate studies for each arm: k 0.4943, weekly values 0.013 and 0.022 | −14,500 | −9,751 | +18,002 | +35,267 |
| Fitted weekly values with a shape of 0.4943 | −14,144 | −7,731 | +23,419 | +41,849 |
| Weekly values from separate studies with the fitted shape (0.565) | −14,815 | −8,079 | +28,091 | +48,674 |
| Alternative fit on the probability scale (k 0.548) | −6,870 | −6,417 | +30,923 | +51,721 |
| Methadone-only fit to the curve after 12 months (k 0.517) | −14,295 | −7,452 | +26,027 | +45,449 |
| Reported medians entered without conditioning on induction, k 0.565 | −13,522 | −1,044 | +44,072 | +96,820 |
| The same with k 0.4943 (plan of September 2026) | −13,324 | −3,320 | +34,555 | +55,130 |

At 12 months IAT ties methadone only if 68.2% of all who start are abstinent, far above the top of the sampled range (43.0%). All values at the $5,000 ibogaine price. IAT indicates ibogaine-assisted therapy.

Fitting OST retention for both arms to the Elnagdi cohort favors IAT at long horizons, compared with taking each arm from a separate study. Under separate-study inputs the 5-year margin would be −9,751 rather than −6,108, and the 20-year margin +18,002 rather than +32,815, differences of −3,643 and −14,812. Under the fitted shape the risk of discontinuation declines less over time, so fewer methadone patients remain after the first year. Alternative fitting choices span −7,452 to −6,108 at 5 years and +26,027 to +32,815 at 20 years. Entering the reported medians without conditioning on induction would count early dropouts twice; at the fitted shape it raises the 5-year margin to −1,044. Because the single-cohort fit favors IAT, its consequences for the external validity of the methadone arm are examined in Appendix I.2.

#### E. Tapering Off OST

##### *E.1 Definitions and what the taper fraction does*

The taper fraction is the share of each exit from S3 that reaches the opioid-free state. Whenever a retained patient without illicit use stops OST, that share of the exit flow enters S2 and the rest relapses to S5. Because S3 is 78% of the retained pool (Appendix B.4), the share of all exits from OST that reach S2 is 0.78 times the parameter: 0.1479 of illicit-free exits is 11.5% of all exits. Because the source quantity is a share of all exits, the parameter and every alternative in Table E1 are stated as that share divided by 0.78.

Every entrant to S2 then follows that route's relapse curve, so the taper fraction counts entries while the 12-month abstinence after tapering determines how long entrants stay. The two must be defined together. A broad definition of a successful taper paired with the IAT completer curve (32.8% abstinent at 12 months) would overstate abstinence in the OST arms, because the people counted by a broad definition have not been shown to sustain abstinence. Both OST arms use the same taper fraction and the same relapse curve after tapering.

##### *E.2 The published sources*

We considered five published values (two from one paper) and two derived ones (Table E1). They span a tenfold range (2.5% to 26.8% of exits), or about fivefold (5.1% to 26.8%) if the definition that already requires 18 months of sustained abstinence is set aside, because they count different things as a successful taper. Thus, adopting any of them amounts to choosing a definition.

**Table E1.** Candidate values for the taper fraction ("share of exits" is the parameter times 0.78)

| Source | Parameter | Share of exits | Definition and comment |
| --- | --- | --- | --- |
| Nosyk et al,[71] taper ending at 5 mg or less | 0.066 | 5.1% | British Columbia, 1996 to 2006: 1,305 of 25,545 completed methadone episodes ended at 5 mg a day or less after a taper begun after week 12 (a lower bound); the 1,305 are 27% of the 4,917 episodes that met the taper criteria. Closest to a completed taper; denominator is episodes rather than exits. |
| Nosyk et al,[71] sustained successful taper | 0.032 | 2.5% | 646 of 25,545 episodes also had no re-entry, drug-related hospitalization or death within 18 months. Relapse is already built in, so pairing it with a relapse curve counts relapse twice; below the sampled range. |
| Judgment value | 0.100 | 7.8% | No published referent; at the end of the published range favorable to IAT. |

| Source | Parameter | Share of exits | Definition and comment |
|---|---|---|---|
| Elnagdi et al,[20] methadone (base case) | 0.1479 | 11.5% | 663 of 5,746 methadone discontinuers on 10 mg or less at last dispensing. Same cohort as retention; denominator matches the flow the parameter routes. An upper estimate: a low final dose does not establish sustained abstinence. |
| Elnagdi et al,[20] buprenorphine | 0.190 | 14.8% | 764 of 5,147 buprenorphine discontinuers at a low final dose. Scenario; the base case applies the methadone value to both arms. |
| Midpoint of Nosyk and Krebs | 0.204 | 16.0% | Mean of 5.1% and 26.8%; corresponds to no published definition. |
| Krebs et al,[72] broad transition | 0.344 | 26.8% | Monthly transition from treatment to abstinence in another model; a broad administrative definition that includes transient abstinence. |

##### *E.3 Abstinence after tapering off OST*

Patients who taper off OST have their own 12-month abstinence value rather than following the IAT completer curve. The source is Bentzley et al, who pooled five buprenorphine taper studies among all who started the taper, with success defined as opioid-negative urine 4 weeks to 6 months after the taper ended: 183 of 1,014 participants (18%), with relapse above 50% within 1 month in every study.[22] We treat the pooled figure, 0.180, as 12-month abstinence (weekly value 0.0324), with the shape shared with the completer curve. Treating a figure measured at 1 to 6 months as 12-month abstinence overstates abstinence after tapering and is therefore unfavorable to IAT, as is applying a buprenorphine-only source to both OST arms.

The pool includes abstinence supported by naltrexone after the taper. In the 4-week arm of Sigmon et al, 11 of 22 (50%) were opioid-negative at the end of the 12-week trial, about 6 weeks after the taper, while taking oral naltrexone.[73] That figure is therefore not abstinence after tapering alone. The upper end of the range is 34%, urine-verified abstinence at the 6-month follow-up, about 3 months after a 4-week taper, without naltrexone, among young people with opioid dependence (mean age 19 years);[24] the 50% is kept as a labeled scenario. The lower end, 9.6%, is Bentzley's recalculation of the second phase of Weiss et al (31 of 323 who began the taper; the trial reports 31 of 360, 8.6%), measured 8 weeks after the taper, so a 12-month figure would be lower still.[23] The value is held fixed in the probabilistic analysis, as a definitional choice rather than a sampled quantity, and varied from 0.096 to 0.34 in the one-way analysis, with 0.50 as a further scenario.

##### *E.4 Alternatives considered*

Table E2 sets out the alternatives and their results. The structural alternative keeps a shared curve (patients who taper follow the IAT completer curve); the parametric alternatives are the taper values of Table E1 with the separate curve after tapering in place.

**Table E2.** Alternatives for tapering: incremental net monetary benefit of IAT relative to methadone ($, Medicaid, re-treatment excluded) and the horizon at which IAT overtakes methadone

| Configuration | 12 months | 5 years | 20 years | Lifetime | Crossover (years) |
| --- | ---: | ---: | ---: | ---: | ---: |
| Base case: taper 0.1479 (11.5%), 18.0% abstinent 12 months after tapering | −14,470 | −6,108 | +32,815 | +54,131 | 7.0 |
| Shared curve (patients who taper at the completer value, 32.8%), taper 0.1479 | −14,695 | −7,844 | +26,732 | +45,894 | 8.0 |
| Taper 0.100 (7.8%) with the shared curve | −14,450 | −6,546 | +30,438 | +50,660 | 7.3 |
| Taper 0.066 (5.1%; Nosyk, 5 mg or less) | −6,659 | −4,843 | +35,802 | +57,740 | n/c |
| Taper 0.032 (2.5%; Nosyk, sustained success) | −14,054 | −4,335 | +37,001 | +59,189 | n/c |
| Taper 0.100 (7.8%; judgment value) | −14,297 | −5,373 | +34,551 | +56,229 | n/c |
| Taper 0.190 (14.8%; Elnagdi, buprenorphine) | −14,622 | −6,759 | +31,277 | +52,273 | n/c |
| Taper 0.204 (16.0%; Nosyk-Krebs midpoint) | −14,673 | −6,978 | +30,761 | +51,650 | n/c |
| Taper 0.344 (26.8%; Krebs) | −15,174 | −9,112 | +25,720 | +45,559 | n/c |
| Abstinence after tapering 9.6% (Weiss, as recalculated by Bentzley) | −14,319 | −5,157 | +35,580 | +57,634 | 6.6 |
| Abstinence after tapering 34% (Woody, as read from Figure 2 by Bentzley et al; upper bound) | −14,713 | −7,991 | +26,164 | +45,100 | 8.1 |
| Abstinence after tapering 50% (Sigmon, naltrexone-supported; scenario) | −14,931 | −9,975 | +17,949 | +33,245 | 9.8 |

n/c, crossover not computed for this row. Crossovers were found by bisection on the horizon setting and are the midpoint of the month in which the margin changes sign.

The Nosyk dose criterion (0.066) is closest to a completed taper but counts episode endings in administrative data, a different denominator from the model's exit flow, and is a lower bound; its sustained-success variant (0.032) already requires 18 months without re-entry and so counts relapse twice when paired with a relapse curve. These are the external values most favorable to IAT. The Elnagdi methadone value (0.1479) shares its cohort with the retention curves and its denominator with the flow the parameter routes; its weakness is that a low final dose is not sustained abstinence, which is why it is paired with a short-lived abstinence after tapering. The Krebs value (0.344) is a broad transition that includes transient abstinence; paired with any 12-month relapse curve it overstates sustained abstinence after OST, although no taper value in the range changes the sign of the result at any horizon: IAT stays behind methadone at 5 years (from −4,335 at 0.032 to −9,112 at 0.344) and ahead at 20 years (from +37,001 to +25,720). Keeping the shared curve with the Elnagdi count would credit patients who taper with the completer curve, lowering the 5-year margin to −7,844 and the 20-year margin to +26,732 and moving the crossover to 8.0 years.

##### *E.5 Thresholds and one-way results for tapering*

No taper fraction between 0.05 and 0.35 changes the sign of the result at any horizon (Table G3). Abstinence after tapering cannot turn the 5-year result positive, because a higher value lowers IAT's margin; it would reverse the 20-year and lifetime results only at about 79% and 84%, far beyond any source (9.6% to 34%). In the one-way analysis the taper fraction moves the 5-year margin from −4,605 at 0.05 to −9,211 at 0.35 (swing $4,606, rank 14 of 58). Abstinence after tapering moves it from −7,991 at 9.6% to −5,157 at 34% (swing $2,835, rank 15).

#### F. Unit Costs

##### *F.1 Price year and index*

All costs are in 2026 US dollars. Medical costs from earlier years are restated with the Bureau of Economic Analysis price index for personal consumption expenditures on health,[74] which is recommended for health spending in preference to the medical care component of the Consumer Price Index.[75] No annual value for 2026 had been published, so we applied the 2025 increase (2.43%) once more to the 2025 value, giving an index of 121.747 (2017 = 100); the first-half 2026 services index would give 0.65% more. The factor from 2017 to 2026 is 1.217. The two non-medical societal inputs (crime and earnings) are restated with the all-items Consumer Price Index for All Urban Consumers.[62] Table F1 lists every restated medical input.

**Table F1.** Medical inputs restated to 2026 US dollars

| Item | Source value ($) | Price year | Factor | 2026 value ($) |
| --- | ---: | ---: | ---: | ---: |
| Fatal overdose, medical cost | 5,462 | 2017 | 1.217 | 6,650 |
| Non-fatal overdose, one-third admitted | 4,246 | 2018 | 1.197 | 5,081 |
| S5 source: Medicaid excess cost per patient with OUD | 13,743 | 2013 | 1.288 | 17,703 |
| S5 source: Medicaid excess cost per patient with OUD, 2015 | 8,062 | 2015 | 1.257 | 10,137 |
| S5 source: Medicaid excess cost per patient with OUD, 2018 | 9,016 | 2018 | 1.197 | 10,788 |
| S5 cross-check: excess OUD health care cost out of treatment | 7,176 | 2019 | 1.179 | 8,462 |
| S5 cross-check: hospital and ED gap, current use vs on medication | 9,738 | 2024 | 1.049 | 10,216 |
| HIV lifetime cost, base | 326,411 | 2019 | 1.179 | 384,899 |
| HIV lifetime cost, high | 420,285 | 2019 | 1.179 | 495,594 |
| HIV lifetime cost, low | 208,925 | 2012 | 1.304 | 272,410 |
| HCV untreated minus treated remaining-lifetime cost | 89,762 | 2022 | 1.104 | 99,117 |
| Monitored day: MS-DRG 310, not admitted through the emergency department, per day | 2,383 | 2023 | 1.076 | 2,564 |
| Serious adverse event: MS-DRGs 308-310, Medicaid, per stay | 11,159 | 2023 | 1.076 | 12,010 |
| Relapse: one acute visit for an opioid-related disorder, Medicaid | 1,407 | 2023 | 1.076 | 1,514 |

The nonfatal overdose source value is the one-third-admitted weighted cost described in Appendix F.6. Values used in the model are rounded (for example, $5,080 and $6,650 for the overdose costs).

##### *F.2 IAT episode costs*

A completed IAT episode costs $15,120: a $13,020 core plus $2,100 of post-discharge counseling (21 sessions) charged to completers only. The core comprises the ibogaine course ($5,000; Appendix F.7 explains the assumption, since no regulated US price exists; all-in program prices in Mexico run from $8,400 to $30,000), a pretreatment cardiac and metabolic workup ($520), 2.5 cardiac-monitored inpatient days at $2,564 a day ($6,410), physician supervision ($850), and expected care for serious adverse events at a 2% event rate and $12,010 per event ($240). The adverse event rate refers to events requiring escalation beyond protocol monitoring (an arrhythmia needing intervention); the cost of routine management of the QT interval is included in the monitored days. We assumed that patients who do not complete acute treatment incur half the core cost ($6,510) and no counseling. The monitored-day line and the drug are the two largest lines in the episode; the eventual regulated form of monitoring is unsettled, so its intensity is examined as a scenario (Appendix G.5), and the price is examined by scenario and threshold (Appendix F.7). At $1,000 a course, IAT's margin over methadone would be −10,669, −2,308, +36,615 and +57,931 at the four horizons; at $10,000 it is −19,220, −10,858, +28,064 and +49,381, and at $18,000 −26,820, −18,458, +20,464 and +41,780.

The costs of a monitored day and of a serious adverse event are mean hospital costs from HCUPnet, 2023 National Inpatient Sample:[32] total charges converted with hospital-specific cost-to-charge ratios, facility costs only (physician fees are excluded, so they do not overlap the physician line), restated to 2026 with a factor of 1.076 (Table F1). Hospital cost stands in for the Medicaid payment. The monitored day is the cost per day of stays for cardiac arrhythmia and conduction disorders without complications (MS-DRG 310) that were not admitted through the emergency department: $5,242 per stay over a mean of 2.2 days, or $2,383 a day (28,525 stays, all payers). These are mostly planned admissions for continuous telemetry, for example to start a drug that prolongs the QT interval, the closest available analog to a planned monitored IAT admission. The low value, $1,969, is the cost per day of a Medicaid withdrawal-management stay (MS-DRG 897, $7,683 over 4.2 days), a less intensive level of care; the high value, $3,962, is the cost per day of all Medicaid stays in MS-DRG 310 ($6,994 over 1.9 days), most of which are admitted through the emergency department and carry its costs. HCUPnet does not cross payer with admission source; Medicaid stays in this group cost 12.5% more per stay than stays for all payers. A serious adverse event is costed as a Medicaid admission for cardiac arrhythmia (MS-DRGs 308-310, weighted by discharges): $11,159 per stay in 2023 and $12,010 in 2026 (range, $7,527 for a stay without complications to $19,111 for Medicaid stays with a principal diagnosis of cardiac dysrhythmia, which include procedures). Because the event occurs during the IAT stay, a full admission may overstate its added cost, which is unfavorable to IAT.

##### *F.3 Maintenance costs*

Methadone maintenance costs $7,904 a year, from an opioid treatment program bundle of $152 a week. The bundle is based on the California Drug Medi-Cal fee schedule (methadone dosing at $16.20 a day plus counseling, placing the bundle in the $120 to $155 a week range; this is the fiscal year 2022-2023 statewide rate, and county fee schedules apply from fiscal year 2023-2024)[33] and bounded above by the Medicare national rate for opioid treatment programs of $277.29 a week for 2026.[34]

Buprenorphine maintenance costs $4,100 a year, built on the same fee schedule as a year of office-based care of middle intensity: medication (generic buprenorphine-naloxone 8/2 mg at 16 mg a day, $0.67 per tablet at the June 2026 national average acquisition cost, about $490 a year),[35] prescriber visits (about 14, about $1,650), behavioral counseling (about $1,150) and drug testing (about $810). Only the medication cost is tied to a published price to the dollar. The three service components are representative of Medi-Cal fee-for-service rates: prescriber visits at the rates for established-patient office visits (CPT 99213 and 99214),[76] counseling at the Drug Medi-Cal outpatient rates,[77] and presumptive drug testing (CPT 80307) at the Medi-Cal clinical laboratory rate.[78] The range ($2,900 to $6,000) reflects the intensity of visits, counseling and testing rather than drug price: at Medicaid acquisition cost the medication is under 15% of the annual total. The National Institute on Drug Abuse's commonly cited figure, $115 a week (about $5,980 a year), is near the top of the range.[79] Neither buprenorphine cost affects the comparison of IAT with methadone.

##### *F.4 Standing medical costs*

*Excess medical cost out of treatment, $10,000 per person-year (range, $3,000-$20,000; PERT; not confirmed).* This is the excess Medicaid-paid medical spending of a person-year out of treatment and using (S5), relative to abstinence (S2) and OST (S3 and S4), which are assigned none. It excludes care the model counts separately: treatment for OUD, overdose care, acute care at relapse, the lifetime cost of new HIV and hepatitis C infections (Appendix F.5) and routine care for everyone alive (the background cost below).

A higher value, $45,000, was considered and rejected for three reasons. It came from a difference between relapse and abstinence in a California model, but the figures ($429 and $3,395 a month) are the lower and upper bounds of a one-way sensitivity analysis of health resource use in abstinence in that model's supplement, not a measured difference.[72] The workbook described it as linked California data, but the linked records in that study cover treatment and criminal justice only, so its health costs came from published literature. And $45,000 plus the $7,500 background cost is $52,500 per person-year out of treatment before any overdose or relapse care, about three times Medicaid's total spending on an enrollee with OUD (roughly $17,000 to $18,000 in 2026 dollars, implied by an excess of $8,062 to $9,016 at about 2.5 times matched controls).[37]

The evidence comes in three kinds, none of which measures exactly this quantity. Medicaid burden studies compare people with OUD with matched enrollees without OUD, mixing treatment statuses and including treatment and overdose care: Florence et al report an excess of $13,743 per patient in the 12 months after diagnosis (95% CI, $12,341-$15,145; 2013 dollars), or $17,700 in 2026 dollars,[36] and the Society of Actuaries reports $8,062 (2015) to $9,016 (2018), or $10,100 to $10,800 in 2026 dollars, of which physical health care is about 80% to 85% (Figures 9 and 7 of that report).[37] Comparisons of treated and untreated people within OUD in Medicaid show gaps of only a few thousand dollars a year: in Vermont Medicaid, $412 in general health care and $2,409 when OUD treatment is excluded; in a Maryland Medicaid managed-care plan, $4,554 in total and $2,609 in inpatient spending.[80] There are no US cost data for medication-free remission.

We derived the value in steps. Starting from the Medicaid burden figures ($10,100 to $17,700), we removed treatment for substance use disorder and medication (about 9% of the excess), removed overdose care counted elsewhere (about $550 per person-year out of treatment at the model's rates), removed part of the acute care concentrated around diagnosis (multiplying by 0.67 to 1.0, a judgment), and allowed untreated users to cost more than the mixed-status average (multiplying by 1.0 to 1.3, a judgment). The result, about $6,000 to $20,000, is centered near $10,000. Two cross-checks agree. Fairley et al use an excess of $7,176 a year out of treatment (2019 dollars, about $8,500 in 2026 dollars), set in-treatment time at $5,748, about 80% of that, and abstinence at $0.[38] The cost inputs of the Tennessee ibogaine model, taken from Ronquest et al, imply a gap of about $9,700 a year in inpatient and emergency payments between current use off medication and use on medication (2024 dollars), about $10,200 in 2026 dollars.[11,39] The low value of the range ($3,000) is the treated-untreated gap; the high value ($20,000) is the top of the derived range, close to the upper 95% limit of the Florence estimate ($19,500 in 2026 dollars).

One value stands for two gaps, because S2, S3 and S4 are all assigned no excess: about $10,000 between S5 and abstinence, if remission costs about the same as having no OUD, and about $3,000 between S5 and OST. The base case takes the first reading for both gaps, so it probably overstates the gap between S5 and OST by about $7,000. Two scenarios bound the choice. The low value ($3,000) takes the second reading for both gaps, and a standing cost of $7,000 on OST gives each gap its own reading. Relative to both, the base case is less favorable to IAT at 12 months and 5 years and lies between them at 20 years (Table F2).

*Background medical cost, $7,500 per person-year (range, $4,000-$12,000; PERT; not confirmed).* This applies to every living person in every state and arm, so that life-years gained incur the medical costs unrelated to OUD that a Medicaid payer would incur for a surviving enrollee, as the Second Panel recommends for future unrelated costs.[40] The value is a Medicaid per-enrollee spending figure for nonelderly adults and should be tied to a named series and, ideally, made age-dependent. Because it is common to all arms it changes increments only through differences in survival: its effect on IAT's margin over methadone is +15 at 12 months, +127 at 5 years, −12 at 20 years and −692 over a lifetime.

*Why both.* A standing cost charged only to the untreated state credits the treatment that produces more abstinence with avoided spending but never charges it for the added years of life over which ordinary spending continues. Pairing the S5 cost with a cost for everyone alive makes the treatment of medical use two-sided. The two pull in opposite directions by horizon: removing both moves the 12-month margin toward IAT (from −14,470 to −12,414) and the 20-year margin against it (from +32,815 to +29,212).

*Person-year arithmetic.* The effect of the S5 cost on IAT's margin equals minus the difference in discounted person-years out of treatment between the arms times the annual cost. Comparing the "S5 cost only" and "neither" scenarios gives effects of −2,070, −3,326, +3,614 and +7,042 at the four horizons; dividing by $10,000, the difference in discounted S5 person-years (IAT minus methadone) is −0.207, −0.333, +0.361 and +0.704. It is positive in the first years because IAT's noncompleters and early relapsers spend the first year out of treatment while methadone patients are retained, and negative later because IAT's abstinent patients spend less time in S5 than methadone dropouts. This change of sign is why the S5 cost moves the 12-month and 5-year results against IAT and favors it only at long horizons, a result that may seem surprising for a cost one might expect to favor the treatment that produces abstinence.

*Standing cost on OST (scenario; base $0).* The base case keeps OST time at $0, the same as abstinence, because no US data measure spending in medication-free remission. A $7,000 scenario (the S5 value less the treated-untreated gap; Fairley et al charge in-treatment time 80% of the out-of-treatment excess) raises IAT's margin over methadone to −10,435, +4,361, +47,446 and +69,095 and moves the crossover to 3.9 years. At 12 months no standing cost on OST up to $20,000 a year, twice the S5 excess itself, closes the gap; at 5 years the tie is at about $4,084 a year. The setting is a structural assumption rather than a measured parameter, so it is varied by scenario only.

**Table F2.** Standing medical cost scenarios: incremental net monetary benefit of IAT relative to methadone ($, Medicaid, re-treatment excluded)

| Scenario | 12 months | 5 years | 20 years | Lifetime |
| --- | ---: | ---: | ---: | ---: |
| S5 cost $0 | −12,399 | −2,782 | +29,201 | +47,089 |
| S5 cost $3,000 (low value: the treated-untreated gap) | −13,020 | −3,780 | +30,285 | +49,201 |
| S5 cost $5,000 | −13,434 | −4,445 | +31,008 | +50,610 |
| S5 cost $8,500 (Fairley et al, restated) | −14,159 | −5,609 | +32,273 | +53,074 |
| S5 cost $10,000 (base case) | −14,470 | −6,108 | +32,815 | +54,131 |
| S5 cost $15,000 | −15,505 | −7,771 | +34,622 | +57,652 |
| S5 cost $20,000 (high value) | −16,540 | −9,434 | +36,428 | +61,173 |
| S5 cost $32,000 | −19,024 | −13,425 | +40,765 | +69,623 |
| S5 cost $45,000 (rejected value) | −21,715 | −17,748 | +45,463 | +78,777 |
| Neither standing cost (S5 $0; background $0) | −12,414 | −2,909 | +29,212 | +47,781 |
| S5 cost only (background $0) | −6,970 | +9,138 | +32,826 | +54,823 |
| Both at their upper values (S5 $20,000; background $12,000) | −16,531 | −9,358 | +36,421 | +60,757 |
| Standing cost on OST $3,000 | −12,740 | −1,621 | +39,085 | +60,544 |
| Standing cost on OST $7,000 | −10,435 | +4,361 | +47,446 | +69,095 |

| Scenario | 12 months | 5 years | 20 years | Lifetime |
| --- | ---: | ---: | ---: | ---: |
| Fairley structure: S5 $8,500, OST time $6,800, abstinence $0 | −10,239 | +4,561 | +46,486 | +96,820 |

*Limitation.* The model's treatment of medical use is deliberately coarse, in both directions. It counts overdoses, relapse care, infections and two standing costs; it does not model the other harms of injecting use (endocarditis, sepsis, skin and soft-tissue infections) from the bottom up. Unplanned care spending falls after medication for OUD is started while outpatient spending rises, so the net direction is uncertain. On the utility side, the vignette states describe health states rather than events, so overdose and infection episodes have no separate disutility. Neither omission is decisive: no standing cost scenario in Table F2 changes the sign of the 20-year or lifetime result (the $7,000 standing cost on OST and the Fairley structure, which charge OST time, do turn the 5-year result positive), and the S5 utility cannot reverse the result at any horizon in the one-way analysis.

##### *F.5 HIV and hepatitis C infections*

New HIV and hepatitis C infections are charged in the Medicaid layer, because care for enrollees with these infections is mostly Medicaid-paid. The cost per person-year out of treatment is the share of people with OUD who inject, times new infections per 100 person-years of injecting divided by 100, times the lifetime cost per infection (Table F3).

**Table F3.** HIV and hepatitis C inputs

| Input | Base | Range | Source and comment |
| --- | --- | --- | --- |
| Share of people with OUD out of treatment who inject | 0.40 | 0.25-0.55 | 52.2% of treatment admissions for heroin or synthetic opioids (2021);[45] 58.2% of adults with heroin use disorder;[46] 0.253 of all people with OUD in another model.[38] Judgment informed by these estimates |
| HIV infections per 100 person-years of injecting | 0.10 | 0.04-0.9 | About 2,600 infections a year attributed to injection plus 1,300 to male-to-male sex and injection (2021),[47] over 3.69 million people who injected in the past year,[48] giving 0.07 to 0.11; high value from cohort studies in the Americas[49] |
| Lifetime HIV medical cost per infection | $384,900 | $272,400-$495,600 | Least favorable scenario of Bingham et al (later diagnosis, more dropout from care), $326,411 in 2019; high value their base case, $420,285;[50] low value a net cost at age 40, $208,925 in 2012, interpolated between the reported values at age 35 ($229,800) and age 55 ($146,300)[51] |
| Hepatitis C infections per 100 person-years of injecting | 6.1 | 0.8-14 | About 224,700 new US infections a year attributable to injecting,[52] over 3.69 million injectors;[48] a second route gives 7.0 (12.4 per 100 among susceptible injectors in 2015 to 2021 times the 56% not currently infected, from the 43.7% RNA prevalence that Hall et al adopt from a published meta-analysis)[52,53] |
| Hepatitis C medical cost per new infection | $19,400 | $3,800-$33,600 | Derived: 63% become chronic;[54] 80% are treated with a direct-acting antiviral at about $14,000 net plus $1,000 monitoring, after a 3-year delay; the untreated 20% incur $99,100, the untreated-minus-treated difference in remaining-lifetime cost for the non-cirrhotic stage ($89,762 in 2022 dollars).[55] The weakest input of the set |

| Input | Base | Range | Source and comment |
| --- | --- | --- | --- |
| Risk ratio for HIV on OST | 0.46 | 0.32-0.67 | Meta-analysis;[56] applied to all OST time (S3 and S4) |
| Risk ratio for hepatitis C on OST | 0.50 | 0.40-0.63 | Meta-analysis[57] |

For HIV, 0.40 × 0.10/100 × $384,900 = $154 per person-year out of treatment; for hepatitis C, 0.40 × 6.1/100 × $19,400 = $473; the total is $627. On OST the two components are multiplied by their risk ratios: 0.46 × $153.96 + 0.50 × $473.36 = $307.50, or about $308, per person-year. Each new infection is charged its full lifetime cost, discounted to the time of infection, in the cycle in which it occurs. Short horizons therefore include care that would be delivered later: at 12 months the term is $343, $431 and $456 per person in the IAT, methadone and buprenorphine arms. Over the four horizons the term adds +47, +251, +869 and +1,099 to IAT's margin over methadone. With every input at its low value the margin is −6,353 at 5 years; with every input at its high value it is −3,140; with HIV incidence from cohort studies it is −5,670.

Four simplifications apply. The lifetime costs include their sources' 3% discounting to the time of infection, so neither the undiscounted 12-month horizon nor the discount rate scenarios change that built-in rate. One lifetime cost per infection is applied at every age, although the cohort ages from 40. Infections have costs only, with no QALY or survival effect, which is slightly unfavorable to IAT, since IAT averts infections. And the HIV incidence is an average across all injectors applied to time out of treatment, which slightly understates it. The burden studies behind the S5 cost include care for existing infections while people are out of treatment, whereas this term counts the lifetime cost of new infections; both are kept, and the overlap is disclosed.

##### *F.6 Event costs*

Event costs apply in every arm whenever the event occurs: $1,514 per relapse episode,[32] $5,080 per medically attended nonfatal overdose, $6,650 per fatal overdose and $12,000 per IAT treatment-related death (a convention bounded by the costs of advanced cardiac life support and intensive care). The one-time excess deaths after exit and relapse are costed at the fatal overdose rate. The fatal overdose cost is the medical cost of $5,462 in 2017 dollars[43,44] restated to 2026. The nonfatal overdose cost is derived: a hospital network analysis (647 hospitals, 12 months to October 2018) reports $504 per overdose patient treated and released from the emergency department and $11,731 per admitted patient;[41] weighting at one-third admitted and restating gives $5,080. The admitted share is a judgment. That hospital sample was 53% admitted (about $7,700 in 2026 dollars), but the model counts any medically attended overdose, including encounters with emergency medical services without transport, so a hospital case mix overstates the admitted share; the range ($2,000-$26,000) spans both. The direction of this input depends on the horizon: IAT has more time out of treatment early and less later (Appendix F.4), so a higher value moves the 12-month margin against IAT (−14,412 to −14,859 across the range) and the 20-year margin toward it (+32,718 to +33,469). The ratio of nonfatal to fatal overdoses, 7 (range, 4-15), comes from Massachusetts linked data (about 9:1 on average over 2013 to 2021 and about 6:1 by 2021, in the fentanyl era) and is paired with the cost of any medically attended event for consistency.[42]

The relapse cost is the expected hospital cost of one acute visit for an opioid-related disorder among Medicaid enrollees in 2023 (principal diagnosis in the CCSR category for opioid-related disorders; overdoses are coded as poisonings and costed separately). Of these emergency department visits, 88.0% ended in treatment and release, at a mean hospital cost of $621 (Nationwide Emergency Department Sample), and 12.0% in admission, costed at the mean Medicaid inpatient stay for the same category, $7,158 (National Inpatient Sample; it includes emergency department costs for stays admitted through it):[32] $1,407 in 2023 and $1,514 in 2026 (range, $668 if no visit led to admission to $7,704 if every visit did). The model assumes one acute visit per relapse; the unit cost is sourced, the number of visits per relapse is not.

##### ***F.7 Threshold arithmetic for the ibogaine price***

The $5,000 price is an assumption. It lies between a price near manufacturing cost that a public or nonprofit sponsor might charge (about $1,000) and the prices expected for branded psychedelic medicines: Compass Pathways has told investors that it expects to price psilocybin (COMP360) at $50,000 to $65,000 a year for about three administrations, or roughly $17,000 to $22,000 per administration.[29] We placed the value toward the lower end because Medicaid pays net of statutory rebates of at least 23.1% of the average manufacturer price.[30] The price is not sampled in the probabilistic analysis: it is a quantity a payer and a manufacturer set, not an uncertainty that research can resolve, so the uncertainty analysis would otherwise be dominated by a parameter about which no study could inform the decision. It is varied in the one-way analysis ($1,000 to $18,000), by scenario ($0, $1,000, $10,000 and $18,000) and by threshold. Every IAT episode is charged the drug: completers (0.90) in full and noncompleters (0.10) at half the core cost, so the exposure is $0.90 + 0.5 \times 0.10 = 0.95$ courses per patient, charged at time zero and therefore undiscounted; allowing for the 0.05% who die during the episode, each $1,000 of price moves IAT's margin by $950 at every horizon. The price at which IAT's margin over methadone reaches zero is thus $P^* = \$5,000 + \Delta NMB/0.95$. At 20 years this is $\$5,000 + 32,815/0.95 = \$40,569$, and over a lifetime $\$5,000 + 54,131/0.95 = \$63,004$; the thresholds solved numerically by the model are $39,541 and $61,978, which confirms the arithmetic to within the precision of the bisection. At 12 months and 5 years IAT is behind methadone at every price, including zero (−9,719 and −1,358), so no threshold exists at those horizons: the 5-year result is not a price result. The crossover against methadone is 5.8 years at $1,000, 7.0 at $5,000, 8.6 at $10,000 and 11.3 at $18,000.

### G. Uncertainty, Scenarios and Further Results

#### *G.1 Probabilistic sensitivity analysis*

Forty-seven parameters are sampled (Table C1: every row marked Beta or PERT). For each of 5,000 draws we overwrote the workbook's input cells and recalculated the entire workbook once, at the 12-month setting; because the trace does not depend on the horizon setting, one recalculation per draw yields all three horizons (Appendix B.3). The seven HIV and hepatitis C inputs were drawn by Latin hypercube sampling: each input's range was divided into 5,000 strata of equal probability with one draw per stratum (Kolmogorov-Smirnov $P = 1.0$ for all seven; largest correlation between them 0.031). Induction completion is sampled but, because it is linked to the retention curves (Appendix D.2), it does not move retention among all starters; likewise, abstinence among completers is computed in every draw from the drawn abstinence among all who start and the drawn completion, and the tail shape of the relapse curve from the drawn durability and the drawn 12-month level. Durability after 12 months is sampled from a PERT on 0.50 to 0.92; the retention shape from 0.366 to 0.792, a range that spans every alternative fitting choice. The shape within the first year, the ibogaine price (a decision variable; Appendix F.7), background mortality, abstinence after tapering, the adverse event disutility and the re-treatment inputs are not sampled. The main analysis excludes re-treatment; a second run of the same 5,000 draws allows it, with re-entry at 10% a year from 12 months. Six further runs of 2,500 draws each re-center or re-width the priors of the two parameters that drive the long-horizon result (Appendix H.9).

**Table G1.** Probabilistic results (5,000 draws, Medicaid perspective; re-treatment excluded unless stated)

| Quantity | Value |
| --- | --- |
| **12 months** | |
| Mean cost (IAT / methadone / buprenorphine) | $31,387 / $18,743 / $16,701 |
| Mean QALYs | 0.6164 / 0.6397 / 0.6210 |
| Probability of the highest NMB at $100,000/QALY | 0.0% / 45.0% / 55.0% |
| IAT minus methadone: mean; median; 95% interval; probability above 0 | −$14,974; −$14,904; −$22,466 to −$7,640; 0.0% |
| IAT minus buprenorphine: mean; median; 95% interval; probability above 0 | −$15,153; −$15,082; −$21,940 to −$8,066; 0.0% |
| EVPI per person at $100,000/QALY | $636 |
| **5 years** | |
| Mean cost (IAT / methadone / buprenorphine) | $91,169 / $85,592 / $80,916 |
| Mean QALYs | 2.6425 / 2.6578 / 2.5760 |
| Probability of the highest NMB at $100,000/QALY | 24.7% / 50.5% / 24.8% |
| IAT minus methadone: mean; median; 95% interval; probability above 0 | −$7,106; −$7,236; −$34,321 to +$20,868; 30.7% |
| IAT minus buprenorphine: mean; median; 95% interval; probability above 0 | −$3,594; −$3,881; −$27,938 to +$22,959; 37.6% |
| EVPI per person at $100,000/QALY | $3,959 |
| **20 years** | |

| Quantity | Value |
| --- | --- |
| Mean cost (IAT / methadone / buprenorphine) | $243,481 / $251,145 / $244,277 |
| Mean QALYs | 7.3734 / 7.1749 / 6.9877 |
| Probability of the highest NMB at $100,000/QALY | 74.9% / 20.4% / 4.6% |
| IAT minus methadone: mean; median; 95% interval; probability above 0 | +$27,511; +$25,715; −$43,305 to +$106,582; 77.2% |
| IAT minus buprenorphine: mean; median; 95% interval; probability above 0 | +$39,367; +$36,947; −$21,334 to +$114,363; 88.3% |
| EVPI per person at $100,000/QALY | $5,245 |
| **Re-treatment allowed (re-entry at 10% a year from 12 months)** | |
| 12 months: probability of the highest NMB; IAT minus methadone, mean and 95% interval; EVPI | 0.0% / 45.0% / 55.0%; −$14,974 (−$22,466 to −$7,640); $636 |
| 5 years: probability of the highest NMB; IAT minus methadone, mean and 95% interval; EVPI | 24.0% / 47.0% / 29.1%; −$6,508 (−$32,466 to +$20,598); $4,293 |
| 20 years: probability of the highest NMB; IAT minus methadone, mean and 95% interval; EVPI | 72.7% / 17.8% / 9.5%; +$26,978 (−$34,497 to +$99,101); $5,007 |

NMB indicates net monetary benefit; QALY, quality-adjusted life-year; EVPI, expected value of perfect information. Differences are IAT minus comparator at $100,000/QALY. Probabilities of the highest NMB are for IAT / methadone / buprenorphine.

With re-treatment allowed, IAT has the highest NMB in 0.0% of draws at 12 months, 24.0% at 5 years and 72.7% at 20 years, against 0.0%, 24.7% and 74.9% with re-treatment excluded. The mean incremental NMB of IAT relative to methadone is −$14,974 at 12 months, −$6,508 at 5 years (95% uncertainty interval, −$32,466 to +$20,598) and +$26,978 at 20 years (−$34,497 to +$99,101), and EVPI is $636, $4,293 and $5,007 per person. Allowing re-treatment therefore leaves the probabilistic conclusions unchanged (Table G1). At 5 years the mean of the draws, like the point estimate, favors methadone: IAT costs more in 91% of draws and yields fewer QALYs in 56%.

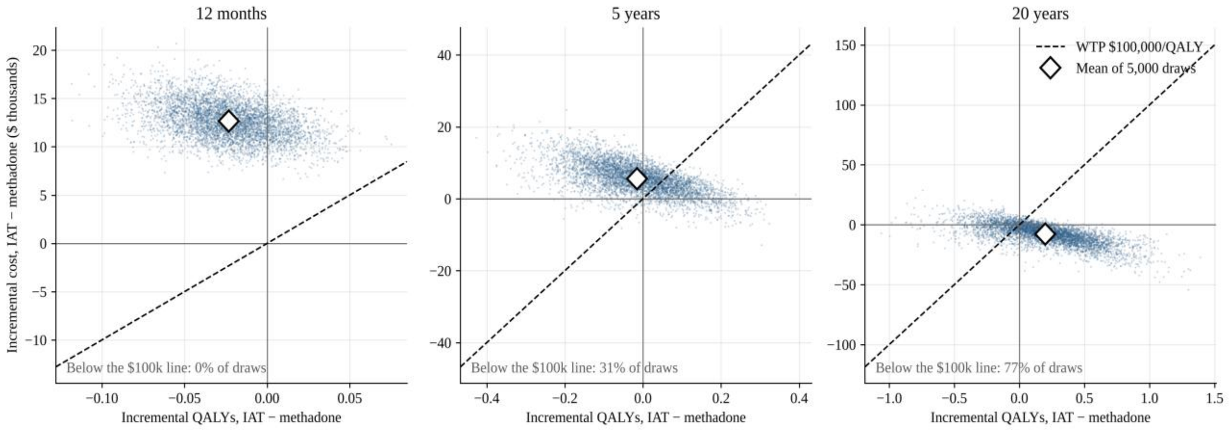


**Figure G1.** Incremental cost-effectiveness plane, IAT relative to methadone, at 12 months, 5 years and 20 years (5,000 draws, re-treatment excluded). Dashed line: willingness to pay $100,000/QALY; draws below it favor IAT. Diamond: mean of the draws.

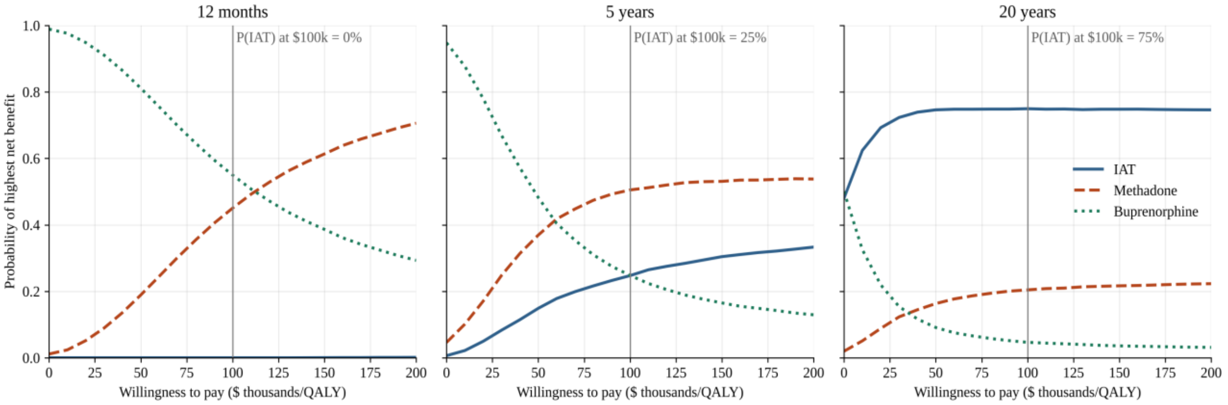


**Figure G2.** Cost-effectiveness acceptability curves: probability that each arm has the highest net monetary benefit, by willingness to pay (5,000 draws, re-treatment excluded).

Some calibration and plausibility checks fail in a share of draws by design, because the sampled ranges are wider than the calibration targets in order to represent transportability: check 29 (3-year methadone retention band) in 1,404 draws, check 43 (overdose deaths below all-cause mortality) in 59, and check 62 (residuals of the retention fit within 0.05) in 4,527. Check 11 (cost of the IAT episode excluding the drug, within $7,000 to $12,000) fails in 549 draws. The counts are identical with re-treatment allowed. Check 49 fails in every draw because the analysis writes sampled values into the column that check monitors. No accounting or structural check failed in any draw.

##### *G.2 Scenario analyses*

Table G2 collects the scenarios, each a full recalculation. The discount rate scenarios change the size of the long-horizon margins but not their sign: a lower rate raises them, because IAT's advantage accrues late. The bound in which abstinence after IAT ends at 12 months leaves methadone preferred at every horizon. In the base case IAT is behind methadone at 12 months and 5 years and ahead at 20 years and over a lifetime. The scenarios that reverse the 20-year result are durability after 12 months at the low end of its range (0.50), the bounding shape applied to the whole curve ($k = 0.797$), the borrowed retention shape, abstinence among all who start at the lower 95% limit of the pooled estimate (18.2%), and the asymmetric re-treatment case in which IAT patients are never re-treated. The scenarios that turn the 5-year result positive are efficacy of 36.5% or higher, durability of 0.92, a constant first-year hazard ($k_1 = 1$), the alternative utility sets and the S2 utility of 0.87, the standing cost on OST and the Fairley structure, retention taken from separate studies and the 24-hour monitoring tier. The re-treatment scenarios are discussed in Appendix G.7 and the treatment-expansion scenario in Appendix G.10.

**Table G2.** Scenario analyses: incremental net monetary benefit of IAT relative to methadone unless stated ($, Medicaid perspective, $100,000/QALY, re-treatment excluded)

| Scenario | 12 months | 5 years | 20 years | Lifetime |
| --- | ---: | ---: | ---: | ---: |
| **Utilities** | | | | |

| Scenario | 12 months | 5 years | 20 years | Lifetime |
|---|---:|---:|---:|---:|
| Base case | −14,470 | −6,108 | +32,815 | +54,131 |
| Physical and emotional descriptors (S2 0.85; S3 0.766; S4 0.670; S5 0.574) | −12,320 | −969 | +38,535 | +59,735 |
| Patient-reported set (SF-12 and EQ-5D-3L on one scale) | −9,756 | +2,756 | +31,554 | +47,257 |
| Mixed set (patient-reported S2 to S4, vignette S5) | −7,021 | −6,411 | +30,434 | +80,562 |
| S2 utility 0.87 | −12,155 | +1,112 | +48,270 | +72,616 |
| Relapse curve: durability after 12 months (base 0.75) and shape within the first year (base $k_1$ = 0.2613) | | | | |
| Durability 0.50 (low end of range) | −14,470 | −15,562 | −18,256 | −19,296 |
| Durability 0.69 (first-year shape applied to the whole curve) | −14,470 | −8,384 | +18,419 | +31,738 |
| Durability 0.77 | −14,470 | −5,342 | +37,885 | +62,228 |
| Durability 0.92 (high end of range) | −14,470 | +417 | +78,564 | +129,659 |
| First-year shape $k_1$ = 0.171 (lower end) | −15,511 | −7,141 | +31,706 | +52,985 |
| First-year shape $k_1$ = 0.5 | −12,016 | −3,686 | +35,409 | +56,814 |
| First-year shape $k_1$ = 1 (constant hazard within year 1) | −8,252 | −9 | +39,338 | +60,875 |
| Published bounding fit applied to the whole curve, k = 0.797 (Nosyk) | −9,584 | −1,305 | +37,955 | +59,445 |
| OST retention shape applied to the whole curve, k = 0.565 | −11,428 | −16,857 | −29,511 | −32,786 |
| Shape k = 0.4943 applied to the whole curve | −12,069 | −3,738 | +35,353 | +56,756 |
| **Abstinence after IAT among all who start (observed values; Appendix D.5)** | | | | |
| 23.3% (Brown and Alper) | −17,037 | −15,937 | 9,881 | +467 |
| 29.5% (pooled; base case) | −14,470 | −6,108 | +32,815 | +54,131 |
| 18.2% (lower 95% limit) | −19,275 | −24,225 | −9,709 | 1,550 |
| 44.2% (upper 95% limit) | −8,713 | +16,941 | +84,115 | +114,705 |
| 42.9% (Noller et al) | −9,222 | +14,853 | +79,684 | +109,677 |
| 36.5% | −11,691 | +4,861 | +57,797 | +84,184 |
| Abstinence after IAT ends at 12 months (bound) | −14,470 | −40,232 | −64,219 | −69,943 |
| IAT acute completion, abstinence among all who start held at 29.5% (Appendix D.5) | | | | |
| Completion 0.75 | −13,611 | −5,145 | +33,251 | +53,718 |
| Completion 0.80 | −13,889 | −5,461 | +33,160 | +53,974 |
| Completion 0.98 | −14,955 | −6,641 | +32,434 | +54,032 |
| **Tapering (Appendix E)** | | | | |
| Taper 0.066 (5.1% of exits) | −6,659 | −4,843 | +35,802 | +57,740 |
| Taper 0.032 (2.5%) | −14,054 | −4,335 | +37,001 | +59,189 |
| Taper 0.100 (7.8%) | −14,297 | −5,373 | +34,551 | +56,229 |
| Taper 0.190 (14.8%) | −14,622 | −6,759 | +31,277 | +52,273 |
| Taper 0.204 (16.0%) | −14,673 | −6,978 | +30,761 | +51,650 |
| Taper 0.344 (26.8%) | −15,174 | −9,112 | +25,720 | +45,559 |
| Abstinence after tapering 9.6% | −14,319 | −5,157 | +35,580 | +57,634 |
| Abstinence after tapering 34% | −14,713 | −7,991 | +26,164 | +45,100 |
| Abstinence after tapering 50% (naltrexone-supported) | −14,931 | −9,975 | +17,949 | +33,245 |
| Shared curve (patients who taper at 32.8%) | −14,695 | −7,844 | +26,732 | +45,894 |
| Taper 7.8% with the shared curve | −14,450 | −6,546 | +30,438 | +50,660 |
| **Illicit use on OST and mortality strata** | | | | |
| S4 share 0.11 | −15,260 | −8,365 | +29,320 | +50,414 |
| S4 share 0.34 | −13,607 | −3,646 | +36,627 | +58,185 |

| Scenario | 12 months | 5 years | 20 years | Lifetime |
|---|---:|---:|---:|---:|
| S4 share 0.35 (analysis plan's value) | −13,535 | −3,441 | +36,944 | +58,523 |
| S4 share 0.35 with taper 0.1775 | −13,624 | −3,820 | +36,050 | +57,442 |
| Out-of-treatment to in-treatment mortality ratio 3.2 | −14,421 | −5,884 | +32,777 | +53,216 |
| Ratio 2.2 | −14,371 | −5,651 | +32,758 | +52,239 |
| **Medical costs (Appendix F.4 and F.5)** | | | | |
| S5 cost $3,000 | −13,020 | −3,780 | +30,285 | +49,201 |
| S5 cost $20,000 | −16,540 | −9,434 | +36,428 | +61,173 |
| S5 cost $45,000 (rejected value) | −21,715 | −17,748 | +45,463 | +78,777 |
| Neither standing cost | −12,414 | −2,909 | +29,212 | +47,781 |
| Standing cost on OST $7,000 | −10,435 | +4,361 | +47,446 | +69,095 |
| Fairley structure | −10,239 | +4,561 | +46,486 | +96,820 |
| HIV and hepatitis C costs excluded | −14,517 | −6,359 | +31,945 | +53,032 |
| HIV and hepatitis C inputs all low | −14,517 | −6,353 | +31,982 | +53,081 |
| HIV and hepatitis C inputs all high | −13,673 | −3,140 | +40,609 | +63,579 |
| HIV incidence from cohort studies (0.9 per 100) | −14,398 | −5,670 | +34,444 | +56,209 |
| **IAT price and monitoring** | | | | |
| Ibogaine $1,000 a course | −10,669 | −2,308 | +36,615 | +57,931 |
| Ibogaine $10,000 a course | −19,220 | −10,858 | +28,064 | +49,381 |
| Ibogaine $18,000 a course (branded-psychedelic pricing) | −26,820 | −18,458 | +20,464 | +41,780 |
| Ibogaine at no cost | −9,719 | −1,358 | +37,565 | +58,881 |
| Monitoring: 24-hour observation (cost floor) | −10,816 | −2,454 | +36,468 | +57,785 |
| Monitoring: 4 days of telemetry | −18,123 | −9,762 | +29,161 | +50,477 |
| Monitoring: intensive care level, 3 days at $4,500 | −21,205 | −12,844 | +26,079 | +47,395 |
| **Death terms and disutilities** | | | | |
| Excess death per relapse 0 | −14,391 | −5,752 | +33,891 | +55,546 |
| Excess death per relapse 0.01 | −14,588 | −6,642 | +31,199 | +52,007 |
| Excess deaths after exit and relapse halved (0.002 each) | −14,430 | −5,930 | +33,353 | +54,838 |
| Excess deaths after exit and relapse doubled (0.008 each) | −14,548 | −6,464 | +31,738 | +52,715 |
| Acute IAT mortality 0 / 0.001 / 0.003 | −14,441 / −15,012 / −14,612 | −6,006 / −8,047 / −6,618 | +33,082 / +27,729 / +31,476 | +54,471 / +47,669 / +52,430 |
| Acute withdrawal disutility 0.15 in all arms | −14,277 | −5,916 | +33,007 | +54,323 |
| All three acute disutilities at their low values / high values | −14,335 / −14,566 | −5,973 / −6,204 | +32,949 / +32,718 | +54,265 / +54,035 |
| IAT acute disutility equal to the methadone value | −14,277 | −5,916 | +33,007 | +54,323 |
| **Discount rate (the 12-month horizon is undiscounted by design)** | | | | |
| 0% | −14,470 | −5,231 | +50,592 | +100,288 |
| 1.5% | −14,470 | −5,685 | +40,775 | +73,084 |
| 5% | −14,470 | −6,629 | +24,413 | +36,918 |
| **Relative to buprenorphine** | | | | |
| Base case | −14,282 | −1,956 | +44,507 | +67,878 |
| Re-treatment allowed | −14,282 | −2,154 | +43,619 | +68,288 |
| Buprenorphine S4 share 0.6 times methadone | −14,828 | −3,406 | +42,372 | +65,607 |
| Standing cost on OST $7,000 | −10,801 | +6,216 | +54,989 | +78,481 |

##### *G.3 Thresholds*

**Table G3.** Thresholds: parameter values at which IAT's incremental net monetary benefit relative to methadone reaches zero (bisection on full recalculations, re-treatment excluded)

| Parameter | 5 years | 20 years | Lifetime |
| --- | --- | --- | --- |
| Abstinence at 12 months among all who start IAT (base 29.5%) | 33.4% | 20.7% | 17.9% |
| among completers (base 32.8%) | 37.1% | 23.0% | 19.9% |
| weekly relapse value among completers (base 0.02122) | 0.01890 (-10.9%) | 0.02784 (+31.2%) | 0.03060 (+44.2%) |
| Durability after 12 months, S(3)/S(1) (base 0.75) | 0.909 | 0.605 | 0.587 |
| Acute IAT mortality (base 0.0005; searched 0-0.10) | None (IAT behind at every value) | 6.2% | 8.0% |
| Shape of the relapse curve within the first year, $k_1$ (base 0.2613; searched 0.1-1.0) | None in 0.1-1.0 (IAT behind at every value) | None in 0.1-1.0 (IAT ahead at every value) | None in 0.1-1.0 (IAT ahead at every value) |
| Maximum ibogaine price per course (base $5,000) | None (IAT behind at every price, including $0) | $39,541 | $61,978 |
| IAT acute completion, abstinence among all who start held fixed (base 0.90; searched 0.37-1.00) | None in 0.37-1.00 (IAT behind at every value) | None in 0.37-1.00 | None in 0.37-1.00 |
| Taper fraction (base 0.1479; range 0.05-0.35) | No value reverses the result (IAT behind at every value) | No value reverses the result | No value reverses the result |
| Abstinence 12 months after tapering (base 18.0%) | No value reverses the result (IAT behind at every value) | 78.6% (far beyond any source) | 83.8% (far beyond any source) |
| Illicit use on OST, S4 share (base 0.22; searched 0.02-0.70) | 0.518 | None in 0.02-0.70 | None in 0.02-0.70 |
| Excess medical cost out of treatment (base $10,000; searched $0-$50,000) | None in $0-$50,000 (IAT behind at every value) | None in $0-$50,000 | None in $0-$50,000 |

At 12 months IAT ties methadone only outside the sampled ranges or the base structure: abstinence among all who start of 68.2% (the range ends at 43.0%), an S3 utility of 0.438, or an S2 utility or a standing medical cost on OST beyond the searched ceilings (0.999 and $20,000 a year) (Appendices C.2, D.5 and F.4). No ibogaine price, including zero, closes the 12-month gap. At 5 years, where IAT is behind methadone by 6,108, the parameters whose favorable values make IAT the preferred arm are the 12-month level, durability, the S4 share (at 0.52, more than twice the base), the standing cost on OST (about $4,084 a year) and, in the one-way analysis, the parameters listed in Appendix G.4; completion, the taper fraction, abstinence after tapering, the excess medical cost out of treatment and the ibogaine price cannot, at any value in their searched ranges.

##### *G.4 One-way sensitivity analysis*

We varied 58 parameters one at a time over the ranges in Table C1, including the unsampled ones. Table G4 lists the 12 largest swings at each horizon. At 12 months no parameter reverses the result. At 20 years 2 parameters do: the 12-month level of the relapse curve after IAT and durability after 12 months. At 5 years, where IAT is behind methadone by 6,108, 4 parameters have a favorable value that makes IAT the preferred arm: the 12-month level of the relapse curve after IAT, methadone retention, durability after 12 months and the methadone program cost; methadone retention does so at the high end of its weekly discontinuation value (0.0212, that is, shorter retention), where IAT's margin is +8,173. Neither IAT acute completion, the taper fraction, abstinence after tapering, the excess medical cost out of treatment nor the ibogaine price reverses the 5-year result within its range. The complete one-way tables for both perspectives are in the workbook (OWSA_Medicaid and OWSA_Societal sheets).

**Table G4.** One-way sensitivity analysis: the 12 largest swings in IAT's incremental net monetary benefit relative to methadone ($, Medicaid, $100,000/QALY, re-treatment excluded)

| Parameter | Range | At low value | At high value | Swing | Reverses result |
|---|---|---:|---:|---:|---|
| 12 months (base −14,470) | | | | | |
| Ibogaine price per course | 1,000-18,000 | −10,669 | −26,820 | 16,150 | No |
| Abstinence at 12 months among all who start IAT | 16.0%-43.0% | −20,272 | −9,168 | 11,104 | No |
| Shape of the relapse curve within the first year, $k_1$ | 0.171-1 | −15,511 | −8,252 | 7,259 | No |
| Cardiac-monitored inpatient day | 1,969-3,962 | −13,056 | −17,790 | 4,733 | No |
| Methadone retention at 12 months (weekly value) | 0.0106-0.0212 | −15,986 | −11,505 | 4,480 | No |
| Methadone program bundle, per week | 135-277 | −14,986 | −10,664 | 4,322 | No |
| Excess medical cost out of treatment (S5) | 3,000-20,000 | −13,020 | −16,540 | 3,519 | No |
| Utility, S3 | 0.73-0.8 | −13,121 | −16,268 | 3,147 | No |
| Monitored days per IAT episode | 2-3 | −13,252 | −15,687 | 2,436 | No |
| Utility, S4 | 0.55-0.72 | −13,392 | −15,547 | 2,156 | No |
| Utility, S2 | 0.78-0.834 | −15,462 | −13,477 | 1,984 | No |
| Shape of the retention curve, k | 0.366-0.792 | −13,488 | −15,371 | 1,882 | No |
| 5 years (base −6,108) | | | | | |
| Abstinence at 12 months among all who start IAT | 16.0%-43.0% | −27,816 | +15,076 | 42,892 | Yes |
| Methadone retention at 12 months (weekly value) | 0.0106-0.0212 | −15,279 | +8,173 | 23,453 | Yes |
| Ibogaine price per course | 1,000-18,000 | −2,308 | −18,458 | 16,150 | No |
| Durability after 12 months, S(3)/S(1) | 0.5-0.92 | −15,562 | +417 | 15,979 | Yes |
| Methadone program bundle, per week | 135-277 | −7,437 | +3,686 | 11,123 | Yes |
| Shape of the retention curve, k | 0.366-0.792 | −10,750 | −1,346 | 9,404 | No |
| Utility, S3 | 0.73-0.8 | −2,608 | −10,774 | 8,166 | No |
| Shape of the relapse curve within the first year, $k_1$ | 0.171-1 | −7,141 | −9 | 7,132 | No |
| Utility, S2 | 0.78-0.834 | −9,202 | −3,013 | 6,189 | No |
| Excess medical cost out of treatment (S5) | 3,000-20,000 | −3,780 | −9,434 | 5,654 | No |
| Utility, S4 | 0.55-0.72 | −3,311 | −8,905 | 5,593 | No |
| Cardiac-monitored inpatient day | 1,969-3,962 | −4,695 | −9,428 | 4,733 | No |
| 20 years (base +32,815) | | | | | |
| Abstinence at 12 months among all who start IAT | 16.0%-43.0% | −18,241 | +80,158 | 98,399 | Yes |
| Durability after 12 months, S(3)/S(1) | 0.5-0.92 | −18,256 | +78,564 | 96,820 | Yes |
| Methadone retention at 12 months (weekly value) | 0.0106-0.0212 | +9,101 | +61,542 | 52,441 | No |
| Shape of the retention curve, k | 0.366-0.792 | +1,386 | +51,099 | 49,713 | No |
| Ibogaine price per course | 1,000-18,000 | +36,615 | +20,464 | 16,150 | No |
| Methadone program bundle, per week | 135-277 | +30,960 | +46,483 | 15,523 | No |

| Parameter | Range | At low value | At high value | Swing | Reverses result |
| --- | --- | ---: | ---: | ---: | --- |
| Background mortality at age 40 | 0.003-0.024 | +33,754 | +18,621 | 15,133 | No |
| Utility, S2 | 0.78-0.834 | +26,191 | +39,438 | 13,247 | No |
| Utility, S3 | 0.73-0.8 | +37,706 | +26,293 | 11,413 | No |
| Taper fraction | 0.05-0.35 | +36,364 | +25,487 | 10,877 | No |
| Abstinence 12 months after tapering (weekly value) | 0.02053-0.04407 | +26,164 | +35,580 | 9,416 | No |
| Utility, S4 | 0.55-0.72 | +36,723 | +28,906 | 7,817 | No |

##### *G.5 Cardiac monitoring tiers*

The base case assumes continuous cardiac telemetry over a mean of 2.5 monitored days at $2,564 a day, the level of care used in the observational series (24 hours of continuous telemetry in ward or step-down settings, with monitoring continued beyond 24 hours where the QT interval remains prolonged),[15,16] rather than routine intensive care, which is reserved for managing arrhythmia. Because monitoring is the largest line in the acute episode and its regulated form is unsettled, Table G5 reports four tiers, holding all other episode components fixed. Monitoring intensity moves the crossover against methadone from 5.9 years (24-hour observation) through 7.0 years (base case) and 8.3 years (4 monitored days) to 9.3 years (intensive care level). No tier turns the 5-year result positive (the 24-hour tier gives −2,454); under the intensive care tier the 5-year deficit widens to −12,844 and the 20-year margin narrows to +26,079 but does not reverse. The 24-hour tier is retained only as a cost floor: Knuijver et al found a QT interval above 450 ms at 24 hours in 29% of participants (text; the paper's Table 2 gives 6 of 14),[15] which suggests that the 2.5-day base may itself be optimistic.

**Table G5.** Cardiac monitoring tiers (re-treatment excluded)

| Tier | $ per day × days | Episode cost | Crossover (years) | ΔNMB, 12 months | ΔNMB, 5 years | ΔNMB, 20 years | ICER vs buprenorphine, 12 months / 5 years / 20 years ($/QALY) |
| --- | --- | ---: | ---: | ---: | ---: | ---: | --- |
| 24-hour observation (cost floor only) | $2,564 × 1.0 | $11,274 | 5.9 | −10,816 | −2,454 | +36,468 | Dominated / $77,706 / Dominant |
| Continuous telemetry (base case) | $2,564 × 2.5 | $15,120 | 7.0 | −14,470 | −6,108 | +32,815 | Dominated / $125,676 / Dominant |
| Extended telemetry | $2,564 × 4.0 | $18,966 | 8.3 | −18,123 | −9,762 | +29,161 | Dominated / $173,646 / $5,426 |
| Intensive care level | $4,500 × 3.0 | $22,210 | 9.3 | −21,205 | −12,844 | +26,079 | Dominated / $214,108 / $12,560 |

Episode cost is for a completer. Crossovers were found by bisection on the horizon setting (midpoint of the month in which the margin changes sign). ΔNMB, incremental net monetary benefit of IAT relative to methadone at $100,000/QALY. ICER indicates incremental cost-effectiveness ratio; QALY, quality-adjusted life-year.

##### *G.6 Preferred arm at other willingness-to-pay values, and horizon milestones*

At 12 months buprenorphine is the least costly arm, methadone costs $89,799 per QALY gained relative to it, and IAT is dominated by methadone (higher cost, fewer QALYs). Methadone therefore has the highest NMB at $100,000 per QALY, by only $188, and at $150,000, and buprenorphine at $50,000. Several plausible settings make buprenorphine the arm with the highest NMB at 12 months even at $100,000 per QALY: an excess medical cost out of treatment below about $7,600, either alternative utility set, a standing cost on OST above about $2,350, the lower buprenorphine S4 share, or re-entry from the first month at 35% a year or more. In every head-to-head scenario IAT remains behind both OST arms at 12 months. At 5 years methadone has the highest NMB at $50,000, $100,000 and $150,000 per QALY when re-treatment is excluded, and at $100,000 and $150,000 when it is allowed (with re-treatment allowed, buprenorphine has the highest NMB at $50,000; methadone costs $55,940 per QALY gained relative to it): it costs less than IAT and yields slightly more QALYs, so IAT is dominated at that horizon; buprenorphine, the least costly arm, is ahead of IAT at $100,000 per QALY. At 20 years and over a lifetime IAT has the highest NMB at all three willingness-to-pay values in both settings; at 20 years it costs less than either OST arm and yields more QALYs. At $50,000 per QALY the preferred arm is buprenorphine at 12 months, methadone at 5 years and IAT at 20 years. The reference value of $100,000 per QALY is a benchmark of the Institute for Clinical and Economic Review, which also uses $150,000 and reports results from $50,000 to $200,000 per QALY;[58] an estimate of the health opportunity cost of US health spending is $104,000 per QALY (95% uncertainty interval, $51,000-$209,000; 2019 dollars).[59]

On the continuous horizon curve (Horizon_Curve sheet: one recalculation, with points at weeks 1, 3 and 5, monthly to 12 months, every 2 months to 5 years, every 6 months to 20 years and every 9 months thereafter), the points at 5, 20 and 45 years equal separate runs at those horizons; the 12-month point is discounted, whereas the 12-month result is not. On this curve IAT becomes cost saving relative to methadone at 10.0 years. The crossovers reported in the manuscript are read from this curve by linear interpolation: IAT overtakes buprenorphine at 5.51 years and methadone at 7.07 years (5.5 and 7.1 years, rounded); it overtakes buprenorphine first, because the buprenorphine arm's shorter retention costs it more QALYs over the middle horizons than its lower price saves. Bisection on the horizon setting, which resolves only to the month because results are read at cycle boundaries, places them in the 67th and 85th months; the crossovers in Tables E2 and G5 are the midpoints of the months found this way (5.5 and 7.0 years in the base case).

##### ***G.7 Re-treatment and re-entry***

When re-treatment is allowed in every arm (Appendix B.6), IAT's margin over methadone is −5,644 at 5 years, +30,776 at 20 years and +49,395 over a lifetime, against −6,108, +32,815 and +54,131 when it is excluded, and the crossover moves from 7.0 to 6.9 years. Allowing re-treatment changes the 5-year result little, because over that period it raises the QALYs of the IAT and methadone arms by almost the same amount (+0.0593 and +0.0547). Over 20 years every arm gains QALYs: IAT +0.460, methadone +0.480 and buprenorphine +0.417. Methadone gains more because its dropouts return to the treatment that the arm already provides, while IAT patients who relapse start methadone afresh. Opioid-free person-years (discounted) rise to 3.967, 3.212 and 2.561 at 20 years (Table G9).

If people who re-entered OST instead rejoined the original cohort on the clock of time since model entry, a person restarting in year 5 would be treated as almost never leaving. If, in addition, IAT patients who relapsed could receive only a repeat ibogaine episode, IAT's margin would be −10,992 at 5 years and +778 at 20 years. Of these two choices, the clock matters more: giving every re-entrant his or her own clock while keeping the repeat ibogaine episode gives +38,601 at 20 years, whereas starting IAT patients on methadone while keeping the clock of model entry gives −7,048.

If IAT patients who relapse are never re-treated while people who leave OST return at 10% a year, IAT's margin is −11,189 at 5 years and −14,601 at 20 years, so the 20-year result reverses; with re-entry from the first month it is −14,615 at 12 months, −12,530 at 5 years and −16,771 at 20 years. This asymmetric scenario is an unfavorable bound for IAT, because a person who relapses after IAT and seeks treatment would most likely start methadone or buprenorphine. Halving the rate at which IAT patients who relapse start OST gives −8,377 and +9,482 with re-entry from 12 months, and −8,670 and +9,069 from the first month.

*Timing and rate of re-entry. In the main re-treatment result, re-entry starts 12 months after model entry. Starting it in the first month instead lets IAT noncompleters and early relapsers, and people who leave methadone or buprenorphine, start OST within weeks. At 10% a year in every arm it narrows IAT's 12-month deficit from 14,470 to 14,367 and its 5-year deficit to 4,960 (Table G7). Per 1,000 people starting each treatment, 651 IAT patients and 512 methadone patients are out of treatment and using at 12 months, against 692 and 539 when re-entry starts at 12 months. Across annual rates of 5% to 50% with either start, IAT's margin over methadone ranges from −14,470 to −13,868 at 12 months, −5,871 to −1,563 at 5 years and +25,274 to +32,340 at 20 years, and IAT's rank never changes: last at 12 months, behind methadone at 5 years and first at 20 years and over a lifetime. At 10% a year, starting in the first month rather than at 12 months changes IAT's margin by at most $1,204; across all rates the largest change is $3,900. At 35% a year or more from the first month, buprenorphine overtakes methadone at 12 months.*

**Table G6.** Re-treatment scenarios: incremental net monetary benefit of IAT relative to methadone ($, Medicaid, $100,000/QALY)

| Scenario | 12 months | 5 years | 20 years | Lifetime |
|---|---:|---:|---:|---:|
| Re-treatment excluded (base case) | −14,470 | −6,108 | +32,815 | +54,131 |
| Re-treatment allowed, 10% a year from 12 months (main re-treatment result) | −14,470 | −5,644 | +30,776 | +49,395 |
| IAT patients who relapse start buprenorphine instead of methadone | −14,470 | −5,534 | +27,528 | +42,227 |
| Shared re-entry rate 5% a year | −14,470 | −5,871 | +31,749 | +51,601 |
| Shared re-entry rate 20% a year | −14,470 | −5,224 | +29,065 | +45,730 |
| Shared re-entry rate 35% a year | −14,470 | −4,669 | +26,967 | +41,534 |
| Shared re-entry rate 50% a year | −14,470 | −4,194 | +25,274 | +38,331 |

| Scenario | 12 months | 5 years | 20 years | Lifetime |
|---|---:|---:|---:|---:|
| IAT patients who relapse start OST at half the OST arms' rate | −14,470 | −8,377 | +9,482 | +15,187 |
| IAT patients who relapse never re-treated; OST dropouts re-enter at 10% a year | −14,470 | −11,189 | −14,601 | −24,258 |
| Repeat ibogaine episode; re-entrants on the clock of model entry | −14,470 | −10,992 | +778 | +6,496 |
| repeat ibogaine episode, every re-entrant on his or her own clock | −14,470 | −8,474 | +38,601 | +80,601 |
| OST after relapse, re-entrants on the clock of model entry | −14,470 | −8,163 | −7,048 | −24,711 |
| As above, with IAT patients never re-treated | −14,470 | −13,708 | −52,424 | −98,364 |
| **Re-entry from the first month** | | | | |
| Re-treatment allowed, 10% a year from the first month | −14,367 | −4,960 | +31,874 | +50,599 |
| IAT patients who relapse start buprenorphine | −14,325 | −4,902 | +28,300 | +43,024 |
| IAT patients who relapse start OST at half the OST arms' rate | −14,493 | −8,670 | +9,069 | +14,735 |
| IAT patients who relapse never re-treated; OST dropouts re-enter at 10% a year | −14,615 | −12,530 | −16,771 | −26,638 |

Unless re-entry starts in the first month, re-treatment is available only after the first year, so those 12-month values equal the base case.

**Table G7.** Timing and rate of re-entry when re-treatment is allowed: incremental net monetary benefit of IAT relative to methadone ($, Medicaid, $100,000/QALY)

| Annual re-entry rate | 12 months | 5 years | 20 years | Lifetime | Crossover (years) |
|---|---:|---:|---:|---:|---:|
| **Re-entry from 12 months after model entry** | | | | | |
| 5% a year | −14,470 | −5,871 | +31,749 | +51,601 | n/c |
| 10% a year | −14,470 | −5,644 | +30,776 | +49,395 | 6.9 |
| 20% a year | −14,470 | −5,224 | +29,065 | +45,730 | n/c |
| 35% a year | −14,470 | −4,669 | +26,967 | +41,534 | n/c |
| 50% a year | −14,470 | −4,194 | +25,274 | +38,331 | 6.5 |
| **Re-entry from the first month** | | | | | |
| 5% a year | −14,419 | −5,516 | +32,340 | +52,248 | n/c |
| 10% a year | −14,367 | −4,960 | +31,874 | +50,599 | 6.6 |
| 20% a year | −14,258 | −3,947 | +30,993 | +47,843 | 6.3 |
| 35% a year | −14,077 | −2,645 | +29,825 | +44,668 | n/c |
| 50% a year | −13,868 | −1,563 | +28,827 | +42,231 | 5.5 |

The same annual rate applies in every arm; IAT patients who relapse start methadone. n/c, crossover not computed for this row. The 10% rows are the main re-treatment result (from 12 months) and its first-month counterpart.

##### *G.8 Clinical outcomes per 1,000 people starting each treatment*

Table G8 reports clinical outcomes for a cohort of 1,000 people starting each treatment, undiscounted, with re-treatment excluded. Each arm is a separate cohort of 1,000, so the arms are not added together. State occupancy is read at the end of each period; deaths, overdoses, infections and person-years are cumulative. Overdose deaths include deaths in the 4 weeks after leaving OST or relapsing. Counts of nonfatal overdoses and new infections follow from the event rates the model costs and are not separately calibrated. Costs, QALYs and NMB remain per person (manuscript Table 2).

**Table G8.** Clinical outcomes per 1,000 people starting each treatment (undiscounted, re-treatment excluded)

| Outcome | IAT | Methadone | Buprenorphine | IAT − methadone | IAT − buprenorphine |
| --- | ---: | ---: | ---: | ---: | ---: |
| **12 months** | | | | | |
| Opioid-free at the end of the period (S2 + S3) | 294 | 353 | 289 | −60 | +5 |
| abstinent, off treatment (S2) | 294 | 13 | 14 | +280 | +280 |
| on OST, no illicit use (S3) | 0 | 340 | 275 | −340 | −275 |
| On OST, still using (S4) | 0 | 96 | 78 | −96 | −78 |
| Out of treatment and using (S5) | 692 | 539 | 620 | +153 | +71 |
| Alive at the end of the period | 985 | 988 | 987 | −3 | −2 |
| Deaths, cumulative | 14.7 | 11.7 | 12.9 | +3.0 | +1.9 |
| of which overdose deaths | 10.1 | 6.8 | 7.9 | +3.3 | +2.2 |
| Medically attended nonfatal overdoses | 54 | 35 | 42 | +19 | +12 |
| New HIV infections | 0.24 | 0.27 | 0.28 | −0.02 | −0.04 |
| New hepatitis C infections | 14.9 | 16.9 | 17.8 | −2.0 | −2.9 |
| Person-years opioid-free (S2 + S3) | 380 | 462 | 401 | −82 | −21 |
| Person-years on OST (S3 + S4) | 0 | 576 | 497 | −576 | −497 |
| Person-years out of treatment and using (S5) | 612 | 405 | 482 | +207 | +129 |
| Life-years | 992 | 994 | 993 | −2 | −1 |
| **5 years** | | | | | |
| Opioid-free at the end of the period (S2 + S3) | 184 | 124 | 83 | +60 | +101 |
| abstinent, off treatment (S2) | 184 | 10 | 9 | +175 | +175 |
| on OST, no illicit use (S3) | 0 | 115 | 74 | −115 | −74 |
| On OST, still using (S4) | 0 | 32 | 21 | −32 | −21 |
| Out of treatment and using (S5) | 744 | 775 | 824 | −32 | −80 |
| Alive at the end of the period | 928 | 932 | 927 | −4 | +0 |
| Deaths, cumulative | 72.3 | 68.3 | 72.6 | +4.0 | −0.3 |
| of which overdose deaths | 47.7 | 43.4 | 47.7 | +4.3 | +0.0 |
| Medically attended nonfatal overdoses | 314 | 283 | 313 | +31 | +1 |
| New HIV infections | 1.4 | 1.6 | 1.6 | −0.2 | −0.2 |
| New hepatitis C infections | 86 | 97 | 101 | −11 | −15 |
| Person-years opioid-free (S2 + S3) | 1277 | 1289 | 1016 | −12 | +261 |
| Person-years on OST (S3 + S4) | 0 | 1578 | 1227 | −1578 | −1227 |
| Person-years out of treatment and using (S5) | 3543 | 3203 | 3541 | +340 | +3 |
| Life-years | 4820 | 4839 | 4827 | −18 | −6 |
| **20 years** | | | | | |
| Opioid-free at the end of the period (S2 + S3) | 90 | 15 | 8 | +75 | +82 |
| abstinent, off treatment (S2) | 90 | 4 | 4 | +87 | +87 |
| on OST, no illicit use (S3) | 0 | 11 | 5 | −11 | −5 |
| On OST, still using (S4) | 0 | 3 | 1 | −3 | −1 |
| Out of treatment and using (S5) | 565 | 629 | 631 | −64 | −66 |
| Alive at the end of the period | 656 | 647 | 641 | +8 | +15 |

| Outcome | IAT | Methadone | Buprenorphine | IAT − methadone | IAT − buprenorphine |
|---|---:|---:|---:|---:|---:|
| Deaths, cumulative | 344.4 | 352.8 | 359.2 | −8.4 | −14.8 |
| of which overdose deaths | 176.2 | 184.8 | 192.5 | −8.7 | −16.3 |
| Medically attended nonfatal overdoses | 1212 | 1270 | 1325 | −58 | −113 |
| New HIV infections | 5.4 | 6.1 | 6.3 | −0.7 | −0.8 |
| New hepatitis C infections | 332 | 377 | 384 | −45 | −51 |
| Person-years opioid-free (S2 + S3) | 3199 | 1996 | 1440 | +1203 | +1759 |
| Person-years on OST (S3 + S4) | 0 | 2367 | 1659 | −2367 | −1659 |
| Person-years out of treatment and using (S5) | 13615 | 14282 | 14890 | −666 | −1275 |
| Life-years | 16814 | 16799 | 16695 | +15 | +119 |
| **Lifetime (to age 85)** | | | | | |
| Opioid-free at the end of the period (S2 + S3) | 9 | 0 | 0 | +9 | +9 |
| abstinent, off treatment (S2) | 9 | 0 | 0 | +9 | +9 |
| on OST, no illicit use (S3) | 0 | 0 | 0 | −0 | −0 |
| On OST, still using (S4) | 0 | 0 | 0 | −0 | −0 |
| Out of treatment and using (S5) | 65 | 70 | 69 | −5 | −4 |
| Alive at the end of the period | 74 | 70 | 69 | +4 | +4 |
| Deaths, cumulative | 926.2 | 929.7 | 930.5 | −3.5 | −4.4 |
| of which overdose deaths | 274.1 | 292.7 | 300.0 | −18.6 | −25.9 |
| Medically attended nonfatal overdoses | 1899 | 2027 | 2079 | −128 | −180 |
| New HIV infections | 8.5 | 9.6 | 9.6 | −1.0 | −1.1 |
| New hepatitis C infections | 520 | 585 | 590 | −65 | −70 |
| Person-years opioid-free (S2 + S3) | 4349 | 2120 | 1509 | +2230 | +2840 |
| Person-years on OST (S3 + S4) | 0 | 2469 | 1696 | −2469 | −1696 |
| Person-years out of treatment and using (S5) | 21307 | 22754 | 23338 | −1448 | −2031 |
| Life-years | 25656 | 25417 | 25220 | +239 | +436 |

At 12 months IAT has more overdose deaths than methadone (10.1 against 6.8 per 1,000), in line with more people out of treatment and using (692 against 539). Cumulative deaths are 72.3 against 68.3 at 5 years. By 20 years IAT averts 8.7 overdose deaths, 45 hepatitis C infections and 0.7 HIV infections per 1,000 relative to methadone, because its cohort accumulates 3.2 opioid-free years per person rather than 2.0.

**Table G9.** Opioid-free person-years per person (discounted time in S2 and S3)

| Horizon | IAT | Methadone | Buprenorphine | IAT, re-treatment allowed | Methadone, re-treatment allowed | Buprenorphine, re-treatment allowed |
|---|---:|---:|---:|---:|---:|---:|
| 12 months (undiscounted) | 0.380 | 0.462 | 0.401 | | | |
| 5 years | 1.200 | 1.220 | 0.966 | 1.404 | 1.408 | 1.151 |
| 20 years | 2.573 | 1.751 | 1.286 | 3.967 | 3.212 | 2.561 |
| Lifetime | 3.074 | 1.807 | 1.317 | 5.174 | 4.046 | 3.209 |

Re-treatment is available only after the first year, so 12-month values are the same in both settings.

At 12 months the methadone arm accrues more opioid-free time than IAT (0.462 against 0.380 person-years), and the 12-month snapshot also favors methadone (0.353 against 0.294): 78% of retained time is free of illicit use and methadone patients are retained from the start, whereas IAT's abstinent completers are fewer than its entrants. At 5 years the two arms are nearly level on the flow measure (1.200 against 1.220); from about year 7 the flow measure separates the arms in IAT's favor.

##### *G.9 Lifetime results*

The manuscript reports results to 20 years. We do not emphasize lifetime results because new treatments would be offered to people who relapse in every arm and would likely narrow the differences between arms. The Institute for Clinical and Economic Review used a 5-year horizon for OUD medications for similar reasons.[81] The Second Panel does not require a lifetime horizon, although it recommends counting future related and unrelated costs, which the model does,[2] and CHEERS 2022 asks that the horizon be stated and justified.[82] We report lifetime results here as a sensitivity analysis. About 39% of the lifetime margin over methadone accrues after year 20 (Figure G3), so the lifetime and 20-year margins are best read as upper bounds.

**Table G10.** Lifetime results (to age 85; discounted at 3% a year from model entry)

| Quantity | Value |
| --- | --- |
| **By arm (IAT / methadone / buprenorphine), re-treatment excluded** | |
| Total cost | $294,298 / $304,481 / $298,427 |
| QALYs | 9.4909 / 9.0514 / 8.8534 |
| NMB at $100,000/QALY | $654,790 / $600,659 / $586,912 |
| Opioid-free person-years (discounted) | 3.074 / 1.807 / 1.317 |
| **Incremental NMB of IAT at $100,000/QALY** | |
| Relative to methadone, re-treatment excluded / allowed | +54,131 / +49,395 |
| Relative to buprenorphine, re-treatment excluded / allowed | +67,878 / +68,288 |
| Modified societal, relative to methadone / buprenorphine | +103,429 / +151,778 |
| Treatment expansion, per IAT recipient, 10% new entrants (re-treatment allowed) | +55,568 |
| **Thresholds (relative to methadone)** | |
| Abstinence at 12 months among all who start (completers) | 17.9% (19.9%) |
| Durability after 12 months, S(3)/S(1) | 0.587 |
| Maximum ibogaine price per course | $61,978 |

NMB indicates net monetary benefit; QALY, quality-adjusted life-year. No probabilistic analysis was run at the lifetime horizon.

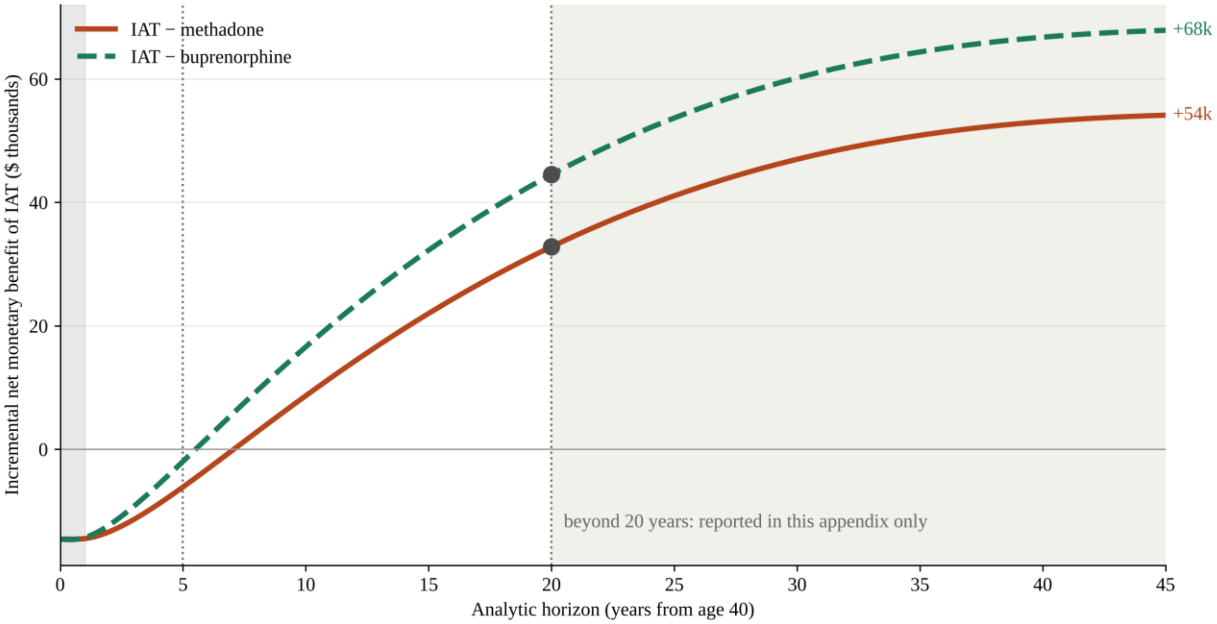


**Figure G3.** Incremental net monetary benefit of IAT relative to each comparator by analytic horizon, 0 to 45 years (to age 85), re-treatment excluded, $100,000/QALY. Shaded at left: the horizon covered by ibogaine evidence (up to 1 year). Shaded at right: horizons reported only in this appendix. Each point is the result of an analysis that ends at that horizon.

##### *G.10 Treatment expansion*

The head-to-head analysis values IAT for people who would otherwise start methadone or buprenorphine. Offering IAT might also draw into care some people who would not otherwise start treatment; for them the alternative is no treatment, so the whole gain is attributable to IAT coverage. We valued such new entrants against the no-treatment comparator (Appendix B.7). In the main version, re-treatment is allowed: 10% a year of untreated people start methadone on their own from 12 months, and IAT patients who relapse may start methadone. Per new entrant, IAT's margin over no treatment is −170 at 12 months, +32,152 at 5 years and +87,474 at 20 years. The value per IAT recipient is a weighted average of this margin and the head-to-head result with re-treatment allowed. At 12 months, coverage does not break even with methadone at any share of new entrants, because IAT is also behind no treatment (Appendix G.11); at 5 years it breaks even if 14.9% of recipients are new entrants; from 20 years the value per recipient is positive at any share (Table G11).

**Table G11.** Treatment expansion: incremental net monetary benefit of IAT ($, Medicaid, $100,000/QALY)

| Quantity | 12 months | 5 years | 20 years | Lifetime |
| --- | ---: | ---: | ---: | ---: |
| Per new entrant: IAT vs no treatment, re-treatment excluded | −170 | +33,941 | +97,174 | +124,355 |
| Per new entrant: IAT vs no treatment, re-treatment allowed (main) | −170 | +32,152 | +87,474 | +111,130 |
| Per switcher: IAT vs methadone, re-treatment allowed | −14,470 | −5,644 | +30,776 | +49,395 |

| Quantity | 12 months | 5 years | 20 years | Lifetime |
|---|---:|---:|---:|---:|
| Per IAT recipient, 5% new entrants (main) | −13,755 | −3,755 | +33,611 | +52,482 |
| Per IAT recipient, 10% new entrants (main) | −13,040 | −1,865 | +36,445 | +55,568 |
| Per IAT recipient, 15% new entrants (main) | −12,325 | +25 | +39,280 | +58,655 |
| Per IAT recipient, 20% new entrants (main) | −11,610 | +1,915 | +42,115 | +61,742 |
| Share of new entrants at which coverage breaks even with methadone | none | 14.9% | n/a | n/a |
| S5 cost $3,000: per new entrant / per recipient at 10% | −2,829 / −12,001 | +24,517 / −657 | +73,650 / +33,306 | +95,724 / +50,583 |
| S5 cost $20,000: per new entrant / per recipient at 10% | +3,627 / −14,523 | +43,058 / −3,591 | +107,223 / +40,930 | +133,138 / +62,690 |

n/a: positive without expansion. none: IAT is also behind no treatment at this horizon, so no share of new entrants breaks even.

The share of new entrants among IAT recipients can be derived from two uptake rates: share = $u_U \times (U/T) / (u_A + u_U \times (U/T))$, where $u_A$ is the fraction of people on OST who would take IAT instead, $u_U$ the fraction of untreated people with OUD who would take IAT, and U/T the number of untreated people per treated person. U/T is 4.15: in 2022 to 2024, 19.4% of the 5.0 million adults with past-year OUD received medication for it.[83] A different estimate (25.1% of 9.4 million adults needing OUD treatment in 2022) gives 3.0.[84] The uptake rates are hypothetical. With about four untreated people for every treated person, small uptake among the untreated gives a large share of new entrants (Table G12): at 5% uptake among people on OST, 1% uptake among the untreated gives a share of 45% and 2.5% gives 67%; at the $5,000 price the 12-month value per recipient is negative at any share, because at 12 months IAT is behind no treatment as well as methadone (−170 per new entrant).

**Table G12.** Share of IAT recipients who are new entrants, by uptake among untreated people (rows) and among people on OST (columns); in parentheses, the 12-month value per IAT recipient ($)

| Uptake among the untreated | 2% on OST | 5% on OST | 10% on OST | 20% on OST |
|---|---:|---:|---:|---:|
| 0.25% | 34% (−9,585) | 17% (−12,012) | 9% (−13,125) | 5% (−13,764) |
| 0.5% | 51% (−7,188) | 29% (−10,276) | 17% (−12,012) | 9% (−13,125) |
| 1% | 67% (−4,821) | 45% (−7,984) | 29% (−10,276) | 17% (−12,012) |
| 2.5% | 84% (−2,481) | 67% (−4,821) | 51% (−7,188) | 34% (−9,585) |
| 5% | 91% (−1,428) | 81% (−2,947) | 67% (−4,821) | 51% (−7,188) |
| 10% | 95% (−828) | 89% (−1,708) | 81% (−2,947) | 67% (−4,821) |

Untreated per treated person, 4.15 (80.6/19.4). The 12-month value is relative to methadone, re-treatment allowed (main version).

Two caveats apply. People who switch from OST are valued as people who would otherwise start methadone, as in the head-to-head result; people already established on OST who switch are a different comparison. And no data exist on IAT uptake among people not now in treatment, so the scenario shows what coverage could be worth rather than what it would be worth.

##### ***G.11 Each arm relative to no treatment***

No treatment is never a comparator in a head-to-head result: the decision the model values is which treatment Medicaid should cover for people who start treatment, and all three arms are treatments. Table G13 nevertheless reports each arm's costs, QALYs and incremental cost-effectiveness ratio relative to no treatment, the comparison used for cross-validation (Appendix I.2) and for new entrants in the treatment-expansion scenario (Appendix G.10), so that the model can be compared with analyses that report gains relative to no treatment. In the no-treatment arm everyone starts out of treatment and using (S5) (Appendix B.7); with re-treatment allowed, its members start methadone at 10% a year from 12 months, as people out of treatment in the other arms do. At 12 months, with re-treatment excluded, methadone gains 0.131 QALYs and saves $1,206 relative to no treatment, buprenorphine gains 0.113 and saves $2,860, and IAT gains 0.109 at an added cost of $11,096 ($101,560 per QALY gained); the OST arms save money in the first year because time out of treatment carries the excess medical cost (Appendix F.4). Over a lifetime methadone gains 0.704 QALYs and buprenorphine 0.506 (the values compared with published models in Appendix I.2). Every arm has a positive NMB relative to no treatment at every horizon in both settings except IAT at 12 months, whose cost per QALY gained is just above $100,000 (NMB −170); each treatment would therefore be worth covering if the alternative were no treatment, IAT for horizons beyond 12 months; the head-to-head comparison asks which of them to cover.

**Table G13.** Each arm relative to no treatment: costs, QALYs and incremental results per person ($, Medicaid, $100,000/QALY)

| Arm | Cost ($) | QALYs | Δcost vs no treatment ($) | ΔQALYs vs no treatment | ICER vs no treatment ($/QALY) | ΔNMB vs no treatment ($) |
| --- | ---: | ---: | ---: | ---: | ---: | ---: |
| **12 months, re-treatment excluded** | | | | | | |
| No treatment | $18,508 | 0.5077 | | | | |
| Methadone | $17,302 | 0.6386 | −$1,206 | 0.1309 | Cost saving | +$14,299 |
| Buprenorphine | $15,648 | 0.6202 | −$2,860 | 0.1125 | Cost saving | +$14,111 |
| IAT | $29,605 | 0.6170 | +$11,096 | 0.1093 | $101,560 | −$170 |
| **5 years, re-treatment excluded** | | | | | | |
| No treatment | $83,185 | 2.2819 | | | | |
| Methadone | $79,916 | 2.6497 | −$3,269 | 0.3678 | Cost saving | +$40,049 |
| Buprenorphine | $76,221 | 2.5712 | −$6,964 | 0.2893 | Cost saving | +$35,897 |
| IAT | $85,793 | 2.6474 | +$2,609 | 0.3655 | $7,137 | +$33,941 |
| **20 years, re-treatment excluded** | | | | | | |
| No treatment | $236,830 | 6.4966 | | | | |
| Methadone | $235,123 | 7.1231 | −$1,707 | 0.6265 | Cost saving | +$64,359 |
| Buprenorphine | $229,780 | 6.9527 | −$7,050 | 0.4562 | Cost saving | +$52,667 |
| IAT | $228,470 | 7.3847 | −$8,360 | 0.8881 | Cost saving | +$97,174 |
| **Lifetime, re-treatment excluded** | | | | | | |
| No treatment | $304,303 | 8.3474 | | | | |

| Arm | Cost ($) | QALYs | Δcost vs no treatment ($) | ΔQALYs vs no treatment | ICER vs no treatment ($/QALY) | ΔNMB vs no treatment ($) |
|---|---|---|---|---|---|---|
| Methadone | $304,481 | 9.0514 | +$178 | 0.7040 | $253 | +$70,225 |
| Buprenorphine | $298,427 | 8.8534 | −$5,876 | 0.5060 | Cost saving | +$56,477 |
| IAT | $294,298 | 9.4909 | −$10,005 | 1.1435 | Cost saving | +$124,355 |
| **12 months, re-treatment allowed** | | | | | | |
| No treatment | $18,508 | 0.5077 | | | | |
| Methadone | $17,302 | 0.6386 | −$1,206 | 0.1309 | Cost saving | +$14,299 |
| Buprenorphine | $15,648 | 0.6202 | −$2,860 | 0.1125 | Cost saving | +$14,111 |
| IAT | $29,605 | 0.6170 | +$11,096 | 0.1093 | $101,560 | −$170 |
| **5 years, re-treatment allowed** | | | | | | |
| No treatment | $83,674 | 2.3601 | | | | |
| Methadone | $80,302 | 2.7044 | −$3,372 | 0.3442 | Cost saving | +$37,796 |
| Buprenorphine | $75,870 | 2.6251 | −$7,804 | 0.2650 | Cost saving | +$34,305 |
| IAT | $86,180 | 2.7067 | +$2,506 | 0.3466 | $7,232 | +$32,152 |
| **20 years, re-treatment allowed** | | | | | | |
| No treatment | $237,549 | 7.0545 | | | | |
| Methadone | $235,718 | 7.6032 | −$1,831 | 0.5487 | Cost saving | +$56,698 |
| Buprenorphine | $225,238 | 7.3700 | −$12,311 | 0.3154 | Cost saving | +$43,854 |
| IAT | $229,056 | 7.8443 | −$8,494 | 0.7898 | Cost saving | +$87,474 |
| **Lifetime, re-treatment allowed** | | | | | | |
| No treatment | $307,356 | 9.2467 | | | | |
| Methadone | $307,139 | 9.8619 | −$217 | 0.6152 | Cost saving | +$61,735 |
| Buprenorphine | $293,109 | 9.5326 | −$14,247 | 0.2860 | Cost saving | +$42,842 |
| IAT | $296,835 | 10.2528 | −$10,522 | 1.0061 | Cost saving | +$111,130 |

No treatment is never a head-to-head comparator; it is reported for comparison with published models and for the treatment-expansion scenario. With re-treatment allowed, people in every arm, including no treatment, start OST at 10% a year from 12 months. 12 months undiscounted; longer horizons discounted at 3% a year from model entry. ICER indicates incremental cost-effectiveness ratio; NMB, net monetary benefit; QALY, quality-adjusted life-year.

#### H. Value of Information: A Step-by-Step Guide

This section explains how the value-of-information results were obtained, one step at a time, using the model's own numbers. The decision being valued is whether Medicaid should cover IAT as an alternative to methadone or buprenorphine for people starting treatment for OUD. For that decision, EVPI is the most that removing all uncertainty could be worth per person treated; EVPPI is the most that resolving one group of uncertainties, such as how many people who start IAT are still abstinent at 12 months, could be worth; and EVSI is what a particular study, of a given size and length of follow-up, is expected to be worth before its cost is deducted. Each is the expected gain from making a better coverage choice: information that could not change the choice is worth nothing to this decision, however much it would add to knowledge. Appendix H.1 sets out the idea. Appendix H.2 shows how EVPI and EVPPI were computed from the probabilistic draws, Appendix H.3 converts them into population values, and Appendix H.4 reports the results. Appendix H.5 and H.6 do the same for EVSI, which values a particular study and its length of follow-up. Appendix H.7 turns the results into implications for study design, Appendix H.8 answers questions a reviewer might ask, and Appendix H.9 reports how the results depend on the priors and on sampling the utilities and the retention curves independently.

##### *H.1 The idea*

A payer must choose a treatment now, on current evidence. If the evidence is uncertain, the choice may turn out to be wrong, and a wrong choice forgoes net benefit, the health gained valued at the willingness to pay, minus the costs incurred. Better information would reduce the chance of a wrong choice. The value of information is the expected amount of net benefit that better information would recover. It is measured in the same units as net monetary benefit (NMB), dollars per person treated, and it is an upper limit on what a study is worth to the decision, before the cost of the study is deducted.

Three quantities answer three questions. EVPI asks what it would be worth to remove all uncertainty about every parameter. EVPPI asks what it would be worth to remove the uncertainty about one parameter or a group of parameters, leaving the rest uncertain; it shows which uncertainties matter. EVSI asks what a particular study, with a given number of participants and length of follow-up, would be worth; unlike the other two, it can say how long a study should follow its participants.

##### *H.2 EVPI and EVPPI, computed from the probabilistic draws*

*Step 1: net benefit in every draw.* The probabilistic analysis produced 5,000 draws. In each, every sampled parameter takes a value from its distribution and the workbook is recalculated. For each draw and each arm we compute net benefit, NB = $100,000 × QALYs − cost.

*Step 2: the decision with current information.* With current information the payer does not know which draw is true, so it chooses the arm with the highest average NB across all draws. At 20 years the averages are about $493,858 for IAT, $466,348 for methadone and $454,491 for buprenorphine, so the payer chooses IAT, and expects about $493,858 per person.

*Step 3: the decision with perfect information.* If the payer knew the true parameter values, it would choose the best arm for those values. In each draw we therefore take the highest NB of the three arms, and average these maxima across draws. At 20 years this average is about $499,104.

*Step 4: EVPI. EVPI is the difference: $499,104 − $493,858 = $5,245 per person at 20 years.* It can be read as the average loss from choosing IAT in the draws in which another arm is better, weighted by how often that happens. EVPI is never negative, and it is zero only if one arm is best in every draw.

A small example makes the arithmetic concrete (Table H1). Suppose there are four equally likely draws and two arms. Arm A has the higher average net benefit, so it is chosen with current information. In draw 2 arm B is better by 2 units. With perfect information the payer would switch to B in that draw only, and the expected gain is one-quarter of 2, or 0.5 units. That is the EVPI. It depends on both the probability of a wrong choice (one in four) and the size of the loss when the choice is wrong (2 units).

**Table H1.** Illustrative calculation of EVPI with four equally likely draws and two arms (net benefit, arbitrary units)

| | Draw 1 | Draw 2 | Draw 3 | Draw 4 | Average |
|---|---:|---:|---:|---:|---:|
| Arm A | 10 | 12 | 8 | 14 | 11.0 |
| Arm B | 9 | 14 | 6 | 12 | 10.25 |
| Best arm in this draw | A | B | A | A | |
| Net benefit of the best arm | 10 | 14 | 8 | 14 | 11.5 |
| Loss from choosing A | 0 | 2 | 0 | 0 | 0.5 (= EVPI) |

The same logic explains why EVPI can be small even when the probability of a wrong choice is high. At 12 months IAT has the highest NB in 0.0% of draws, but most of the uncertainty concerns the choice between methadone and buprenorphine, which have nearly equal NB; their losses when wrong are small. EVPI at 12 months is $636, of which $636 would remain if IAT were not an option. At 5 years methadone is chosen and IAT is best in 24.7% of draws; at 20 years IAT is best in 74.9% of draws, but when it is not, the loss can be large, so EVPI is $5,245.

*Step 5: EVPPI, the idea.* EVPPI asks the same question about a subset of parameters, here the 12-month level of the relapse curve after IAT (the share of everyone who starts IAT still abstinent at 12 months), durability after 12 months (the share of those still abstinent at 3 years, which sets the shape of the curve after 12 months), and the two together. If the payer learned the level exactly but nothing else, it would choose, for that level, the arm with the highest NB averaged over the remaining uncertainty. EVPPI is the average of the resulting NB over the possible levels, minus the NB with current information. Formally, $EVPPI = E_φ[max_d E(NB_d | φ)] − max_d E(NB_d)$, where $φ$ is the parameter of interest and $d$ the arm.

*Step 6: the difficulty.* The inner quantity, the average NB of each arm for a given value of $φ$ with everything else still uncertain, is not available directly. Computing it by brute force would require, for each of many values of $φ$, a further set of probabilistic recalculations of the whole workbook, millions of recalculations in all. We instead estimated it from the 5,000 draws already available, in two ways.

*Step 7: one parameter, by sorting and binning.*[85] We sorted the 5,000 draws by the value of $\varphi$ and divided them into 50 bins of 100 draws each. Within a bin $\varphi$ is nearly constant, while every other parameter still varies as it does in the full sample, because all parameters were sampled independently. The average NB of each arm within a bin therefore approximates its expected NB at that value of $\varphi$. In each bin we chose the arm with the highest bin average; the average of these maxima across bins, minus the NB with current information, is the EVPPI. Figure H1 shows the calculation at 20 years for the comparison of IAT with methadone. In 8 of the 50 bins, all with abstinence among all who start below about 22%, the bin average favors methadone, so knowing the level would change the decision there. The gain from switching in those bins, averaged over all 50 bins, is the EVPPI of the level, $1,648 per person.

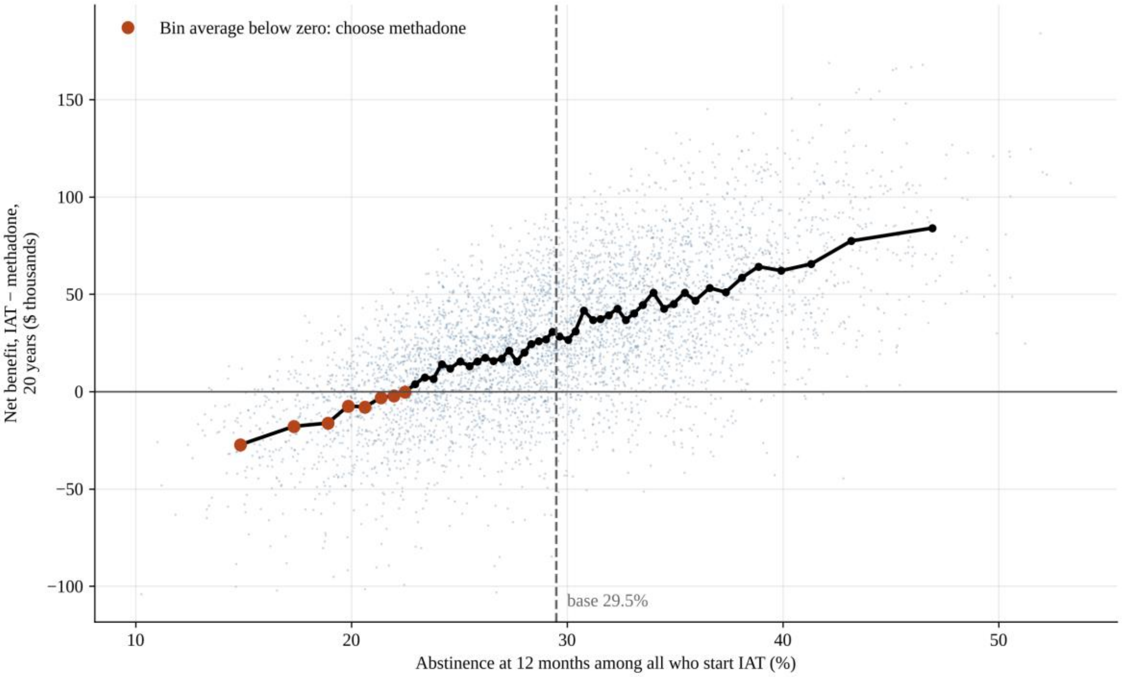


**Figure H1.** Sorting and binning at 20 years. Each point is one of the 5,000 probabilistic draws: the share of everyone who starts IAT still abstinent at 12 months drawn in it (horizontal axis) and the difference in net benefit between IAT and methadone (vertical axis). The line joins the averages within 50 bins of 100 draws each. Where a bin average falls below zero, knowing the level would lead the payer to choose methadone instead of IAT. The dashed vertical line marks the base value (29.5%).

The number of bins involves a trade-off. Too few bins blur the effect of $\varphi$ and bias the estimate downward; too many leave too few draws per bin, so random variation in the bin averages creates spurious switches and biases it upward. The estimates are stable across bin counts: at 20 years $1,648, $1,648 and $1,692 with 25, 50 and 100 bins, and at 5 years $1,741, $1,762 and $1,766.

*Step 8: a check on bias.* To measure how much the method overstates EVPPI by chance, we applied it to a random variable with no effect on the model, using 20 different random seeds. A perfect estimator would return zero. The largest value returned was $27 at 12 months, $0 at 5 years and $0 at 20 years. We therefore treat $27 as the noise floor at every horizon: EVPPI estimates of this size cannot be distinguished from zero, and at 12 months every EVPPI estimate ($3 to $14) is at or below this floor and is read as zero.

*Step 9: two parameters together, by regression.*[86] Binning in two dimensions would leave too few draws in each cell. Instead, for each arm, we regressed NB on a polynomial in the two parameters (every term up to the fourth order: 15 terms in all). The fitted value from the regression approximates the arm's expected NB given the level and durability, with the other parameters averaged out. Steps 4 and 7 then apply as before: in each draw choose the arm with the highest fitted value, average, and subtract the NB with current information. The result is stable across polynomial orders 3 to 6 ($2,669, $2,645, $2,655 and $2,664 at 20 years), and we used the fourth order; a second-order polynomial gives $2,678.

*Step 10: reading EVPPI. EVPPI values are not additive.* At 20 years durability alone has an EVPPI of $615, because within its sampled distribution durability seldom changes the decision on its own. Yet knowing durability as well as the level is worth $997 more than knowing the level alone ($2,645 against $1,648), because durability determines how far the advantage of a given 12-month level persists into later years. A small EVPPI for one parameter in isolation does not show that the parameter is unimportant, and the plausible range of durability has not been established (Appendix D.4); the prior-sensitivity runs in Appendix H.9 show how the EVPPI of durability depends on the width of its prior.

##### ***H.3 Population values***

EVPI and EVPPI are per person. Multiplying by the number of people the decision affects gives a population value, an upper limit on what research on those parameters could be worth. For 10,000 people treated, perfect information on the 12-month level alone is worth $17.6 million for the 5-year decision and $16.5 million for the 20-year decision. These figures assume that all 10,000 people benefit from the information and deduct nothing for the cost of obtaining it or for the time it takes, so they are upper bounds.

##### *H.4 EVPI and EVPPI results*

**Table H2.** Per-person EVPI and EVPPI by horizon and willingness to pay (5,000 draws, re-treatment excluded)

| **Willingness to pay** | **EVPI** | **EVPPI: 12-month level** | EVPPI: durability after 12 months | EVPPI: level and durability | **Bias check (largest value)** |
|---|---:|---:|---:|---:|---:|
| **12 months** | | | | | |
| $50,000/QALY | $144 | $0 | $0 | $0 | $0 |
| $100,000/QALY | $636 | $14 | $13 | $3 | $27 |
| $150,000/QALY | $615 | $0 | $0 | $0 | $0 |
| **5 years** | | | | | |
| $50,000/QALY | $2,491 | $699 (28%) | $26 | $749 (30%) | $66 |
| $100,000/QALY | $3,959 | $1,762 (45%) | $13 | $1,970 (50%) | $0 |
| $150,000/QALY | $5,479 | $2,884 (53%) | $68 | $3,194 (58%) | $0 |
| **20 years** | | | | | |
| $50,000/QALY | $3,004 | $869 (29%) | $314 | $1,476 (49%) | $0 |
| $100,000/QALY | $5,245 | $1,648 (31%) | $615 | $2,645 (50%) | $0 |
| $150,000/QALY | $7,668 | $2,452 (32%) | $918 | $3,820 (50%) | $0 |

Shares are of EVPI at the same willingness to pay and are shown only for estimates above the noise floor (the value in the last column of the same row). Bias check: the single-parameter method applied to a random variable with no effect on the model (largest of 20 seeds). EVPI indicates expected value of perfect information; EVPPI, expected value of partial perfect information; QALY, quality-adjusted life-year.

At 12 months EVPI is small ($636) and concerns mainly the choice between the two OST medications. Methadone retention is the largest single contributor ($409; with the retention shape, $408); the 12-month level of the relapse curve after IAT ($14), durability ($13) and the two together ($3) are all at or below the noise floor and are read as zero: a 12-month study of IAT cannot change the 12-month decision. At 5 and 20 years the 12-month level accounts for 45% and 31% of EVPI, and the level and durability together for 50% and 50%. Methadone retention contributes $1,220 at 5 years and $595 at 20 years (with the retention shape, $1,230 and $1,142), and the excess medical cost out of treatment and the HIV and hepatitis C inputs contribute nothing at any horizon.

##### *H.5 EVSI: method*

Perfect information has no duration, so EVPI and EVPPI cannot say how long a study should follow its participants; with a relapse curve defined by its 12-month level and its durability, perfect knowledge of survival at any two times after entry fixes the whole curve after 12 months. We therefore estimated the EVSI of a specific study design by the regression method of Strong et al,[87] applied to the same 5,000 draws, in five steps. The study valued is an observational cohort of 200 people enrolled to IAT, all of whom are followed from treatment, with 10% a year lost to follow-up; it records whether each person completes the acute episode and, among completers, the time to first relapse. It informs the durability parameters only (completion, the 12-month level and durability after 12 months); it has no comparison arm and says nothing about OST retention or the other inputs.

*Step 1: simulate the study in every draw. Each draw specifies a "true" world: an acute completion rate, abstinence at 12 months among all who start, durability after 12 months and, from these, a relapse curve for completers. For each draw we simulated the IAT arm of a study enrolling n people (200 in the main analysis; 100 and 400 in sensitivity analyses). Completion is observed at baseline, and completers are followed for relapse for T = 1 to 5 years, with 10% a year lost to follow-up (25% in a sensitivity analysis). Relapse times are drawn from that draw's two-piece Weibull curve.*

*Step 2: summarize what the study would report. Each simulated data set is reduced to three summary statistics: the observed completion rate, the estimated share of completers still abstinent at 12 months, and an estimate of the shape of the relapse curve after 12 months (equivalently, of durability).*

*Step 3: two readings of the follow-up data. In the main reading (reading B, "curve after 12 months learned from follow-up"), the first year of follow-up informs only the 12-month level, and the shape after 12 months is estimated only from relapses observed after month 12. In the alternative (reading A, "Weibull trusted"), one Weibull curve is fitted to all follow-up, so the timing of relapses within the first year also informs the shape after 12 months. We regard reading B as the safer one, because a relapse risk that falls over time in a cohort may reflect early relapse of the people at highest risk rather than a process that continues (Appendix D.4), and because the model itself treats the first-year shape and durability as separate quantities.*

*Step 4: link study results to net benefit.* For each arm, we regressed the NB of the 5,000 draws on the simulated summary statistics (polynomials of the third and fourth order, averaged). The fitted value approximates the expected NB of that arm given what the study would report.

*Step 5: EVSI.* As in Steps 4 and 7 of Appendix H.2, in each draw we chose the arm with the highest fitted value, averaged across draws and subtracted the NB with current information. The result is the expected value of the study per future patient. We obtained Monte Carlo standard errors by bootstrapping over the draws.

The simulation assumes that relapse dates are observed exactly and that loss to follow-up is unrelated to relapse. Visit-based ascertainment, biological verification at fixed intervals and dropout related to relapse would lower the values somewhat. EVSI is reported per future patient and scales with the number of patients the decision affects; it does not deduct the cost of the study or the cost of waiting for its results.

##### ***H.6 EVSI: results***

**Table H3.** EVSI per future patient at $100,000/QALY by length of follow-up, for a study enrolling 200 people to IAT (10% lost to follow-up a year); in parentheses, the value added by the last year

| Follow-up | 20-year decision, reading B (main) | 20-year decision, reading A | 5-year decision, reading B | 5-year decision, reading A |
|---|---:|---:|---:|---:|
| 1 year of follow-up | $1,139 | $1,183 | $1,457 | $1,490 |
| 2 years of follow-up | $1,597 (+$458) | $1,379 (+$195) | $1,539 (+$82) | $1,560 (+$70) |
| 3 years of follow-up | $1,697 (+$100) | $1,502 (+$124) | $1,574 (+$35) | $1,592 (+$32) |
| 4 years of follow-up | $1,766 (+$70) | $1,582 (+$80) | $1,577 (+$3) | $1,600 (+$8) |
| 5 years of follow-up | $1,809 (+$43) | $1,649 (+$66) | $1,577 (+$0) | $1,601 (+$1) |
| Perfect information: level and completion | $1,566 | | $1,790 | |
| Perfect information: level, durability and completion | $2,687 | | $1,964 | |
| EVPI (all parameters) | $5,245 | | $3,959 | |

Monte Carlo standard error (bootstrap): about $118 to $135 on the 20-year levels and about $80 to $81 on the 5-year levels, and about $61 on the second-year increment of the 20-year decision, reading B. Each value is the mean of third- and fourth-order regressions. Increments are differences of the unrounded levels. Perfect-information values are for the parameters a study could inform (completion, the level and durability). EVSI indicates expected value of sample information; EVPI, expected value of perfect information.

For a 200-person study and a 20-year decision, 12 months of follow-up is worth $1,139 per future patient in the main reading and $1,183 in the alternative. In the main reading the second year adds $458 (standard error about $61), the third $100, and the fourth and fifth together $112. Following participants to 24 months therefore captures 68% of what years 2 to 5 can add. Five years of follow-up yield $1,809 per patient, 67% of the value of perfect information on the level, durability and completion together ($2,687). In the alternative reading, years 2 to 5 together add about $465. For a 5-year decision, follow-up beyond 12 months adds little in either reading (years 2 to 5 together: $120 and $111), because that decision depends mostly on the 12-month level. Each additional year of follow-up beyond 12 months adds less value than the one before, so the case for a second year is strong and the case for a fifth is weak.

The value of the second year (20-year decision, main reading) is $263 with 100 people enrolled and $633 with 400, and $361 with 25% a year lost to follow-up. For 10,000 future patients the second year is worth about $4.6 million, the third about $1.0 million and the fourth and fifth together about $1.1 million; like the population values in Appendix H.3, these are upper bounds. None of these figures deducts the cost of the study, and none accounts for timing: if adoption waits for the final analysis, patients treated in the meantime lose the value of an earlier decision; if the decision is taken at 12 months and revisited later, the added years inform only patients treated after the revision, and only if the decision can be reversed. For scale, each year of follow-up of a 200-person cohort with annual biologically verified visits costs on the order of a few hundred thousand dollars, well below the population values of the second and third years but of the same order as the fourth and fifth.

The pattern of diminishing returns follows partly from the model's assumption that a single durability parameter governs relapse after 12 months, with the same curve shape for IAT completers and for patients who taper off OST. Once durability is estimated well, further years add little. If late relapse followed a different pattern, for example a second wave of relapse years after treatment, longer follow-up would be worth more than these estimates suggest. Because the tail shape is shared with the OST arms, the EVPPI of durability also counts information about relapse after tapering that an IAT cohort alone would not supply, so the study values here are slightly generous to an IAT-only study.

##### ***H.7 Implications for study design***

The 12-month level of the relapse curve after IAT accounts for 45% of EVPI at 5 years and 31% at 20 years, and with durability, 50% and 50%; at 12 months it accounts for none. The thresholds show how a study's result would be used. At the base durability, methadone remains preferred at 5 years if fewer than 33.4% of all who start IAT are continuously abstinent at 12 months, and at 20 years if fewer than 20.7% are (Table G3). Above these values IAT is preferred provided relapse slows after the first year as the model assumes: at the base level, at least 60% of patients abstinent at 12 months must still be abstinent at 3 years for the 20-year result to hold (91% for the 5-year result). A 12-month result can place the level relative to the thresholds, but only follow-up beyond 12 months can show whether relapse slows. The informative study therefore measures time to first relapse among all patients who start treatment, with biological verification of abstinence, and records a preference-based quality-of-life measure in every arm at every visit, so that utilities come from one instrument. A study can report at 12 months and continue follow-up, so a first decision need not wait. A second year of follow-up is worth most of what follow-up to 5 years can add: for a 20-year decision, a 200-person study with 10% a year lost to follow-up is worth $1,139 per future patient with 12 months of follow-up, $1,597 with 24 months and $1,809 with 5 years (Table H3). These EVSI values concern the durability parameters only; a randomized comparison of IAT with OST, which the field needs for other reasons, would inform more than these values count. A 12-month point prevalence endpoint is a weaker substitute, because it does not distinguish sustained abstinence from relapse followed by recovery; both observational series that report 12-month outcomes after ibogaine use it (Appendix D.5). The Texas ibogaine trials, research funded under the federal executive order and the trial funded by the National Institute on Drug Abuse (manuscript, Introduction) could supply these measurements if their protocols include them.

##### ***H.8 Questions a reviewer may ask***

*Why not run a nested (two-level) simulation, the textbook method?* For each of many values of the parameter of interest, a nested simulation recalculates the whole model over a fresh set of draws of everything else. For a workbook that takes seconds to recalculate this would require millions of recalculations. The sorting-and-binning and regression estimators use the 5,000 draws already computed and are standard methods with published accuracy.[85-87]

*Does sorting and binning assume the parameters are independent? Yes. The bin averages approximate conditional expectations only if the other parameters vary within a bin as they do overall. All parameters in this analysis were sampled independently, including the four utilities, the three acute-window disutilities and the two retention anchors, so the condition holds; the consequences of independent sampling for the share of draws in which the utilities are out of order, and for the retention curves, are reported in Appendix H.9. Induction completion is linked to retention, abstinence among completers to abstinence among all who start, and the tail shape of the relapse curve to durability and the level, by formulas rather than by correlated sampling; none of these derived quantities is one of the parameters examined.*

*How large is the estimation error? We report two checks. The bias check (Appendix H.2, Step 8) bounds the upward bias of the single-parameter method at $27 (the largest value over 20 seeds at any horizon and willingness to pay); estimates at or below this floor are read as zero. The stability checks show that the level estimates change by at most about $44 across bin counts and the joint estimates by at most about $24 across polynomial orders 3 to 6. Both are small relative to the values that drive the conclusions.*

*Why is the 12-month EVPI so much smaller than the long-horizon EVPI? At 12 months IAT is rarely the best arm, and the remaining uncertainty is between two OST medications whose net benefit is nearly equal, so a wrong choice costs little. At 5 years methadone is chosen and IAT is best in about a quarter of draws; at 20 years IAT is usually best, but when abstinence after IAT does not last, choosing it forgoes a great deal.*

*Are the population values the value of a trial?* No. They are upper limits: they assume perfect information, that every future patient benefits from it, that it arrives immediately, and they deduct nothing for the cost of research. EVSI comes closer to the value of a real study but still omits study cost and the delay before results.

##### *H.9 Sensitivity of the probabilistic and value-of-information results to the priors, and sampling diagnostics*

Two questions about the probabilistic analysis were raised on review: whether its results depend on where the priors of the two driving parameters are centered and how wide they are, and what sampling the utilities and the two retention curves independently implies. Six further runs of 2,500 draws each answer the first. Four re-center or re-width the prior of the 12-month level (centered on 36.5%; centered on 31.5%; and the base prior at half and at twice its standard deviation) and two re-width the durability prior (half and twice its range about 0.75), with every other draw unchanged (Table H4). Re-centering the level on 36.5% raises the probability that IAT has the highest NMB from 25% to 55% at 5 years and from 75% to 87% at 20 years, raises EVPI at 5 years ($3,959 to $5,554), where the decision becomes close, and lowers it at 20 years ($5,245 to $2,551), where it becomes clearer; centering on 31.5% gives intermediate values. The value of information therefore depends on where the prior sits relative to the decision boundary, not only on how wide it is. Halving the standard deviation of the level prior lowers the EVPPI of the level from $1,762 to $398 at 5 years and from $1,648 to $6 at 20 years, where durability (EVPPI $632) then carries more of the remaining value; doubling it raises the level's EVPPI to $6,301 and $8,351. Halving the durability range lowers the EVPPI of durability to $0 and $0, and doubling it raises it to $120 and $4,662, while the level's EVPPI at 20 years is $1,535 and $2,181 (base $1,648). In every run except the one with the halved level prior, the two parameters together are worth more than any other sampled parameter; with the level prior halved, methadone retention (with the retention shape) is worth more ($1,226 at 5 years and $1,216 at 20 years, against $567 and $1,031 for the pair). The conclusions of Appendix H.4 hold in kind: of the two, the 12-month level matters more at 5 years in every run, and at 20 years in every run except the two in which its own prior is halved or the durability prior is doubled (in the latter, durability's EVPPI, $4,662, exceeds the level's, $2,181); durability matters more the longer the horizon and the wider its prior. The size of each value, and so the population values in Appendix H.3, depends on the priors in degree.

On the second question: the four state utilities are sampled independently from their Beta distributions, so the ordering $U(S2) > U(S3) > U(S4) > U(S5)$ is not imposed. In the 5,000 base draws the S2 utility falls below the S3 utility in 1.7% of draws, S3 below S4 in 0.3% and S4 below S5 in 0.5%; at least one inversion occurs in 2.5%. These draws are kept, because the ranges in Table C1 are sampling bounds rather than statements that the ordering is certain, and because removing them would narrow the uncertainty around the arm that the inversion disfavors; their effect is bounded by the utility scenarios in Table G2. The two retention anchors (the methadone and buprenorphine 12-month values) are also sampled independently, with the shared retention shape, so the two curves can cross: methadone retention is below buprenorphine retention in 18.6% of draws. The 3-year conditional retention implied for methadone ranges from 0.36 to 0.71 (2.5th to 97.5th percentile; median 0.54) against the Elnagdi value of 0.534, which is why check 29 fails by design in a share of draws (Appendix G.1).

Table H4. Prior-sensitivity runs: probabilistic and value-of-information results at $100,000/QALY (2,500 draws each, re-treatment excluded; the base row is the main 5,000-draw run)

| Run (horizon) | P(IAT highest NMB) | Mean ΔNMB vs methadone | EVPI | EVPPI: level / durability / both |
| --- | ---: | ---: | ---: | ---: |
| Base priors (level Beta 29.5%, sd 0.0675; durability PERT 0.50-0.92) (12 months) | 0.0% | −$14,974 | $636 | $14 / $13 / $3 |
| Base priors (level Beta 29.5%, sd 0.0675; durability PERT 0.50-0.92) (5 years) | 24.7% | −$7,106 | $3,959 | $1,762 / $13 / $1,970 |
| Base priors (level Beta 29.5%, sd 0.0675; durability PERT 0.50-0.92) (20 years) | 74.9% | +$27,511 | $5,245 | $1,648 / $615 / $2,645 |
| Level centered on 36.5% (same sd) (12 months) | 0.2% | −$11,997 | $630 | $24 / $44 / $6 |
| Level centered on 36.5% (same sd) (5 years) | 54.8% | +$4,441 | $5,554 | $3,951 / $520 / $4,168 |
| Level centered on 36.5% (same sd) (20 years) | 87.4% | +$52,386 | $2,551 | $708 / $0 / $1,108 |
| Level centered on 31.5% (same sd) (12 months) | 0.0% | −$14,063 | $628 | $24 / $44 / $6 |
| Level centered on 31.5% (same sd) (5 years) | 34.0% | −$3,595 | $5,086 | $2,967 / $358 / $3,207 |
| Level centered on 31.5% (same sd) (20 years) | 81.0% | +$35,253 | $3,791 | $906 / $241 / $1,667 |
| Level prior at half its sd (12 months) | 0.0% | −$14,916 | $628 | $24 / $44 / $6 |
| Level prior at half its sd (5 years) | 17.7% | −$6,953 | $2,772 | $398 / $29 / $567 |
| Level prior at half its sd (20 years) | 80.6% | +$28,028 | $3,547 | $6 / $632 / $1,031 |
| Level prior at twice its sd (12 months) | 0.7% | −$15,015 | $640 | $24 / $44 / $15 |
| Level prior at twice its sd (5 years) | 34.1% | −$6,662 | $7,949 | $6,301 / $37 / $6,421 |
| Level prior at twice its sd (20 years) | 63.1% | +$26,923 | $11,640 | $8,351 / $1,033 / $9,289 |
| Durability prior at half its range (12 months) | 0.0% | −$14,916 | $628 | $24 / $44 / $6 |
| Durability prior at half its range (5 years) | 26.2% | −$6,553 | $4,095 | $2,031 / $0 / $2,135 |
| Durability prior at half its range (20 years) | 79.3% | +$29,069 | $4,029 | $1,535 / $0 / $1,655 |
| Durability prior at twice its range (12 months) | 0.0% | −$14,916 | $628 | $24 / $44 / $7 |
| Durability prior at twice its range (5 years) | 24.6% | −$8,002 | $4,017 | $1,598 / $120 / $2,101 |
| Durability prior at twice its range (20 years) | 65.4% | +$22,788 | $8,883 | $2,181 / $4,662 / $6,311 |

Each sensitivity run replaces the draws of one parameter and keeps every other draw of the first 2,500 main draws, so half-sample noise of a few hundred dollars in EVPI is expected between runs. NMB indicates net monetary benefit; EVPI, expected value of perfect information; EVPPI, expected value of partial perfect information.

### I. Validation

#### *I.1 Internal verification*

Sixty-six verification checks run on every recalculation of the workbook. They cover state occupancy summing to one; nonnegativity; deaths never decreasing in any arm; every base value lying within its range; probability and utility bounds; the primary outcome read at cycle 19 at every horizon setting; the calibration of the Weibull curves; the taper pathway in both OST arms; cost structure; identities that decompose costs and QALYs into each standing cost, each infection cost and each excess-death term; the fixed 5-year and 20-year blocks equaling the horizon-driven results for cost, QALYs and opioid-free person-years in all three arms; and a death-accounting identity requiring terminal deaths to equal initial deaths plus every death term.

Three checks compare the model with external data: check 29 tests the implied probability that a methadone patient retained at 12 months is still retained at 3 years against a band around the Elnagdi value (0.534; band 0.45 to 0.65); check 62 requires every reported Elnagdi point to be reproduced within 0.05; and check 43 bounds fatal overdose mortality by all-cause out-of-treatment mortality.[9,20] Check 11 tests the cost of the IAT episode, excluding the drug, against a band (Appendix G.1). Five checks guard the exact arrival-cohort calculations (Appendix B.3), and checks 64 and 65 guard the settings of the re-treatment switches. Check 66 verifies the HIV and hepatitis C cost streams on every trace row. The check on the continuous horizon curve tests its discounting directly.

All 66 checks pass at 12 months, 5 years, 20 years and over a lifetime, with re-treatment excluded and allowed, with re-entry from the first month, in the no-treatment runs, in the bound in which abstinence after IAT ends at 12 months, and at the $1,000 and $18,000 price scenarios (at a price of $0 check 6, which requires every base value to lie within its range, fails by design). State occupancy sums to one to machine precision, the death-accounting identity closes exactly, and the retention fit reproduces the reported points (largest residual 0.005 for methadone and 0.040 for buprenorphine). Several checks were tested by breaking the workbook on purpose and confirming that the check failed. The behavior of the checks across the probabilistic draws is described in Appendix G.1. Scenarios that move an input outside a calibration band trip the corresponding calibration check, as intended. The per-1,000 outcome sheet, which feeds nothing else in the workbook, has its own self-test of four identities in all arms and horizons (alive plus dead equals the cohort size; opioid-free equals S2 plus S3; alive equals the sum of the living states; and the 12-month opioid-free count matches the primary outcome); it passes with a largest discrepancy of $3.5 \times 10^{-12}$ people.

##### ***I.2 Cross-validation of the OST arms***

We compared the methadone and buprenorphine arms with two published models.[38,88] Because those models report gains relative to no treatment, we added a no-treatment arm, used only for this comparison and for Appendixes G.10 and G.11, in which the cohort remains out of treatment (Appendix B.7), and ran all arms over a lifetime at a 3% discount rate. We list the design differences between our model and the published ones and the direction in which each should move our estimates, and judged agreement against a tolerance of plus or minus 20% for QALYs gained. The no-treatment arm accrues 8.347 QALYs, with 0.932 deaths per person by age 85, of which 0.315 are overdoses.

With re-treatment excluded, methadone gains 0.704 QALYs relative to no treatment, against 1.02[38] and 1.11[88] in the published models, a ratio of 0.63 to 0.69, outside the tolerance. Buprenorphine gains 0.506, against 1.07[38] and 1.21,[88] a ratio of 0.42 to 0.47, also outside it. Our model ranks methadone above buprenorphine in QALYs gained, the reverse of both published models, reflecting the shorter buprenorphine retention observed in the Ontario cohort. The shortfall has an identifiable cause: retention follows a first treatment episode with a strict 14-day gap, and when re-treatment is excluded people who leave OST never return, whereas the published models let people cycle back into treatment. The same feature understates long-run time on OST and therefore favors IAT. We report the shortfall rather than removing it by tuning.

With re-treatment allowed, methadone gains 1.514 QALYs and buprenorphine 1.185: methadone is then above the published range and buprenorphine within the tolerance. This comparison uses a no-treatment arm that cannot re-enter treatment; against a no-treatment arm that can (10% a year from 12 months; Appendix G.11), the gains are 0.615 and 0.286. With the cost set of the published models (no standing medical costs), the ICERs relative to no treatment are $24,017 per QALY for methadone and $12,755 for buprenorphine, of the same order as the published $16,000 to $19,000. With our model's own costs, methadone costs $253 per QALY gained relative to no treatment and buprenorphine is cost saving.

**Table I1.** Cross-validation against published models (no-treatment comparator, lifetime, 3% discount rate)

| Quantity | This model | Published | Ratio | Assessment |
| --- | --- | --- | --- | --- |
| Methadone: QALYs gained relative to no treatment | 0.704 | 1.02;[38] 1.11[88] | 0.63-0.69 | Outside ±20% |
| Buprenorphine: QALYs gained relative to no treatment | 0.506 | 1.07-1.21 | 0.42-0.47 | Outside ±20% |
| Methadone, re-treatment allowed | 1.514 | 1.02-1.11 | 1.36-1.48 | Above the range |
| Buprenorphine, re-treatment allowed | 1.185 | 1.07-1.21 | 0.98-1.11 | Within ±20% |
| Methadone ICER relative to no treatment, published cost set | $24,017/QALY | $16,000-$19,000/QALY | | Same order |
| Buprenorphine ICER relative to no treatment, published cost set | $12,755/QALY | $16,000-$19,000/QALY | | Same order |

| Quantity | This model | Published | Ratio | Assessment |
| --- | --- | --- | --- | --- |
| Ranking of OST arms by QALYs gained | Methadone > buprenorphine | Buprenorphine > methadone (both models) | | Reversed; not tuned |

ICER indicates incremental cost-effectiveness ratio; QALY, quality-adjusted life-year. Unless stated, re-treatment is excluded.

#### J. Modified Societal Perspective

##### *J.1 Inputs*

The modified societal perspective adds three groups of costs to the Medicaid costs. The first is crime out of treatment: Krebs et al report daily crime costs $126 lower during OST than after it (95% CI, $116-$136; 2014 dollars), covering criminal legal costs and victims' tangible losses such as medical expenses and property loss.[61] Adjusted for the Consumer Price Index,[62] this is $177 per day (range, $119-$216), applied to time out of treatment and using (S5). We excluded victims' intangible costs (pain, suffering and reduced quality of life), which some analyses add through a multiplier of 2.3. Thus the societal benefits of treating OUD, which reduce crime, are probably understated.

The second group is productivity. Employment probabilities come from Rhode Island Medicaid payroll data on enrollees with OUD:[63] 0.44 for people abstinent or on OST without illicit use (S2 and S3; 40.3% among buprenorphine patients to 46.6% among all enrollees), 0.35 on OST while using (S4; 34.6% in the methadone group) and 0.32 out of treatment (S5; 31.8% in the no-medication group, consistent with 34.2% in national survey data).[64] Annual earnings are $30,000 (range, $22,000-$41,000), the median in the same data restated with the Consumer Price Index. The productivity loss in each state is its shortfall in employment relative to S2 and S3, times earnings, times person-years. The third group is medical costs not paid by Medicaid, set at $0 because no estimate exists (bounds $330 a year in S4 and $1,100 in S5).

HIV and hepatitis C infection costs are in the Medicaid layer (Appendix F.5), so they do not overlap with the Medicaid cost out of treatment. The societal person-years use the half-cycle rule (Appendix B.2). The societal inputs are not sampled in the probabilistic analysis; they are stress-tested instead (Appendix J.3).

##### *J.2 Results*

**Table J1.** Modified societal perspective by arm (per person, re-treatment excluded, $100,000/QALY)

| Arm | Medicaid cost | Crime | Productivity loss | Societal cost | QALYs | Societal NMB |
| --- | ---: | ---: | ---: | ---: | ---: | ---: |
| **12 months** | | | | | | |
| IAT | $29,605 | $39,532 | $2,203 | $71,339 | 0.6170 | −$9,642 |
| Methadone | $17,302 | $26,158 | $1,800 | $45,260 | 0.6386 | +$18,604 |
| Buprenorphine | $15,648 | $31,171 | $2,032 | $48,852 | 0.6202 | +$13,170 |

| Arm | Medicaid cost | Crime | Productivity loss | Societal cost | QALYs | Societal NMB |
|---|---:|---:|---:|---:|---:|---:|
| **5 years** | | | | | | |
| IAT | $85,793 | $212,222 | $11,826 | $309,841 | 2.6474 | −$45,103 |
| Methadone | $79,916 | $190,736 | $11,517 | $282,169 | 2.6497 | −$17,200 |
| Buprenorphine | $76,221 | $211,147 | $12,459 | $299,827 | 2.5712 | −$42,706 |
| **20 years** | | | | | | |
| IAT | $228,470 | $670,144 | $37,343 | $935,957 | 7.3847 | −$197,485 |
| Methadone | $235,123 | $693,491 | $39,885 | $968,499 | 7.1231 | −$256,189 |
| Buprenorphine | $229,780 | $727,159 | $41,409 | $998,348 | 6.9527 | −$303,073 |
| **Lifetime** | | | | | | |
| IAT | $294,298 | $884,951 | $49,312 | $1,228,561 | 9.4909 | −$279,473 |
| Methadone | $304,481 | $930,445 | $53,117 | $1,288,043 | 9.0514 | −$382,903 |
| Buprenorphine | $298,427 | $963,570 | $54,593 | $1,316,590 | 8.8534 | −$431,251 |

Productivity loss is the employment shortfall relative to S2 and S3 times earnings. Non-Medicaid medical costs are $0 in the base case. NMB indicates net monetary benefit; QALY, quality-adjusted life-year.

IAT's societal margin over methadone is −28,246 at 12 months, −27,903 at 5 years, +58,704 at 20 years and +103,429 over a lifetime; over buprenorphine it is −22,813, −2,397, +105,588 and +151,778. With re-treatment allowed the margin over methadone is −26,112 at 5 years and +51,084 at 20 years. The societal perspective widens IAT's deficit at 12 months and at 5 years, because IAT's noncompleters and early relapsers spend more of the first years out of treatment, where crime costs and the largest productivity losses accrue; it widens the 20-year margin, because over time IAT keeps more people out of S5. In the societal one-way analysis, 2 parameters can make IAT the preferred arm at 5 years (the 12-month level of the relapse curve after IAT and methadone retention); at 20 years 4 can reverse the result (the 12-month level of the relapse curve after IAT, methadone retention, durability after 12 months and the retention shape), and at 12 months none can.

##### *J.3 Stress test of the societal inputs*

**Table J2.** Stress test of the societal inputs: swing in IAT's societal incremental net monetary benefit relative to methadone ($) over each input's stress range, and whether the input changes the preferred arm

| Input | Range | 12 months | 5 years | 20 years | Lifetime | Changes preferred arm |
|---|---|---:|---:|---:|---:|---|
| Crime cost out of treatment, per day | $80-$300 | 16,623 | 26,705 | 29,019 | 56,546 | No |
| Employment probability, S2 and S3 | 0.35-0.55 | 481 | 21 | 4,927 | 7,047 | No |
| Employment probability, S5 | 0.20-0.40 | 1,242 | 1,995 | 2,168 | 4,225 | No |
| Annual earnings | $20,000-$50,000 | 403 | 309 | 2,543 | 3,805 | No |
| Employment probability, S4 | 0.20-0.45 | 951 | 2,468 | 3,449 | 3,527 | No |
| Non-Medicaid medical cost, S5 | $0-$2,000 | 414 | 665 | 723 | 1,408 | No |
| Non-Medicaid medical cost, S4 | $0-$1,000 | 127 | 329 | 460 | 470 | No |

The stress ranges in Table J2 are wider than the ranges in Table C1, so that an input that could change the decision is not missed. No input changes the preferred arm at any horizon: at 12 months and 5 years methadone keeps the higher societal NMB over every stress range, and at 20 years and over a lifetime IAT does. Over $80 to $300 a day the crime cost moves the 20-year margin from +45,910 to +74,929 and the 5-year margin from −16,128 to −42,833. The Medicaid perspective therefore omits effects that are large in absolute terms; they reinforce the long-horizon result and, at 5 years, widen the deficit.

11. Wagner TP, Lardieri G. Cost-effectiveness of medically monitored ibogaine with protocolized MOUD rescue versus buprenorphine or methadone initiation for opioid use

disorder: a decision-analytic model. Preprint. SSRN; 2026. doi:10.2139/ssrn.7656780. Reproducibility materials: Zenodo; 2026. doi:10.5281/zenodo.23017822

23. Weiss RD, Potter JS, Fiellin DA, et al. Adjunctive counseling during brief and extended buprenorphine-naloxone treatment for prescription opioid dependence: a 2-phase randomized

controlled trial. *Arch Gen Psychiatry*. 2011;68(12):1238-1246. doi:10.1001/archgenpsychiatry.2011.121

40. Neumann PJ, Sanders GD, Russell LB, Siegel JE, Ganiats TG, eds. *Cost-Effectiveness in Health and Medicine*. 2nd ed. Oxford University Press; 2017.

64. Substance Abuse and Mental Health Services Administration. *Key Substance Use and Mental Health Indicators in the United States: Results From the 2024 National Survey on Drug Use*

*and Health*. HHS Publication No. PEP25-07-007, NSDUH Series H-60. Center for Behavioral Health Statistics and Quality; 2025. Accessed October 16, 2026. https://www.samhsa.gov/data/sites/default/files/reports/rpt56287/2024-nsduh-annual-national-report.pdf

76. California Department of Health Care Services. Medi-Cal targeted provider rate increases and investments: CY 2024 fee schedule (evaluation and management services). Accessed

November 19, 2026. https://www.dhcs.ca.gov/Pages/Medi-Cal-Targeted-Provider-Rate-Increases.aspx
